# From a call to a claim: structural and functional resolution of *MECOM*-rearranged myeloid neoplasms

**DOI:** 10.64898/2026.12.08.26368777

**Authors:** Shuoshuo Wang, Jia-Chi Wang

**Author notes:** **Correspondence**, Shuoshuo Wang, Jia-Chi Wang.

## Abstract

Recurrent chromosomal rearrangements define many human cancers, yet recurrence at a genomic locus does not imply recurrence of an identical oncogenic mechanism. Rearrangements of *MECOM* in myeloid neoplasms provide a particularly informative model of this problem. We investigated how diverse chromosome constructions converge on oncogenic regulatory states, and how these states are manifested across malignant populations. Integrating historical cytogenetics, clinical chromosome architecture, genome sequencing, chromatin organization, transcript-specific expression, functional perturbations and single-cell genomics, we identified structural distinctions concealed by conventional diagnostic categories. Canonical and noncanonical rearrangements differed in breakpoint geography and accompanying chromosome 7 abnormalities, with chromosome construction associated with the form of chromosome loss. Analyses of normal hematopoietic chromatin contacts and DNA breakage challenged a simple explanation based on preferential rearrangement formation. Comparative reconstruction of derivative chromosomes implicated the interaction between recruited regulatory elements and native promoter organization in shaping alternative *MECOM* transcript profiles. Across experimentally perturbed leukemia models, heterogeneous genomic backgrounds nevertheless shared a directional transcriptional response. Single-cell analyses further revealed that developmental identity and RNA detection can diverge from mutation-associated evidence of malignancy. Together, these observations motivate a model in which chromosome rearrangement, regulatory compatibility and clonal selection jointly shape the clinically observed disease landscape. This framework connects structural genomics to malignant cell biology and identifies the measurements required to distinguish oncogenic genotype from its transcriptional manifestation, with implications for molecular diagnosis, residual disease assessment and therapeutic stratification.

**Highlights:**

- Distinct chromosome constructions converge at the MECOM locus without equivalent regulatory architecture.
- Chromosome 7 loss forms and breakpoint geography distinguish recurrent rearrangement classes.
- Regulatory response and developmental state link genomic abnormalities to their observable cellular phenotypes.

## Introduction

A rearrangement call identifies a disease-defining genomic abnormality. What biological claim does that observation support? At the *MECOM* locus on chromosome 3q26.2, the question is especially consequential: inversions, translocations, insertions and complex derivatives can converge on dysregulation of EVI1 without necessarily preserving the same regulatory elements, RNA products or clonal context. We investigate the physical and functional distinctions concealed by the shared diagnostic designation.

A rearrangement involving MECOM at 3q26.2 can define a clinically important myeloid neoplasm, but it is not a molecular description of the resulting derivative chromosome. The classic inv(3)(q21.3q26.2) and t(3;3)(q21.3;q26.2) relocate a hematopoietic enhancer from the GATA2 region into the vicinity of MECOM [1,2]. Both have the capacity to produce an EVI1-associated oncogenic state. Yet they differ in the physical arrangement of chromosome material and can coexist with different secondary abnormalities. Alternative translocations, insertions and complex rearrangements make the structural problem more apparent: the clinically useful designation *MECOM* rearrangement encompasses different derivative chromosomes, not interchangeable breakpoint events.

The fifth edition of the World Health Organization classification (WHO-HAEM5) recognizes acute myeloid leukemia (AML) with *MECOM* rearrangement without a fixed minimum blast threshold, in the appropriate clinicopathologic setting. The International Consensus Classification (ICC) requires at least 10% blasts in blood or marrow for AML with inv(3), t(3;3) or other *MECOM* rearrangements. The 2022 European LeukemiaNet (ELN) genetic risk classification places these rearrangements in the adverse-risk group for intensively treated AML [3,4,5]. We use “*MECOM*-rearranged myeloid neoplasms” as an inclusive description of the literature, preserving the diagnoses and ascertainment of the original reports rather than retrospectively reclassifying them. A cytogenetic abnormality at 3q26 alone is not proof of a *MECOM* rearrangement. Rearrangement, enhancer relocation, fusion transcript and protein product describe different observations; we use gene-fusion notation for established fusions and retain original cytogenetic notation when quoting historical reports [6,7].

The diagnostic landscape has expanded from chromosomal banding and break-apart FISH to optical genome mapping (OGM) and whole-genome sequencing. A 97-case clinical series defined complex constructions, including insertions, inversions and exchanges between homologues [8]; a diagnostic OGM series established how cryptic structures can escape conventional recognition [9]; and a 330-patient clinical study with 101 OGM-characterized cases extended the spectrum of genomic breakpoints and fusion detection [10]. These observations complement the mechanistic discovery of GATA2 enhancer relocation [1,2], the demonstration of alternative enhancer donors in atypical 3q26 rearrangements [11], and the experimental resolution of MYC blood-enhancer recruitment through CTCF-associated chromatin contacts [12]. The challenge is not merely to enumerate the rearrangements but to understand how their physical construction generates distinct regulatory possibilities.

We began with three empirical puzzles. First, a chromosomal region can be recurrently implicated without a unique narrow site of formation. Second, recurrent chromosome 7 loss may coexist with *MECOM* rearrangement at the specimen level while its relationship to the rearranged clone differs between patients. Third, a particular structural lesion can generate a regulatory advantage without requiring uniform RNA expression across all descendants. These puzzles involve different quantities: the opportunity to form a rearrangement, the establishment and persistence of its carrier, the regulatory activity available to the derivative, and the observation of its descendants. Conflating them makes recurrence look like mechanism and measurements look like biological states.

We therefore use a chromosome-centered approach. We first reconstruct the historical and contemporary structural landscape, including the independently reported 2026 clinical studies. We then ask what is retained or altered at the recipient MECOM locus and in the RNA products, and whether a separately defined perturbation response transfers across contexts. Finally, we examine the cellular compartments in which the consequences of structural and regulatory heterogeneity become measurable. Published perturbation studies link EVI1 transcriptional regulation to myeloid differentiation [13]; we ask how clone and state measurements interact when a structural genotype is incompletely observed. The mathematical framework of Pachinko [14] is used here to distinguish founder and descendant outcomes rather than to replace the empirical leukemia investigation.

## Materials and methods

### Study design and data sources

We use EVI1 for the internally initiated transcript of the MECOM locus and MDS1–EVI1 for the longer transcript initiated at the distal MDS1 promoter, following the original literature. RNA detection refers to the measured assay signal, not to a DNA genotype or to a particular protein product. Loss of heterozygosity (LOH), fluorescence in situ hybridization (FISH), whole-genome sequencing (WGS), whole-transcriptome sequencing (WTS), quantitative polymerase chain reaction (qPCR), chromatin immunoprecipitation (ChIP), circular chromosome conformation capture (4C), immunohistochemistry (IHC) and unique molecular identifiers (UMIs) are distinguished throughout. The 173-gene RNA interference response set is abbreviated M173.

Secondary analyses of published case series, public sequencing and processed-data deposits, source-derived historical cytogenetic summaries and mathematical models were kept at their native evidence units. No new patient recruitment, sample collection or wet-laboratory intervention was performed for this submission. No unpublished institutional case-level records, patient identifiers or karyograms are included in the distributable figures. The clinical analysis reports aggregate breakpoint, chromosome 7 and serial cytogenetic findings. Historical database extracts lacking their exact original comparator rows are identified as reported historical estimates; the public data release does not imply reconstruction of those rows.

The diagnostic extension abstracted all 129 numbered patients in the 129-case FISH series [15], recording whether at least one reported interphase result had two MECOM loci with separation of the 3′ and 5′ components. Coarse source karyotype categories are descriptive, and one patient may have additional configurations. In the diagnostic OGM study [9], the 12 OGM-identified cases were classified by initial recognition and explicitly reported reflex FISH status. Unreported FISH was not imputed negative. The analyses retain distinct ascertainment and denominators; the manual 129-case abstraction remains subject to independent source reconciliation. The ideal marker-partition enumeration is exact and assumes noiseless joint marker grouping.

The source-stratified estimate and high-sensitivity source inventory were obtained in separate historical analyses. The independent chromosome 3 and chromosome 7 data tables preserve ascertainment rules and candidate capture limitations. The present report uses the original aggregate results. Exact monosomy 7 is distinguished from segmental loss and integrated derivatives. The 96-case contingency table was reproduced at the aggregate level in the earlier aggregate analysis. Clone-level and serial categories follow the original adjudication; absence of a lesion from a report is not proof of its absence in the clone. No genome-wide 44-state AML burden result is reproduced.

The previously published 97-case clinical series [8] was reexamined using the original curated cytogenetic and FISH table and a separately archived analytical representation. All 97 entries matched between the two representations for the recorded architecture and breakpoint category. The four mutually exclusive source annotations were centromeric to the 3′ MECOM region, 3′ region, 5′ region, and mixed 3′/5′ involvement. Strict paracentric inv(3) and reciprocal t(3;3) were analyzed separately; other noncomplex rearrangements include the two pericentric inversions. The three-color probe design places aqua at GOLIM4, green at the 3′ MECOM region and red telomeric to MYNN. These categories describe FISH-inferred regions, not sequence-resolved breakpoints. Two-sided Fisher tests compared the centromeric and exclusive 5′ annotations between the canonical constructions, with Holm correction. We also evaluated whether the chromosome 7 association persisted within shared source breakpoint categories. For all 97 cases, the previously recorded conservative chromosome 7 loss indicator required an explicit whole-chromosome loss or del(7q)/7q-loss annotation; other chromosome 7 abnormalities alone did not qualify. Conditional hypergeometric probabilities were convolved across the shared 3′ and 5′ strata. The earlier adjudicated 96-case loss endpoint remains a separate sensitivity analysis. No individual institutional records are reported.

In a separate historical AML comparison, five original Mitelman exports were grouped by source publication, case number and selected cytogenetic class. The comparison includes inv(3), t(3;3), t(3;12) and t(3;21) source strata; it is not a census of all atypical MECOM rearrangements. We identified explicit whole-chromosome −7 and del(7) tokens in the original karyotype text. A case carrying either token was considered positive for the strict loss endpoint; broader derivative abnormalities were evaluated separately. The original 442-key table was reproduced from all five exports, including its 118 distinct publication identifiers. Fisher’s exact tests compare frequencies and the form of loss among positive records. Publication-clustered, year-adjusted generalized estimating equations and restriction to single-segment karyotypes or exclusion of dominant references assess sensitivity. These are source-key associations, not inferred same-cell copy number or a genome-wide structural-burden comparison.

For the normal hematopoietic chromatin-contact test, we analyzed deposited 40-kb Hi-C contact matrices from GSE231485 [16]. A previously fixed GATA2 distal enhancer interval (GRCh38 chr3:128,603,426–128,604,425) and a MECOM recipient-region interval (chr3:169,381,156–169,381,656) defined the target pair, separated by 1,019 bins. Its contact value was compared with 3,939 eligible chromosome 3 pairs at the same bin separation in each of four progenitor fractions. Unlisted sparse entries were counted as zero recorded contacts. This analysis tests one resolution and one anchor pair, not contact frequency in every normal cell or propensity for chromosome breakage. The analysis of deposited breaks labeling in situ and sequencing (BLISS) data [17] compared the fixed GRCh37/hg19 chromosome 3 interval 168–170 Mb with 99 complete 2-Mb bins in primary CD34-positive marrow cells. The analysis included GSM3687236 (vehicle) and GSM3687237 and GSM3687239 (etoposide). Counts refer to recorded break positions, not independent cells; the two treated profiles were compared with the single vehicle profile included in this analysis.

The 16-group source inventory preserves the original structural and transcript source groups and segregates cell-line models. We transcribed the 330-case study’s published partner table [10] at the category level, summed reported counts and rendered them by chromosome. We do not pool overlapping studies. The recipient-locus map displays exact WGS source positions and native GRCh38 optical-mapping boundaries on separate rows; the reference track uses the GRCh38 MECOM locus interval and independently reported promoter landmarks. The map does not assign exon structure to rearranged alleles. The reported motif and broader ChIP interval are distinct definitions; the illustrative envelope is not a calibrated error model. All model diagrams use explicit source evidence and schematic segment orientation; no reconstructed patient-specific junctions or microscopy are synthesized. The reported classification results are from a fixed rule applied to the available source-linked records; no additional model was fitted.

The structural map records original source coordinates, assembly, technology, event and boundary definition. The six primary MEASURE positions are distinguished from the tandem duplication and other source observations. The broader atlas contains multiple records per study–patient and preserves the paired BMA7 refinement. A displayed coordinate does not establish a shared sequence junction. The prior local-opportunity enrichment and independent nonconfirmation are retained. No new interval is selected and presented as prespecified. The transcript-class series preserves original binary calls and source families; the adverse-flip and leave-one-family-out calculations operate on the recorded categories. RNA classes are not assigned protein identity retrospectively.

Public accessions include GSE286032 (MUTZ-3 shRNA and associated perturbation modalities), GSE284558 (degron RNA-seq), GSE285803 (SLAM-seq), GSE284556 (MUTZ-3 PRO-seq), GSE284553 (candidate ATAC-seq source; not reanalyzed), and GSE116256 (AML and normal marrow single-cell data). Historical sample assignments, including nominal selection-time groups, are retained. The 173-gene response set was defined before the independent comparison from concordant two-hairpin response and excluded MECOM itself; the selection thresholds and fixed gene membership are documented in Supplementary Information and supplementary data. Released and maintained arms are aligned by the direction specified by the response set. Orthogonal degradation contrasts are restricted to common measurable genes for comparison, with the independent implementation and historical fitted effects kept separately. Held-out line prediction is evaluated against a zero-effect and simple empirical baseline. Candidate target sets and multiple-testing procedures retain their source definitions. The later exploratory matched-null and receptor analyses used archived gene-level effects and fixed common-universe restrictions, with control matching documented in their executable code. We do not label all response genes direct targets.

The four AML328 original expression/annotation pairs are read with barcode reconciliation, total UMI and detected-gene checks. Source state and malignant-classification labels are preserved. Detection is positive observed count; rarefaction expectation uses the exact hypergeometric formula. Normal-classified cells from AML328 are distinct from independent donor references. The original nonlinear two-compartment decomposition uses the fixed signed log score and RNA-mixture weights; the separate six-state calculation uses detection fractions. Bounds on latent carrier fractions and targeted genotype confirmation are finite-census identification results under the specified constraints, not statistical intervals. Time-matched state comparisons and receptor pair detection preserve treatment timepoints and assay denominator. The source report of ACTB allelic loss is not converted into cell-level genotype from expression totals; barcode-linked RNA pileup was reconstructed from the diagnostic SRA run.

The AML328 analysis uses SRR8521664 diagnostic read reconstruction and all nine public deposited matrices/annotations, preserving 85 ambiguous barcode cells as unresolved. Biallelic lymphoid observations nominate candidate loci; the malignant-labelled group sets allele orientation. Barcode-linked pileup, quality filtering, alternative-locus sensitivity, population-reference phase, donor-specific normalization, autosome centering and candidate-coverage stratification are implemented in the diagnostic read analysis. The latter does not establish an independent DNA assay. External deposits retain original published clone/state probabilities, gene counts and positive/reference-only evidence. Exact rarefaction samples recorded counts, not upstream capture. MutaSeq stringent ancestral-compatible definitions and positive thresholds are implemented directly in the genotype analysis. Confidence selection is decomposed exactly against baseline FACS CD34 quartiles. Projection of the predefined 173-gene response uses the original signed gene list, uses common gene mapping, separates arms, matches state/day/depth strata, and uses conditional resampling. Healthy-reference comparisons use a fixed common denominator and donor medians as described in the regulatory-programme Results. No prospective clinical experiment was performed.

Protein references and literature-derived sequence reconstructions, experimental PDB analogues, 22 prediction outputs and contact-based score tables are retained as separate evidence types. Model seeds do not constitute biological replication. The geometry analysis uses receptor-aligned projected motif backbones, not a reconstructed linker. Both failed independent Chai attempts and long-context prediction failures are preserved. The GSE85712 event coordinate test uses non-target intron controls to avoid fitting coordinate convention to the event of interest. The architecture held-out analyses use matched training-pair size and a stronger all-other-line comparator. Because line identity spans the architecture-class indicator, a causal architecture coefficient cannot be separated from unrestricted line effects.

We used linear programming and discrete enumeration to derive verification bounds, abundance-matched gene sampling to assess response specificity, and stratified allele and confidence-selection comparisons. Derivations and sensitivity analyses are provided in the Supplementary Information.

### Independent developmental assignment and matched sensitivities

We used 24 processed healthy donor-state pseudobulks from BM1–BM4 (GSE116256) and four broad lineages: primitive (hematopoietic stem cell/progenitor), monocyte, erythroid (early/late erythroid), and lymphoid (B/T/CTL/NK). Features were restricted to uniquely autosome-annotated genes excluding MECOM, the fixed M173 symbols and chromosome 7. Within each reference profile, eligible counts were normalized to 10,000 and log1p transformed. Donor-specific means were combined with equal donor weight. For each lineage, the top 30, 60 or 100 features by difference from the maximum mean of the other lineages were selected; the union was used in Pearson-correlation nearest-centroid classification. Feature selection was repeated within each leave-one-donor-out evaluation. The three fitted full-reference models were then applied unchanged to all 6,405 AML328 cells. Stability denotes identical assignment across feature-set sizes, not a calibrated probability. Primitive reference profiles were available from only two donors; pseudobulk holdout does not validate single-cell classification and four broad lineages force assignments of unrepresented types. We preserved the deposited malignancy label, and joined only diagnostic barcode-resolved RNA alleles. For state-matched pseudobulk residuals, healthy profiles were selected by broad lineage; genes required at least five counts in every relevant reference profile. We excluded the response programme, MECOM, ACTB, GATA2 and CEBPA and ambiguous mappings, normalized against eligible non-chr7 genes with 0.5 pseudocount, and took donor-balanced median reference abundance. Chromosome medians required ≥5 eligible genes; patient subsets required ≥10 cells. The matched M173 comparison retained the original all-mapped cell scores and depth quartiles and used day × broad lineage × depth with stable classifications; both detection statuses were required. The broad-partition verification grid uses actual observed counts and exact integer inequality comparisons at strict 0, 5 and 10 percentage-point thresholds. These sensitivity analyses use the deposited clinical and reference data.

## Results

### Cytogenetic and genomic landscape of *MECOM*-rearranged disease

#### From the historical cytogenetic phenotype to resolved derivatives

Fluorescence in situ hybridization (FISH) and conventional karyotyping interrogate structural abnormalities at different resolutions. The initial structural unit is a reported cytogenetic observation, not a gene-level fusion. Historical cases were classified as recorded; a 3q26-associated karyotype is a candidate rather than molecular confirmation of *MECOM* rearrangement. A historical investigation-level screen of the Mitelman database [18] retained 813 canonical inv(3)(q21q26)/t(3;3)(q21;q26) investigations (574 inversions and 239 translocations), with exact monosomy 7 in 253 and 110, respectively. The original reference-stratified common odds ratio was approximately 3.91 across 150 informative publications. The result estimates association between abnormalities at the investigation level, not prevalence among unique patients. A separate high-sensitivity extraction retained 1,886 candidate investigations: 867 canonical-compatible, 680 atypical and 339 other. Restriction to 1,651 historical myeloid investigations gave 836, 619 and 196, respectively. The broader extraction includes cytogenetically suspected cases; the broader and canonical screens have different ascertainment rules and cannot be merged. The descriptive inventory motivates the expanded structural source ledger rather than defining a molecularly confirmed cohort.

Clinical cytogenetics preserves information that a list of MECOM partner genes loses. The orientation of an inverted segment, both derivatives of a translocation, the insertion site and its cargo, and the identity of the chromosome material gained or lost are distinct entities (Fig. 1). For inv(3), the intervening 3q21–3q26 segment reverses orientation; for a reciprocal t(3;3), the exchanged segments derive from different homologues. The local position of a relocated enhancer depends on the actual junction and retained derivative sequence. The two canonical paths share established enhancer-hijacking biology, not a common full-chromosome construction. The diagnostic optical-mapping series provides examples in which OGM resolves a MECOM-containing insertion into 6q25.3 and a 3q26.2/7q21.2 event accompanied by distal chromosome-7 loss [9]. These latter routes cannot be represented as a simple fusion-gene name or as a universally shared two-lesion history.

**Fig. 1.**
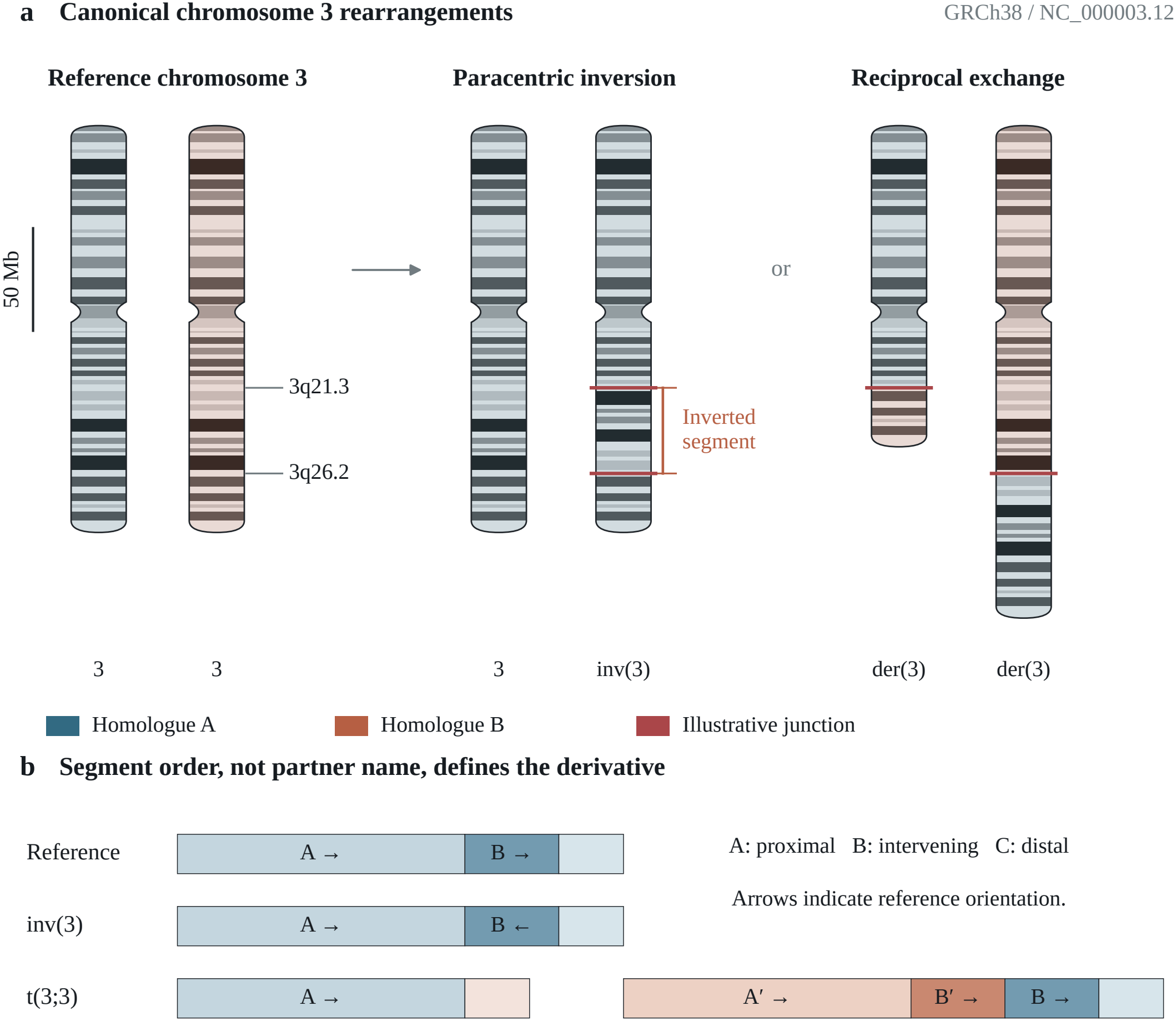
Canonical rearrangements reconstruct the chromosome 3q21–3q26 neighborhood. a, GRCh38 chromosome 3 ideograms and illustrative band-level reconstructions of paracentric inv(3) and reciprocal t(3;3), at a common physical scale. Blue and rust distinguish homologues; red lines mark illustrative junctions at band midpoints, not sequenced patient breakends. b, Segment order and orientation in the reference, inversion and reciprocal derivatives. A, B and C denote segments proximal to, between and distal to the two illustrative junctions; primes denote the second homologue. Arrows indicate reference orientation. The representations are models of chromosomal operations, not patient karyograms.

#### Diverse structural routes converge on the same locus

The locus-scale observations extend these chromosome-level distinctions. Canonical inversion and translocation can relocate the GATA2 enhancer through different physical constructions. Alternative donors and complex joins further expand the set of regulatory configurations.

In the 129-case FISH-positive series [15], our extraction of the source table identified 96 patients (74.4%) with at least one reported simple single-split interphase MECOM pattern, distributed across 12 of 13 coarse karyotype strata. The pattern occurred in 44/49 entries containing a classical q21/q26 inversion, 7/9 t(3;3), 5/6 t(3;8), 9/10 t(3;12), 8/15 t(3;21) and 3/7 insertion or complex-insertion entries. Additional reported signal patterns were not excluded. The diagnostic observation therefore compresses multiple chromosome configurations into a common signal pattern; the series was selected for FISH positivity and is not a sensitivity cohort.

In the OGM study [9], six of 12 identified cases among 252 evaluated specimens were not recognized by the initial conventional workflow. Three of the six were subsequently MECOM-FISH-positive, two were not tested by FISH, and one had unreported FISH status. A particularly informative case involved an approximately 240-kb MECOM-containing insertion into 6q25.3, detected by subsequent three-color FISH as an isolated green signal. Missing an opportunity to order an appropriate assay is not equivalent to analytical failure of that assay. No failure rate for an alternative two-color design follows from these observations.

The shared signal raises a practical question: which additional markers distinguish the alternative chromosome constructions? In an idealized three-marker system, retaining any two markers leaves one of the three single-isolated-marker configurations indistinguishable from the intact grouping. The full three-marker observation resolves all five ideal partitions. This exact measurement argument motivates rational marker selection; it neither validates a commercial probe design nor substitutes genomic adjacency for three-dimensional optical separation. The source-specific signal analysis and the theoretical benchmark are complementary, not a fitted clinical sensitivity model.

We next asked how tightly the physical rearrangements cluster within the MECOM region, and whether their positions are sufficient to define a universal formation mechanism. The whole-genome sequencing (WGS) analysis selected six reported primary MECOM-side translocation positions in MEASURE [19]. On the GRCh38 reference genome these were 168,962,137; 169,151,242; 169,156,194; 169,206,957; 169,265,900; and 169,745,142 on chromosome 3. Their spread is 783,005 base pairs. A distinct tandem-duplication observation at 169,210,776 is retained separately. These source positions demonstrate that the shared regulatory locus can be reached through molecular routes separated by hundreds of thousands of bases. The observed positions establish spatial dispersion, not the absence of focal enrichment.

The independent optical-mapping opportunity comparison did not reproduce the earlier narrow-interval hypothesis. The original interval test and boundary-resolution sensitivity are detailed in the supplement. The primary WGS positions span 783 kb, supporting investigation of multiple regulatory constructions without excluding focal enrichment.

We assembled 66 reported chromosome-3 boundary records from 31 study–patient entries: 22 WGS boundary observations, 38 OGM boundary observations and six targeted long-read representations. Seven MEASURE patients contributed 22 boundaries from 14 source structural-event rows. The study–patient and platform categories can overlap. One patient can contribute several reported boundaries. These numbers are not 66 independent patients or 66 independently formed translocations. A distinct 61-row original source registry covers 28 study–patient combinations; its membership is not silently substituted for the 66-row historical register.

The complete coordinate inventory and cross-platform comparisons are provided in the Supplementary Information. The derivative chromosome, rather than a single breakend coordinate, is the mechanistically relevant object. Retained enhancer cargo, promoter configuration, reciprocal structure and dosage determine the plausible regulatory routes. Structural positions and assay-specific boundaries are detailed in Supplementary Information.

#### Literature inventory and diagnostic evidence

The literature-derived patient registry included 120 mapped source rows, including 12 detailed cases nested within the 97-case clinical series, and 12 Hu 2018 rows for which individual patient-to-structure assignments were not recovered. Of all 132 records, 104 carried the historical confirmed-rearrangement classification, one probable rearrangement, 14 no recorded MECOM event, five copy-number or LOH events, three germline MECOM events, three germline MECOM plus somatic LOH events, and two unresolved statuses (Supplementary Table 1). Cross-publication identity was unassessed in all 132; these are not counts of independent patients. The accompanying 49-entry structural class catalogue, 88 patient-linked event records and 21 molecular variant entries describe different units. Seventy-eight historical t(3;12) reports summarized by Mikkilineni et al. were held apart pending original-source linkage rather than counted again. The 26-entry portable source registry and subsequent 48-entry study registry preserve nested cohorts, different modalities and unlinked case series (Supplementary Tables 1, 2 and 7).

Re-examination of the preserved patient identifiers linked all 33 atypical-cohort records to the later qualitative structure–RNA abstraction. In the historical registry, 25 were classified as confirmed rearrangements, four as copy-number/LOH, three as no event and one unknown; the later abstraction recorded 26 EVI1-only, four dual-positive and three dual-negative RNA phenotypes. HF-15 (historical copy-number/LOH, later reported inversion) and TG-05 (historical no event, later reported deletion) have conflicting structural classifications in the source records. Neither the later structural description nor RNA positivity suffices to resolve these discrepancies; the 33 RNA records remain an author-defined atypical cohort, not 33 independently confirmed derivatives. This is a direct example of why diagnostic ascertainment and molecular phenotype require separate fields.

The AJCP report describes a CDK6-associated 3q26.2/7q21.2 rearrangement involving a derivative chromosome 7, distal chromosome-7 losses and distal chromosome-3 gain [9]. The OGM annotation does not establish a chimeric RNA. This physical integration of chromosome-7 material differs from an independent exact monosomy 7 event. Case 7, by contrast, is a MECOM-containing insertion at 6q25.3; the two are different structural routes even if both trigger MECOM-directed diagnostic investigation.

The full historical Mitelman extraction comprises 1,886 investigations, 1,835 within-reference case aliases, 678 publications, 2,421 native clone texts and 2,032 selected 3q26 event links. Among investigations, 525 had explicit co-location of the selected 3q26 event and exact −7 in the same reported clone description, 55 were compatible with idem inheritance without independently established genotype, two had different clone texts with unresolved relationships, and 1,304 lacked an explicit −7 token in the selected clone text. The latter is not evidence of biological absence. Neither same-text attribution nor a cytoband candidate establishes molecular *MECOM* rearrangement, and FISH was not inferred from ISCN. The historical reports vary in molecular confirmation and completeness of diagnostic evidence. This corpus therefore describes the recoverable universe of cytogenetic observations rather than an exhaustive census of molecularly confirmed disease.

#### The clinical evidence inventory and the 2026 expansion of the structural landscape

The literature is a heterogeneous observation universe, rather than a single sampling frame. Cytogenetic studies enriched for visible rearrangements, FISH-positive series, sequencing-based studies of diagnostic specimens and experimentally selected cell lines reveal different structural and functional properties. Our source inventory maps these complementary contributions without treating their denominators as interchangeable. The receiver-locus inventory includes 398 records across 15 primary clinical source groups and six separately classified cell-line models (Table 1). The larger contemporary OGM series and the 901-case subclonal rearrangement series expand the clinical context without being added as independent patients to these totals. In the 43-event derivative registry, 37 primary-event entries and six cell-line entries were reconstructed; 15 primary entries had isoform-class RNA. Five of the 398 source records had all four publicly recoverable properties needed for the specified mechanistic comparison: breakpoint region, junction orientation or fusion sense, donor identity and isoform call. This is a measure of accessible joint evidence, not the prevalence of a biological feature. The objective is to resolve the structural universe and its measurement limits rather than assert complete ascertainment of independent patients.

Table 1. Sixteen-group source inventory. Counts are source-specific records, not independent events or unique patients across rows. The last row is a reference-model set, not a clinical cohort. Additional 2026 evidence is presented separately below. The clinical cytogenetic series includes 12 complex constructions within 97 cases [8]. A diagnostic optical-mapping study identified 12 MECOM-rearranged cases among 252 high-grade myeloid neoplasms, six not recognized by the initial conventional workflow [9]. A larger contemporary clinicopathologic series compared 101 OGM-characterized cases with 229 conventionally characterized cases [10]; variant configurations represented 63% and 44%, respectively. Its OGM subset contained 69 intragenic and 32 extragenic breakpoint observations, with 76% of the intragenic observations in introns 1 or 2. Only 14 of 74 cases with RNA sequencing had a detected fusion transcript. These results broaden the structural landscape and illustrate the dependence of partner assignment and RNA fusion detection on the measurement pathway. They do not provide quantitative native isoform expression or establish functional enhancer identity. The 901-case subclonal analysis [33] further documents the importance of clonal position. The diagnosis/remission WGS resource [30] expands molecular resolution. The detailed partner-locus inventory is provided in the Supplementary Information.

#### Canonical rearrangements differ in recipient-region geometry

The original clinical cytogenetic table resolves a distinction concealed by the canonical designation. Among 37 paracentric inv(3) cases, 23 (62.2%) were classified as centromeric to the 3′ MECOM region; none of eight t(3;3) cases carried this annotation (two-sided Fisher *P* = 0.00148). Conversely, exclusive 5′ region involvement occurred in four of 37 inversions and five of eight translocations (*P* = 0.00443; Holm-adjusted values 0.00297 and 0.00443). Mixed 3′/5′ configurations were recorded in three of 12 complex cases and one of 85 noncomplex cases (exploratory *P* = 0.00554). All 97 cases contribute to the source-category matrix (Fig. 2b). The two canonical rearrangements share an established enhancer-hijacking mechanism, yet their cytogenetic recipient-region distributions are distinct. This distinction motivates direct reconstruction of the retained chromosome segments and regulatory contacts rather than inference from the diagnostic class alone.

**Fig. 2.**
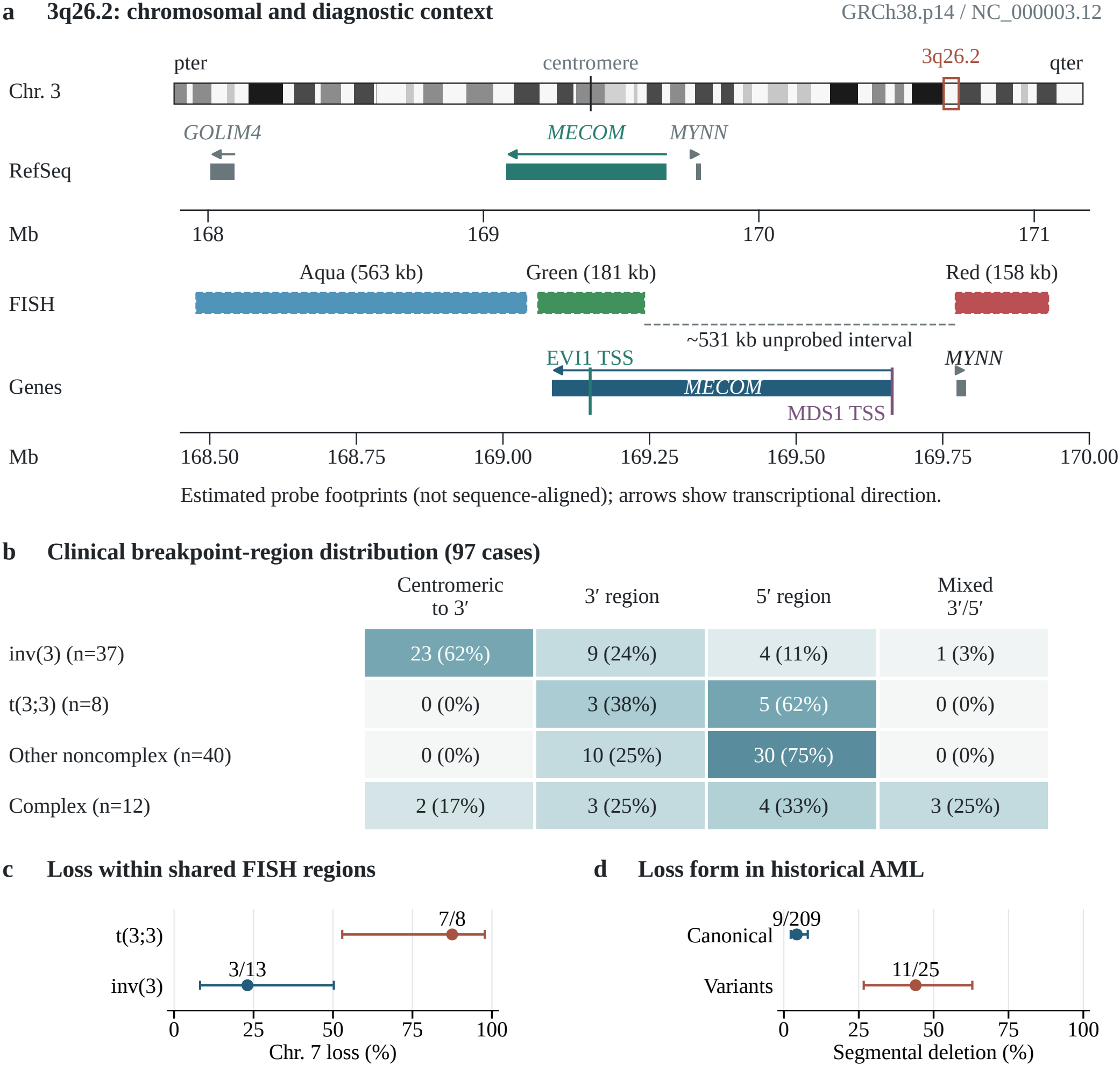
Chromosome construction, breakpoint region and chromosome 7 loss. a, Reference-anchored reconstruction of the three-color FISH probe footprints from the previously estimated GRCh38 positions and the published CytoCell CE-LPH 036 component lengths (aqua 563 kb, green 181 kb, red 158 kb; manufacturer instructions: https://www.ogt.com/products/product-search/cytocell-evi1-mecom-breakapart-fish-probe/). Approximate footprints are not sequence-aligned endpoints; the green-to-red gap is a map estimate. The chromosome 3 band track locates 3q26.2; regional gene intervals and strand orientation are from NCBI RefSeq GRCh38 (NC_000003.12; Gene IDs 27333, 2122 and 55892). The lower track magnifies the probe region and the EVI1 and MDS1 promoter landmarks. b, Counts and within-class percentages for the mutually exclusive FISH-inferred breakpoint regions in 97 clinical cases. Other noncomplex includes pericentric inversions. c, Conservative chromosome 7 loss frequencies among canonical cases in shared 3′ and 5′ FISH categories (exact conditional *P* = 0.0164). d, Segmental deletion among loss-positive historical AML publication–case keys; selected variants are t(3;12) and t(3;21). Points are observed proportions; bars are 95% Wilson intervals. The clinical and historical endpoints and analytical units differ.

The association between translocation architecture and chromosome 7 loss was not confined to the distinct centromeric region. Restricting the analysis to the 21 paracentric inversion or reciprocal-translocation cases in shared 3′ or 5′ categories, the conservative chromosome 7 loss indicator was positive in 7/8 t(3;3) and 3/13 inv(3) cases (Fig. 2c). The exact conditional test, preserving both margins within each of the two FISH strata, gave a two-sided *P* = 0.0164. This exploratory comparison supports a distinction between the chromosome operation and its coarse recipient-region annotation; it does not identify the regulatory mechanism or establish a causal effect independent of genomic background. Optical-mapping observations of different intragenic positions [10] provide a complementary molecular-scale view, rather than a direct match to the probe-defined regions.

#### Native enhancer–recipient proximity does not explain the observed spectrum on its own

A specific contact-driven formation model predicts preferential native contact between the donor and recipient before malignant selection. In four normal human hematopoietic progenitor fractions, the fixed GATA2-enhancer/MECOM-region pair did not show exceptional 40-kb Hi-C contact against all same-distance chromosome 3 pairs [16]. Recorded contacts were zero in the hematopoietic stem/multipotent progenitor, common myeloid progenitor and megakaryocyte–erythroid progenitor fractions; one contact was recorded in the granulocyte–monocyte progenitor fraction (empirical upper-tail probability 1.0 in each zero-contact fraction and 0.369 in granulocyte–monocyte progenitors). Zero in these sparse matrices means no recorded contact, not absence of molecular proximity. The test narrows the hypothesis: a prominent contact between these particular native bins is not necessary to explain canonical rearrangement recurrence. The formation and subsequent survival of a productive derivative remain separate biological questions. Direct break mapping provides a complementary test. In primary CD34-positive BLISS data, the MECOM-containing 2-Mb bin ranked 35th of 99 chromosome 3 bins in the vehicle sample. Etoposide increased the number of recorded positions across chromosome 3 by 19.68- and 21.45-fold, compared with 20.29- and 21.48-fold in the MECOM-containing bin (Supplementary Information, normal hematopoietic DNA-break landscape). At this spatial scale the local response tracked the chromosome-wide response. These data do not support exceptional regional breakage in the tested settings. They shift the mechanistic question toward the compatibility and persistence of the derivative without directly measuring either process.

#### Chromosome 7 co-occurrence is architecture- and clone-specific

Chromosome 7 loss differs not only in frequency but in physical form. In the 442-key Mitelman analysis, exact −7 or del(7) was recorded in 209/356 canonical-class case keys versus 25/86 selected noncanonical t(3;12)/t(3;21) keys (odds ratio 3.47, 95% confidence interval 2.08–5.78; two-sided Fisher P=1.02×10^−6^). Among these loss-positive records, del(7) occurred in 9/209 canonical and 11/25 noncanonical keys (4.3% versus 44.0%; odds ratio for deletion rather than monosomy 0.057, 95% confidence interval 0.020–0.161; P=1.92×10^−7^). The source table contained no keys carrying both explicit tokens. The year-adjusted publication-clustered association with the strict loss endpoint remained evident (odds ratio 3.48, 95% confidence interval 1.65–7.36; P=0.00109). Excluding the three largest contributing references or restricting to single-segment karyotypes gave odds ratios of 2.29 and 3.05, respectively. These results reveal a chromosome-scale distinction that a pooled −7/del(7q) endpoint conceals: the selected MECOM-associated architectures have different reported forms of accompanying chromosome 7 loss at the publication–case-key level. The comparison concerns four selected historical cytogenetic classes, not the full spectrum of molecularly confirmed disease. Because cross-publication patient identities are unresolved, we also quantified worst-case removal of observed records (Supplementary Information); this measures sensitivity to selective duplication rather than estimating its frequency.

| Source group | Records | Main evidence | Limiting link for receiver inference |
|---|---|---|---|
| Patient-derived t(3;8) model [20] | 1 | WGS + qPCR + ChIP | paired locus and isoforms |
| Chimeric reports [21,22,23,24] | 4 | cloning + FISH + RT-PCR | transcript resolved; DNA partial |
| Atypical 3q26 enhancer study [11] | 33 | 3q capture + qPCR + RNA-seq | isoform calls; complete crosswalk re-stricted |
| MYC-enhancer/CTCF study [12] | 10 | 3q sequencing + ChIP + 4C + RNA | case-level isoform linkage partial |
| Canonical enhancer relocation [1] | 41 | 3q capture + karyotype + RNA | 38 mapped; class-level RNA |
| Pediatric WGS/WTS [25] | 6 | WGS + WTS | gene-level RNA; isoform linkage absent |
| Pyjacker [26] | 2 | WGS + RNA-seq | gene-level RNA/ASE |
| Frontiers 2026 [27] | 1 | FISH + RNA fusion | exact DNA unavailable |
| Trubia 2006 [28] | 5 | BAC-FISH + RT-qPCR | coarse DNA + EVI1 RNA |
| De Weer 2008 [29] | 13 | BAC-FISH + RT-qPCR | 9 MSI2 RNA tested |
| MEASURE [19,30] | 7 | WGS | six primary positions plus tandem duplica-tion sensitivity |
| Diagnostic OGM series [9] | 12 | OGM + FISH + karyotype | no linked isoform RNA in inventory |
| 129-case FISH series [15,31] | 129 | FISH + karyotype | no linked isoform RNA in inventory |
| 97-case clinical series [8] | 97 | karyotype + FISH | 96 evaluable architecture; no linked iso-form RNA in inventory |
| IHC/cytogenetic series [32] | 37 | karyotype + FISH + IHC | isoform-blind protein |
| Reference cell lines | 6 | WGS/capture + 4C + RNA | segregated reference models |

The re-examined clinical cohort provides a complementary view of specimen-level chromosome 7 abnormality. Under the conservative loss indicator, 43/97 cases were positive: 13/39 inversions including pericentric configurations, 7/8 t(3;3), 2/15 t(3;21), and 21/35 other or complex rearrangements. The t(3;3) versus inversion contrast yielded an odds ratio of 14.0 and two-sided Fisher *P* = 0.00706. The earlier separately adjudicated 96-case loss endpoint gave 14/39, 7/8, 2/15 and 20/34, respectively; the translocation–inversion comparison remained evident (odds ratio 12.5, *P* = 0.0152). Pooling the canonical classes obscured the difference under that earlier endpoint (21/47 versus 22/49). The two definitions are retained separately. Neither the historical exact monosomy comparison nor the contemporary combined −7/del(7q) analysis [10] estimates the same phenotype. This is why the architecture, loss form and measurement pathway must remain distinct.

The aggregate clone-level review of the eight t(3;3) records identified four with explicit co-residence of the reported chromosome 7 lesion, one discordant for the specific founding chromosome 7 deletion, two unresolved and one without the evaluated endpoint. The discordant observation separates the original structural deletion from the rearranged clone; it does not establish normal chromosome 7 dosage in that clone. The specimen-level association therefore does not specify the derivative or clonal identity of the accompanying lesion. No case identifiers, karyotypes, exact patient timelines or patient-level reconstructions are disclosed.

Serial cytogenetic review documented both MECOM-first and chromosome-7-first reported configurations, co-presence at the earliest informative sample and unresolved trajectories. First documentation was not treated as true biological acquisition. No universal lesion-acquisition sequence was supported. High crude retention of neighboring lesions (96.5%) did not exceed a patient-preserving null (approximately 96.6%; P=0.708), and an exploratory nonmonotonic pattern (7/11 vs expected 4.2; P=0.057) was not sufficient to establish an evolutionary attractor. These results indicate that the combined state can be reached through multiple reported routes, while enrichment alone does not identify the rate of generating that state or the probability of retaining it. A derivative carrying chromosome-7 material is also not automatically evidence of two independent lesions. The physical architecture of each case determines the appropriate question.

### Derivative chromosome structure and transcriptional consequences

#### Atypical rearrangements have heterogeneous transcript profiles

If structural diversity can lead to the same regulatory outcome, what is that outcome? We analyzed the qualitative transcript calls in a source-described cohort of 33 atypical 3q26/MECOM cases [11]. The prespecified predominant phenotype was detectable EVI1 without detectable MDS1–EVI1 under the source assays. Twenty-six of 33 met that definition (78.8%; Wilson interval 62.3–89.3%). Four were positive for both RNA classes; three were negative for both. The exceptions are central to the scientific result. A double-positive result is not the same as failure to detect EVI1, and neither can be described as the canonical short-transcript phenotype.

The double-positive exceptions were source records SO-23, TG-01, TG-04 and TG-08. SO-23 had a reported t(3;6)(q26;q25) involving ARID1B; TG-01 had a reported rearrangement involving HSPA8 and MECOM. The double-negative exceptions were HF-21, HF-24 and HF-25; HF-21 was recorded with a complex 3q26 rearrangement involving FAM135B; the inherited partner-band notation (8p24) is invalid in human ISCN, whereas the annotated gene lies at 8q24.23. The precise derivative and partner breakpoint require verification, and HF-25 a t(3;10)(q26;q21) involving ARID5B. Some structures remain unresolved. The four source families contained 6/7, 1/1, 5/8 and 14/17 predominant-phenotype cases. Removing one family at a time left proportions from 75% to 84%. A worst-case reclassification analysis shows that even nine arbitrarily incorrect case classifications would leave at least 17/33 in the predominant category; ten could remove the strict majority. This does not estimate assay error rates. The calls reflect the assays reported in the original study; absence of a signal does not establish absence of the transcript.

The GSE286032 analysis used 45 MUTZ-3 libraries: control and two MECOM-targeting hairpins (SH1147 and SH1150), five nominal selection-time groups, and three replicates per group. The original source Salmon estimates include historical RefSeq transcripts NM_001105078 and NM_001105077. The former showed clearer suppression by the later reported nominal time. At the nominal 72-h group, the median estimates were 5.2779 TPM in control, 2.178 in SH1147 and 2.0572 in SH1150. These are RNA quantification estimates under the deposited index, not absolute protein amounts. The selection-time convention must be preserved rather than silently equating it to elapsed time since transduction or acute degradation.

The different accession kinetics demonstrate a measurement and biological distinction that a gene-level total could obscure. However, homologous sequence and transcript-index ambiguity must be addressed before interpreting a TPM difference as a unique full-length molecule. A suitable orthogonal test uses promoter- and splice-junction-specific RNA measurements, ideally phased to the derivative, together with a validated protein assay. We do not infer a single translated 1,051-amino-acid EVI1 product across all atypical cases.

Two source records explicitly linked cases upstream of the MDS1 promoter, one dual-positive and one dual-negative; the other 31 receiver categories remain unassigned. The 22 resolved cases and 23 positions are overlapping evidence units. No architecture-to-transcript category was imputed. Fig. 5a shows every original case, including all seven exceptions.

#### Different positions of enhancer relocation accompany different transcripts in t(3;8)

The decisive comparison holds the donor region approximately constant while changing its recipient-side geometry. Experimental dissection of t(3;8) established that MYC-associated blood enhancers can activate EVI1 through CTCF-facilitated contacts [12]. In the intronic configuration, the rearrangement interrupts continuity between the native MDS1 promoter and the internally initiated EVI1 transcript. By contrast, a patient-derived t(3;8)(q26.2;q24) model placed the chromosome-3 break 6.4 kb upstream of MDS1 and exhibited increased expression of both native transcript classes [20]. These observations are a biologically informative cross-study contrast: shared cytogenetic designation and a related donor region, but a different receiver-side break location and transcript outcome (Fig. 3). They are not a controlled same-patient or isogenic perturbation. The published work establishes the observed positions and RNA outcomes; the present receiver model proposes that promoter continuity, junction orientation, donor enhancer competence and local regulatory topology jointly constrain the accessible products. The respective roles of promoter continuity and CTCF-mediated contacts can be tested in junction-resolved derivatives.

**Fig. 3.**
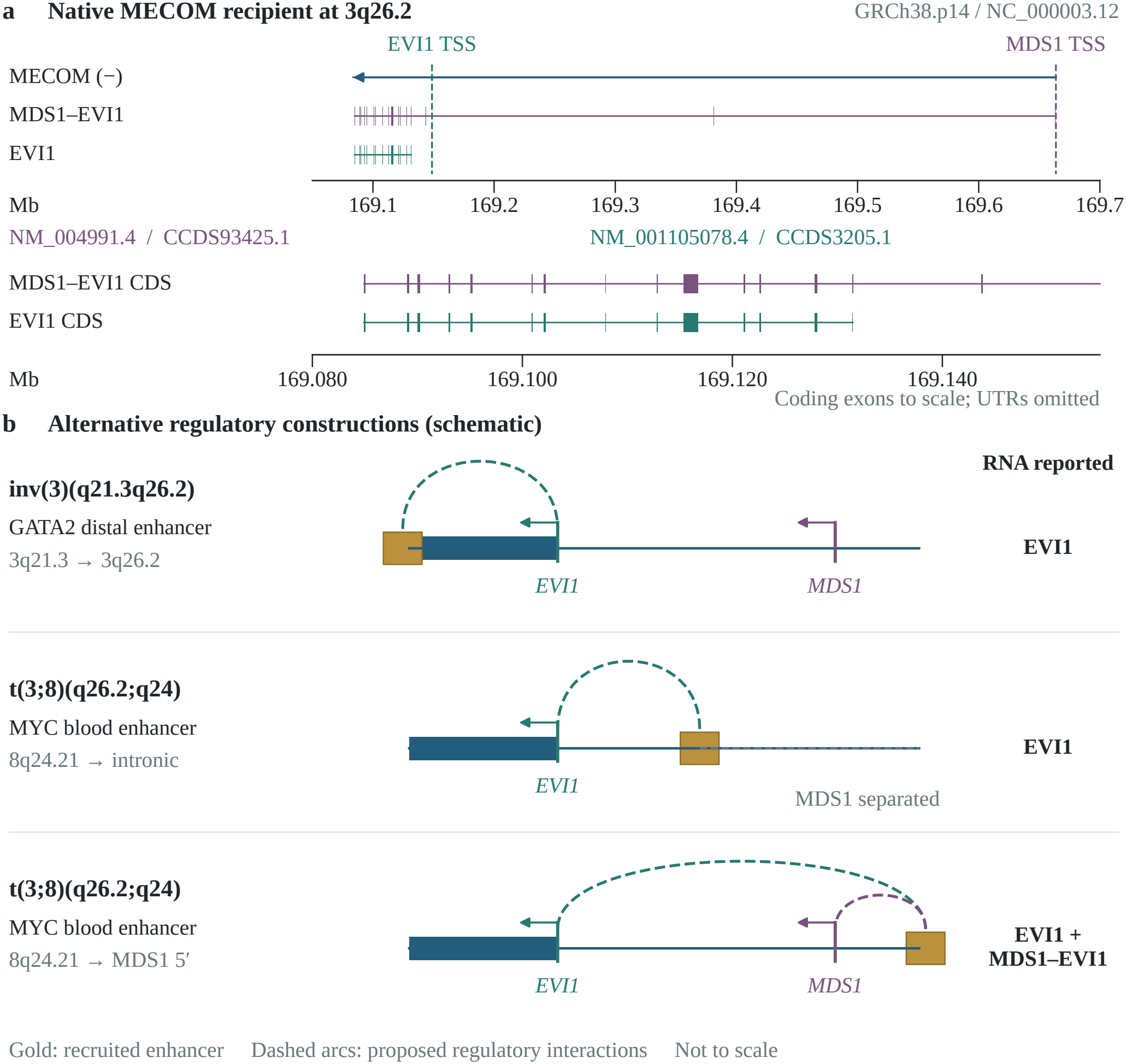
Recipient promoter geometry and reported RNA phenotypes. a, GRCh38 reference MECOM locus and the reported MDS1 and EVI1 transcription start sites on the reverse strand, with two reference coding-sequence tracks for MDS1–EVI1 (NM_004991.4, CCDS93425.1; 17 coding exons) and EVI1 (NM_001105078.4, CCDS3205.1; 14 coding exons), including a 75-kb expansion. Reviewed CCDS GRCh38.p14 coordinates are plotted to scale; untranslated regions are omitted (https://www.ncbi.nlm.nih.gov/CCDS/). b, Schematic comparison of enhancer and native promoter configurations in canonical inv(3), intronic t(3;8) and upstream t(3;8), with corresponding published RNA observations [1,11,12,20]. Gold identifies recruited enhancer regions; dashed arcs denote proposed regulatory relationships in the illustrative constructions. The RNA labels describe reported detection patterns, not quantitative expression. The lower tracks are not nucleotide-resolved patient derivatives or a validated prediction rule.

The HF-21 case, in which neither transcript was detected, is particularly informative. Its reported chromosome 8 short-arm designation is inconsistent with the mapped FAM135B locus at 8q24.23; this is distinct from the MYC blood-enhancer region at 8q24.21. Moreover, the original study describes a complex deletion affecting the MDS1 region [11]. Thus, the case cannot distinguish loss of native regulatory sequence from inadequate donor activity. It illustrates why a similar chromosome-3 breakpoint region need not predict the same RNA product. Chimeric RUNX1- and ETV6-associated transcripts constitute another route: they are distinct from the two native promoter-derived RNA classes even when a diagnostic assay amplifies shared junctions.

A fixed, structurally informed transcript-classification rule reached 16 correct classifications among 16 called events from an enriched 21-event set (five abstentions). In the strict external primary subset it called eight of eight correctly, but the subset lacked confirmed dual-negative examples and did not significantly improve on the subset majority under the reported paired comparison (P=0.125). Against the 26/33 predominant baseline in the atypical 3q26 enhancer study, improvement with zero regressions requires correctly resolving at least six of seven exceptions by exact two-sided McNemar testing. The available source linkage in that cohort does not meet this condition. We therefore retain the mechanistic contrast and an explicit abstention rule as a testable hypothesis, not a validated predictor. The 16/16 conditional result cannot be compared directly with an unconditional 26/33 baseline. The source-specific full linkage, model derivation and outcome definitions must be fixed before any future evaluation.

#### Breakpoint position relative to promoters and CTCF binding sites

The six primary MEASURE positions map across 783,005 bp of chromosome 3. The GRCh38 reference locus (NCBI Gene 2122 [34]) and the transcript annotations place the distal MDS1 TSS at approximately 169,663,712 and the internal EVI1 TSS at 169,148,742 on GRCh38. In the reported sequence data, MEA060 at 169,151,242 lies beyond the reported EVI1-proximal CTCF motif (169,149,479–169,149,498) yet within a broader reported CTCF ChIP region (169,150,742– 169,154,500). These are two different definitions of a landmark. A ±6.5-kb illustrative interval around MEA060 would span the EVI1 TSS and motif. This is a sensitivity envelope motivated by optical-label spacing, not an empirically measured OGM error distribution. The exact nucleotide position in the source WGS record does not by itself establish the orientation, integrity or activity of the motif in the final derivative. MEA226 at 169,745,142 is approximately 81.4 kb upstream of the MDS1 TSS, making it a candidate for paired isoform characterization. The upstream t(3;8) breakpoint is described by its published +6.4-kb offset, not represented as a newly sequenced exact junction. Commercial FISH probe footprints are displayed as approximate reference-anchored estimates based on reported component lengths, not sequence-aligned endpoints. Fig. 4 juxtaposes the six sequence-resolved observations with the 18 source boundaries from 12 independent optical-mapping cases in the diagnostic OGM series [9]. The reference maps display the gene interval, promoter landmarks and accession-specific reference coding exons without assigning exon structures to rearranged alleles. The maps distinguish position from contact or activation.

**Fig. 4.**
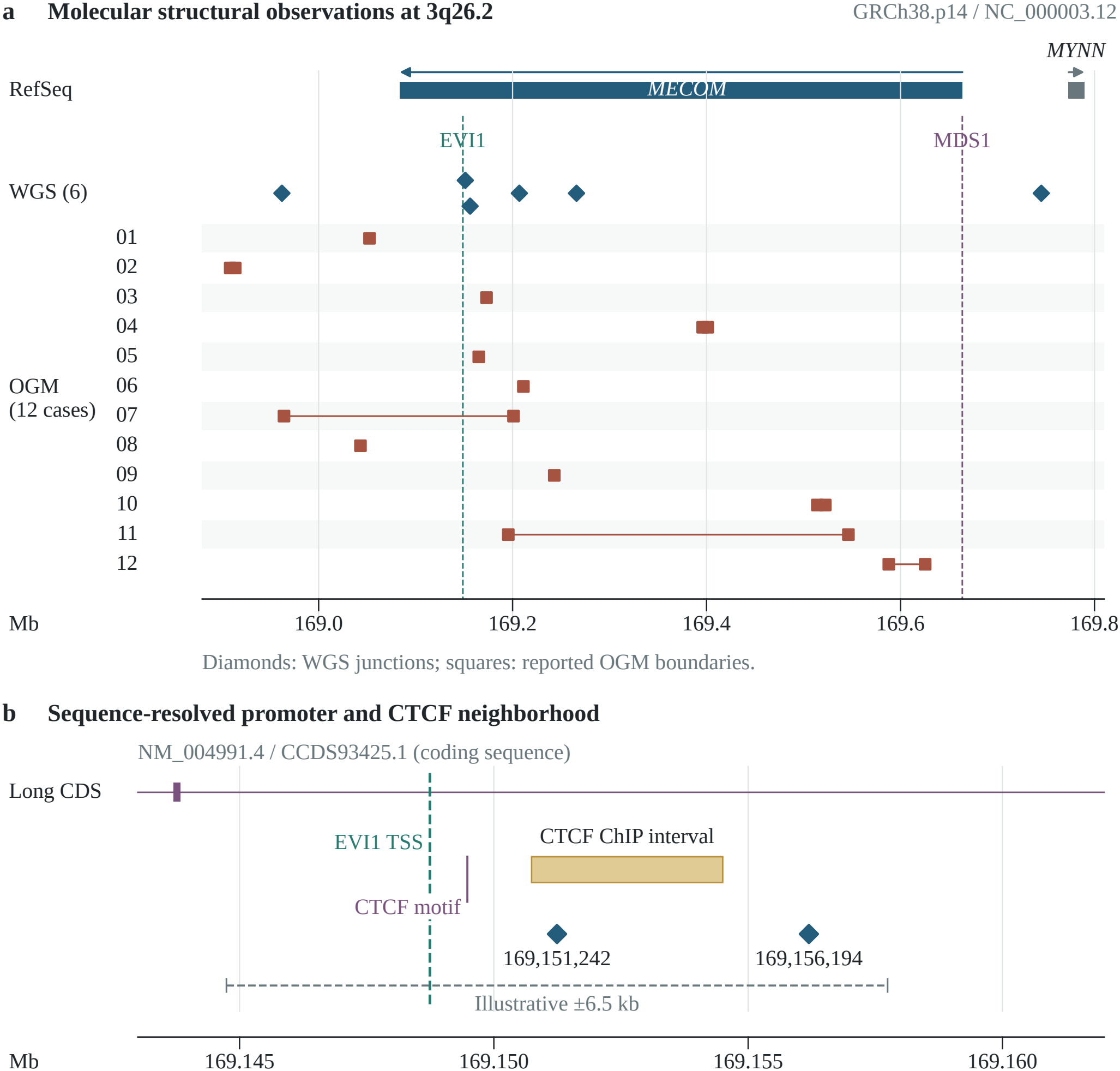
Structural observations relative to the MECOM recipient locus. a, GRCh38 (NC_000003.12) reference MECOM and MYNN gene intervals and source promoter landmarks, six whole-genome sequencing (WGS) breakend positions and 18 reported optical genome mapping (OGM) boundaries from 12 published cases [9,30]. Lines connect source-reported limits or endpoints, not confidence intervals or inferred sequence junctions. b, Enlarged view of the MDS1–EVI1 coding sequence (CCDS93425.1) within the displayed interval, the EVI1 transcription start site, reported CTCF motif and broader ChIP interval with two sequence-resolved breakends. The adjacent WGS positions in a are offset vertically to distinguish the symbols. The 6.5-kb sensitivity envelope on either side of MEA060 is illustrative, not an empirically measured mapping-error distribution.

**Fig. 5.**
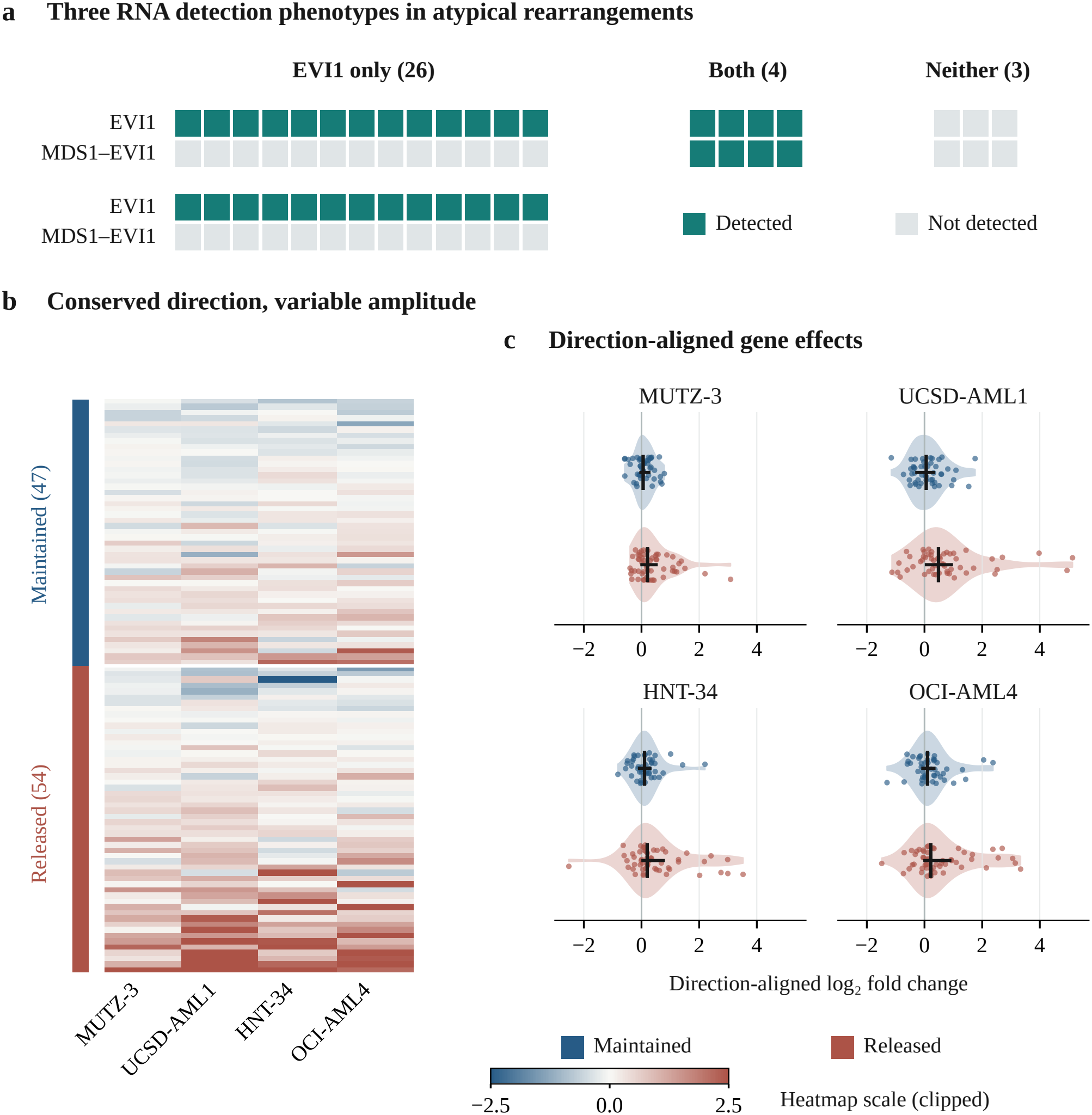
Native transcript outcomes and perturbation response. a, Each two-tile column represents one published atypical case; dark teal indicates detected RNA and pale gray denotes a negative source call. The 26 EVI1-only cases are arranged in two rows of 13. b, Heatmap of direction-aligned six-hour log2 fold changes for the same 101 genes (47 maintained, 54 released) across four acute-degradation models, ordered by arm and mean response, with colors clipped at ±2.5. c, Individual gene-level effects for each model and arm; violin widths represent their empirical distribution, and black marks indicate the median and interquartile range. Genes are not independent biological replicates.

#### A perturbation-defined response transfers across AML models

The most direct functional question is what changes when MECOM is removed. Functional perturbation studies established that MECOM represses myeloid differentiation through dose control of CEBPA, including the CEBPA +42-kb regulatory element [35,36]. Earlier work implicated MYB-dependent enhancer activity, CTCF-facilitated enhancer contacts, altered EVI1 splicing and CTBP2 interactions [12,13,37,38]. These are published biological anchors. We do not claim their discovery as a result of the present reanalysis. Our question is different: how much of a separately defined MECOM response transfers across experimental contexts, and what does the response tell us about the cells observed in human leukemia?

We predefined a 173-gene RNA response set in MUTZ-3 from two MECOM-targeting shRNAs. Ninety-nine genes increased and 74 decreased under the original nominal 24-h comparison; MECOM itself was excluded. We refer to these as the *released* and *maintained* arms, respectively. The names describe the sign of an observed response to depletion. They do not imply direct protein binding to each gene. One hundred seventy of 173 retained directional support at three or more later groups and 166 at all four later groups in the original source replay. The two hairpins reduce reliance on one reagent. Later groups share a common experimental system and are not independent patient replications. The M173 set must not be confused with a separately published 173-member set merely because both lists have the same length.

GSE284558 contains 28 RNA-seq libraries used in the acute degradation analysis. The four models were MUTZ-3, UCSD-AML1, HNT-34 and OCI-AML4; MUTZ-3 also had a later 24-h contrast. MUTZ-3 has a reported inv(3), UCSD-AML1 and HNT-34 reported t(3;3) contexts, and OCI-AML4 a KMT2A-rearranged context with complex parental chromosome-3 architecture. OCI-AML4 is not a clean structurally normal chromosome-3 control. Engineered subclones may differ from parental karyotypes. Model-specific architecture must therefore be verified before using these lines to isolate a particular chromosome lesion.

The principal robust result is transfer of response direction. In the common 101-gene comparison (54 released, 47 maintained), equally weighted raw log2 fold changes were +0.581 and −0.136, respectively: the arm difference T = 0.717 (gene-resampling interval 0.48–0.97; conditional label permutation P < 5 × 10^−6^). The historical aligned summaries (+0.546 versus +0.139 under median-ratio normalization; +0.605 versus +0.075 under library-size normalization) are separate estimates. The corrected aligned-arm difference D = +0.445 is below the arbitrary-label expectation +0.494. Thus the direction-specific transfer is not equivalent to demonstrating stronger derepression amplitudes after controlling for the overall shift. The complete sensitivity estimands are retained in the supplement. The four lines are fixed experimental contexts; gene resampling is not patient replication. The earlier count-model refit used 53 released and 48 maintained genes, so its estimates are not averaged with the original fit.

A response programme can be directionally reproducible without giving an accurately calibrated prediction in a new model. The historical leave-one-line-out analysis gave Spearman correlations of 0.531 (HNT-34), 0.552 (MUTZ-3), 0.618 (OCI-AML4) and 0.550 (UCSD-AML1). Mean absolute prediction error (MAE) was lower than a zero-effect predictor in three lines, but in MUTZ-3 it was 0.531 versus 0.422 for zero. In the earlier mechanistic prediction comparison, the direct training-model mean gave an MAE of 0.5073, better than models based on acute RNA plus CtBP features (0.5271), acute RNA alone (0.5288), CtBP alone (0.5473), direction and abundance (0.5635) or CEBPA at the later nominal time (0.5655). These comparisons use fixed held-out cell-line definitions, not patient forecasts. The negative performance comparisons are informative: adding a biologically plausible variable does not establish mechanistic explanatory power if it cannot improve a simpler empirical prediction.

A biologically interesting observation is that HNT-34 exhibits strong early derepression after MECOM removal despite a reported apoptotic response, while MUTZ-3 and UCSD-AML1 show differentiation-associated changes. The common-gene analysis establishes that there is no general absence of early released-arm response in HNT-34. In fact its early aligned mean exceeds that in MUTZ-3. But the phenotypic comparison must be interpreted carefully.

We previously searched for a direct molecular link between MECOM and chromosome 7, including candidate SAMD9/SAMD9L regulation, chromatin accessibility and long-range contact evidence. The chromosome-7 analyses did not support a coherent chromosome-7 accessibility response, a convincing acute direct SAMD9/SAMD9L response, or reproducible chromosome-7 contacts from the examined CEBPA promoter and +42-kb viewpoints. These assays do not exhaust MECOM occupancy, other chromatin viewpoints, or the possible effects of chromosome dosage. A formal chromosome-wide competitive enrichment test was not available. These negative results narrow the hypothesis toward dosage-dependent cellular competence rather than a direct chromosome-wide target pathway. A chromosome-7 loss may affect tolerance or propagation without being a direct transcriptional target of MECOM. Published del(7q) and monosomy-7 studies provide biologically relevant context for dosage and drug-response questions [39,40,41,42]; their findings do not establish an identical mechanism in every MECOM architecture. Pediatric and adult evidence must not be pooled by default.

Fig. 5b,c display the direction-aligned degradation effects for the 101 common genes from the predefined 173-gene response set. In the reanalysis of 2,000 abundance-matched gene draws per normalization, none reached the observed raw arm separation: 0.680214 (library-size) and 0.684664 (median-ratio), compared with null 97.5th percentiles of 0.119929 and 0.120108. The plus-one empirical tail probability was 1/2001 in each. This is a distinct historical fit from T = 0.717, not a pooled estimate. Matching used mean normalized abundance, not variance or detection rate. These two independent perturbation designs support directional transfer of the defined programme. Quantitative protein loss at matched RNA timepoints, a degron-only control, and a separate model of protein-level specificity is unavailable here; the joint sample-label permutation preserves observed intergene dependence under its exchangeability assumptions. The arm statistics therefore measure response separation under the supplied designs rather than target-specific causal effects or a calibrated estimate of amplitude.

The protein-recognition and splice-junction analyses are presented in Supplementary Fig. 5 and the accompanying supplementary molecular analyses. They provide useful boundary conditions rather than evidence of altered protein binding in different derivatives. In particular, the native 8ATI calibration was not recovered, so the short-versus-long peptide prediction result remains a predictor-specific boundary sensitivity, not a measured biological interaction change.

### Leukemic cell states and clonal composition

#### Chromosome 7–associated RNA allelic imbalance in cells classified as monocytes

A bone marrow sample contains cells at many stages of differentiation. Hematopoietic stem cells (HSCs) and progenitors are immature and can give rise to other blood cells. Monocytes are a more mature myeloid lineage. An AML population may contain cells that resemble both. If an assay measures RNA in all the cells together, the result depends on how many cells of each kind are sampled, as well as on how much RNA each cell produces.

We used the public AML328 single-cell dataset from van Galen et al. [43], which has diagnostic and three post-treatment samples. All four original count and annotation pairs were reconstructed, giving 6,405 cells, of which 2,152 had source malignant-state classifications. All 24 malignant-state count combinations and cell-level RNA total checks were recovered in the later independent analysis. Source annotation means that a cell resembles an inferred malignant developmental compartment, not that its MECOM junction has been verified. The original study used transcriptome-based random-forest classifiers, trained in part using mutation-positive AML cells [43]. To separate developmental classification from the measured RNA and chromosome-7 signals, we independently assigned broad lineage using healthy marrow reference pseudobulks, excluding MECOM, the fixed 173-gene programme and all chromosome-7 genes. The deposited malignancy assignment remains a separate source label. This does not constitute genotype-based classification.

At diagnosis, MECOM was detected in 73/143 malignant-classified HSC-like cells (51.05%), 145/281 progenitor-like cells (51.6%), 12/52 cDC-like cells and 16/214 monocyte-like cells (7.48%). The primitive-to-mature detection difference was observed across the AML328 longitudinal series. The exact three-bin diagnostic distributions were 70 zero, 32 one and 41 at least two MECOM UMIs among the HSC-like cells; 198 zero, 13 one and three at least two among the monocyte-like cells. The UMI is a unique molecular identifier used to estimate sampled RNA molecules, not a direct measure of every transcript in the cell. A zero may mean genuine low abundance or insufficient sampling. These distributions constrain models of detection; they do not identify burst kinetics or rearranged genotype by themselves.

The difference survives exact depth equalization; the HSC-like expected detection probability stays between approximately 26.6 and 33.3%. However, normal-classified diagnostic HSCs also show higher MECOM detection than normal-classified monocytes. The direct gradient is therefore not unique to leukemia. In the same patient, the raw normal-classified monocyte rate was 7/79 versus 16/214 malignant-classified monocytes (Fisher P approximately 0.807); this is a lack of clear difference, not proof of equal biological transcription. The independent donor comparisons above are a stronger physiological reference. The appropriate hypothesis is that an oncogenic rearrangement may operate within an existing developmental regulatory architecture, possibly amplifying a component of it, rather than universally abolishing normal differentiation-dependent regulation.

The AML328 dataset (GSE116256) includes 6,405 cells from four serially sampled specimens. Reconciliation of the source expression, annotation and nanopore files identified 97 cells with deposited somatic mutation evidence. Of these, 47 lacked detected *MECOM* RNA; 17 were assigned a normal transcriptional classification, and 13 of these 17 lacked detected MECOM. The mutation markers are not patient-specific *MECOM* rearrangement junctions. Nonetheless, their positive observations show that undetected *MECOM* RNA and a normal transcriptional label cannot generally be treated as evidence of absence of the tracked somatic lesion. Among TP53 mutation-positive cells at Day 29, MECOM was detected in 27/39 HSC-like or progenitor-like cells versus 2/13 cells in other states. This within-patient contrast is driven primarily by the progenitor-like compartment and is not an independently verified HSC–monocyte comparison among rearrangement carriers.

To test whether the RNA-defined malignant compartment captures the entire chromosome-7-abnormal population, we reconstructed the diagnostic specimen’s barcode-resolved sequencing alignments from SRR8521664. Across 144,173,846 archived spots, the workflow recovered 10,820,893 high-confidence alignments, including 354,083 on chromosome 7; 1,009 of 1,094 cell barcodes were eligible for exact sequence matching. The other 85 contained ambiguous bases and were retained as unresolved in the finite census. Candidate loci were selected using biallelic observations in normal-labelled lymphoid cells; malignant-labelled cells provided the predominant allele orientation. At ACTB rs7612, 391/394 malignant-labelled observations and 58/59 normal-labelled monocyte observations supported the same T allele. Outside ACTB, 303/307 malignant-labelled, 23/23 normal-labelled monocyte and 35/35 normal-labelled erythroid observations supported the corresponding malignant-associated alleles. The latter observations were distributed across 21 monocytes and 18 erythroid cells. The signal was therefore not confined to a single deeply sampled cell or a single marker. The eight non-ACTB chromosome-7 loci were selected exploratorily and observations across loci and cells need not be independent.

We assessed chromosome dosage-associated expression using four unselected healthy marrow references from the same study. State-matched pseudobulk gene expression was normalized and compared across autosomes, excluding ACTB and other specified genes to reduce direct overlap with the allele analysis and regulatory targets. At diagnosis, chromosome 7 ranked as the most depleted evaluable autosome in malignant HSC-like, progenitor-like and monocyte-like populations, and in normal-labelled monocytes and early erythroid cells. Normal-labelled monocyte and early erythroid populations had median uncentered chr7 log2 ratios of −0.769 and −0.898, respectively; both retained rank 1 across 45/45 and 27/27 donor/normalization configurations. These are sensitivity analyses, not independent biological replicates.

In later samples, normal-labelled late erythroid cells exhibited a persistent selective chromosome-7 expression deficit. The fixed healthy-reference analysis yielded centered log2 ratios of −0.726, −0.628 and −0.797 at Days 29, 113 and 171. Chromosome 7 ranked first against each of the four healthy donors at each of the three timepoints. MECOM detection declined from 8/76 cells at Day 29 to 0/42 and 0/16 at the later timepoints. At Day 29, four of five late erythroid cells with deposited TP53 mutation evidence lacked detected *MECOM* RNA. The later specimens do not provide mutation linkage for the corresponding erythroid cells. Thus a persistent chromosome-associated expression pattern can coexist with undetected RNA, but persistence of the same genetically defined erythroid lineage remains a hypothesis.

The cell-weighted analysis shows exclusive concordance at non-ACTB candidate loci in 203/207 informative malignant-labelled cells, 21/21 normal-labelled monocytes and 18/18 erythroid cells. Removing the largest contributing cell preserves the latter two observations; the exploratory strong-locus screen identified eight non-ACTB chr7 loci versus eight across all other autosomes combined. These are descriptive, opportunity-unmatched controls rather than a formal enrichment test. We next asked whether these allele-bearing cells retain developmental identity when neither MECOM nor the candidate response genes nor chromosome 7 contributes to classification. Four healthy donors provided 24 donor-state pseudobulks; a donor-balanced nearest-centroid procedure used three alternative feature-set sizes. All 24 held-out pseudobulks were assigned to the expected broad lineage at each size. Across the four AML328 samples, 6,104/6,405 cells had concordant assignments at all three sizes. The diagnostic monocyte result was striking: all 21 informative source normal-labelled monocytes with exclusive concordance retained monocytic identity in every model. In contrast, only nine of 18 informative erythroid cells retained erythroid identity in the middle specification, and six in all three. This difference identifies the monocyte compartment as a more robust location for testing the genomic–phenotypic distinction (Supplementary Fig. 4).

In AML328, the developmental detection contrast survived independent reassignment and depth control at all four timepoints. Ambient RNA and doublets were not explicitly modeled. Among stable source malignant-labelled primitive and monocyte populations, detection was 219/423 versus 20/246 at diagnosis, 652/1,102 versus 1/24 at day 29, 26/55 versus 3/94 at day 113 and 72/135 versus 0/14 at day 171. The diagnostic source normal-labelled monocyte subset with stable lineage assignment also exhibited a chr7 median expression residual of −0.907 across 59 eligible genes (89 cells; lowest of 22 evaluable autosomes). Stable erythroid subsets retained selective depletion at all four days (−1.080, −1.020, −1.063, −0.963; 14, 89, 44, 22 cells; 89 genes). The coarse lymphoid grouping sometimes also ranked chr7 lowest, based on only six eligible chr7 genes; the finer deposited-state analysis remains important. The healthy reference is shared between the classifier and residual calculation, although chr7 is withheld from classification. This independent developmental assignment strengthens the monocytic phenotype, not the evidence for a specific DNA genotype. Allele orientation remains source-label defined; ambient RNA, doublets, allele-specific expression and mapping bias remain unresolved. Fig. 6 aligns the individual-cell mutation and RNA observations with chromosome-wide expression residuals in independently reassigned lineages. The original fine-state counts and reassignment results are retained in Supplementary Information.

**Fig. 6.**
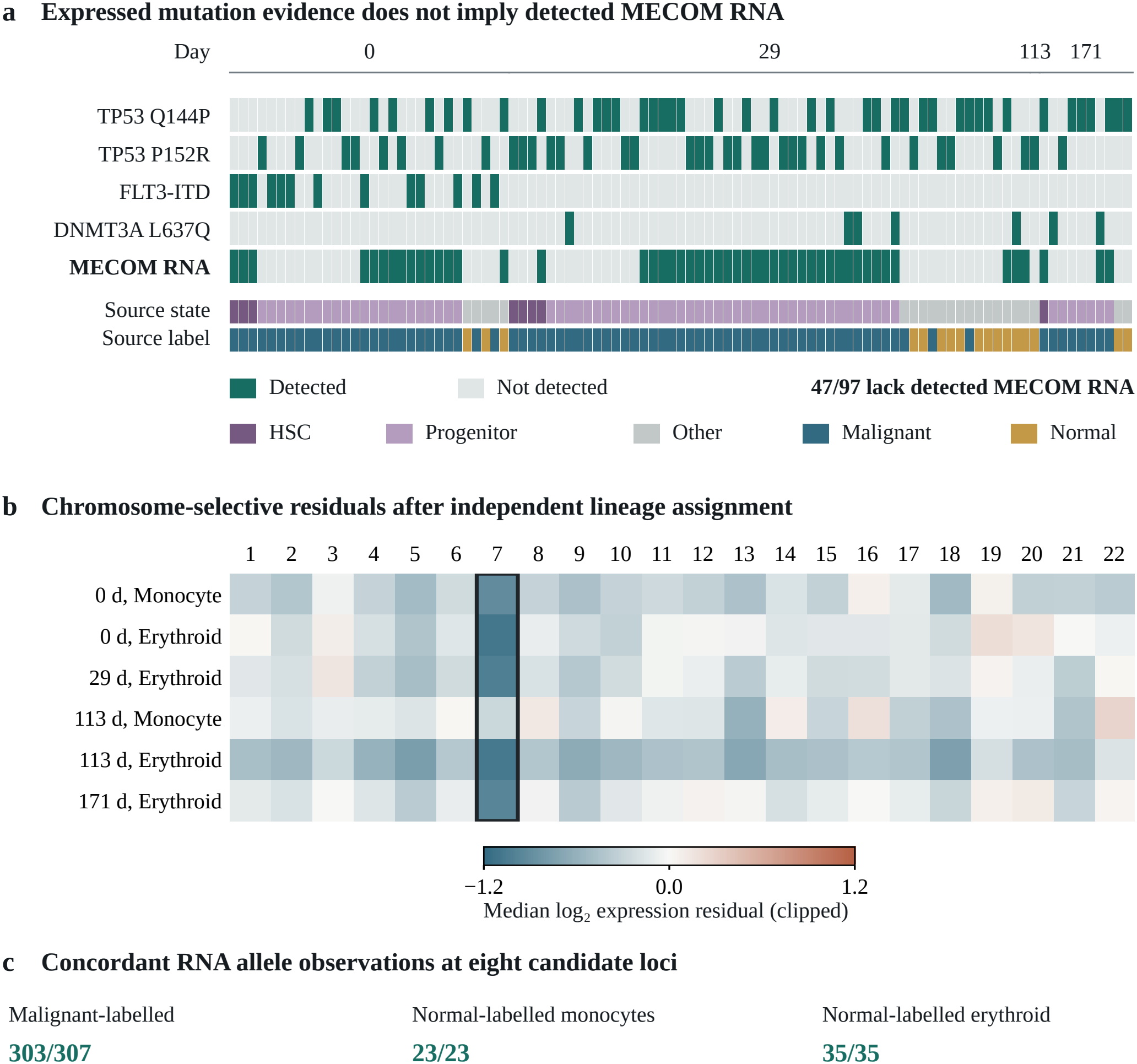
Mutation evidence, RNA detection and chromosome-selective expression in AML328. a, Every column is one of the 97 cells with deposited expressed somatic-mutation evidence, ordered by sampling day, source state, MECOM detection and depth. Pale tiles denote no detected signal, not a reference genotype. The bottom tracks retain the deposited developmental and malignancy classifications. b, Median expression residuals for all evaluable autosomes in source normal-labelled monocyte and erythroid populations with stable independent lineage assignment; chromosome 7 is outlined. c, Concordant RNA allele observations at eight non-ACTB chromosome 7 candidate loci, with their original denominators. The panels represent one longitudinal patient, and none measures the patient-specific MECOM DNA junction.

**Fig. 7.**
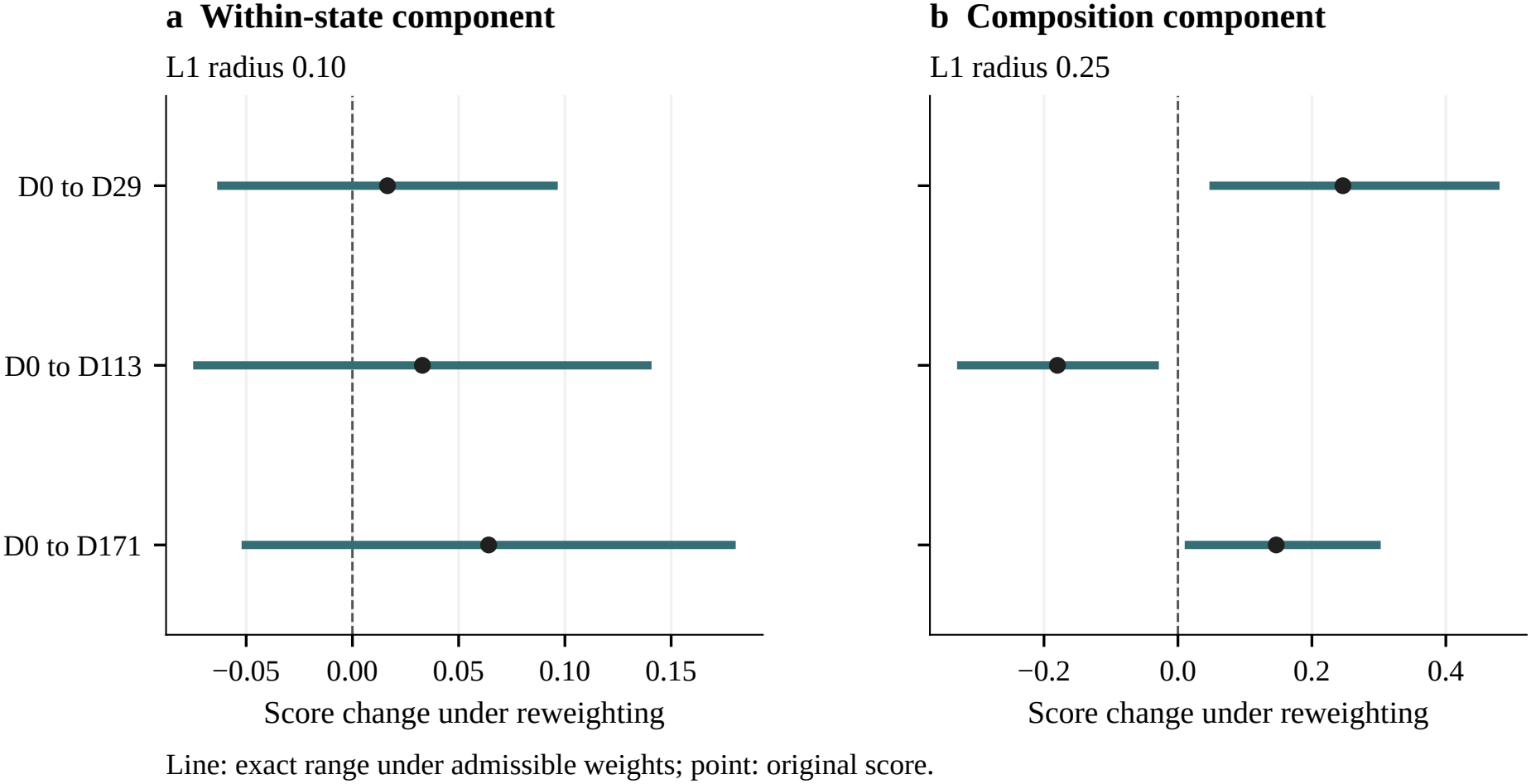
Exact gene-weight identified ranges for the longitudinal score. Intervals represent admissible analytical weights, not inferential confidence intervals. The estimand and normalization differ from the later cell-level matched comparison. See Supplementary Information, original source score decomposition, and the admissible weight sets.

#### Genotype-confidence thresholds change the observed developmental composition

We examined the public CloneTracer deposit (Beneyto-Calabuig et al., Cell Stem Cell 2023 [44]). The 101,767-cell processed object includes 19 AML patients, a study healthy donor and integrated reference cells. Published leukemia probabilities and state annotations were preserved. This study already demonstrated leukemic differentiation into normal-like monocytes; we instead asked how the detectability of MECOM varies across those compartments. At diagnosis, 8,708 monocytes and 1,165 erythroid cells were labelled leukemic by the original model. These are selected cell census counts, not clinical prevalence estimates.

Three expression-discovered patients (A.1, B.3 and B.4) had substantial immature-to-monocyte MECOM detection differences. A.1 had 1,514/1,684 immature cells and 16/48 monocytes with detected MECOM, a 56.6 percentage-point contrast. B.3 and B.4 showed 27.1 and 26.0-point contrasts. The A.1 pattern was unchanged when requiring leukemia probability >0.99. To isolate the effect of recorded library size, we calculated the exact expected detection after sampling a fixed number of recorded counts without replacement from each eligible cell. At 4,000 counts, A.1 retained a 41.9-point difference (1,682 immature cells; 48 monocytes), B.3 9.5 points (160; 1,912), and B.4 11.8 points (22; 1,837). At 8,000 counts these were 52.7, 18.7 and 21.0 points, with differing eligible populations. This count-thinning experiment does not reproduce upstream capture failure. Nevertheless, it shows that differences in recorded library size alone cannot account for the observed gradients in the eligible sets.

MutaSeq (Velten et al., Nature Communications 2021 [45]) provided 5,228 cells across four AML patients and a healthy donor, with published clonal and developmental-state assignments. Direct mutant/reference RNA count assays were recovered for P1 and P2. P1 had no detectable MECOM in the deposited count matrix, including 277 cells carrying at least two mutant reads and ≥10% mutant fraction for CEBPA or KLF7. This is an assay-level negative result requiring upstream feature audit, not evidence that MECOM was biologically absent. In P2, 7/175 cells with qualifying NPM1 mutant evidence had detected MECOM. Neither case establishes direct *MECOM* rearrangement carriage.

P2 allowed a more specific comparison of clonal evidence patterns. Using the published clonal hierarchy, we defined an ancestral-compatible group by at least two of three shared mitochondrial mutant markers, NPM1 reference-only observations, and no qualifying later mitochondrial marker. The later leukemia-associated group required the shared pattern and both NPM1 and later mt5999 mutant observations. In primitive/CD34-positive states, MECOM was detected in 16/43 ancestral-compatible cells and 1/20 later-associated cells at the two-read threshold. Requiring reference-only evidence at both later loci retained a contrast of 16/39 versus 1/20. Matching the exact deposited states and library-size quartiles yielded a 33.4-point difference in the overlap population (28 versus 16 cells). The ancestral-compatible category is not a definitively preleukemic genotype, because reference-only RNA cannot exclude the corresponding mutant DNA. The comparison suggests a nonmonotonic relationship between clonal progression and expression visibility rather than a universal increase in *MECOM* RNA during malignant transformation.

In P2, applying a clone-likelihood threshold changed the developmental representation of the retained preleukemic-labelled population. At threshold 0.8, 208/364 cells remained and MECOM detection increased from 31/364 (8.52%) to 26/208 (12.50%). At threshold 0.9, only 31/364 cells remained, with one MECOM-positive cell (3.23%). One of 82 cells in the highest CD34 quartile remained. Using a baseline-referenced exact additive decomposition over the original within-patient FACS CD34 quartiles, 4.28 of the 5.29-point decrease at threshold 0.9 was attributable to altered quartile composition and 1.01 points to within-quartile selection. At 0.8, the increase of 3.98 points included 3.76 points attributable to composition. These are exact descriptive identities, not causal allocations. For the published leukemic population, requiring at least two NPM1 mutant reads retained 181/502 cells and changed MECOM detection from 14/502 (2.79%) to 8/181 (4.42%). Selection for direct positive genotype evidence can thus modify the observed regulatory readout, even in a targeted genotype assay.

Fig. 8b displays the actual CD34-quartile retention counts. At likelihood ≥0.90, only one of 82 highest-quartile preleukemic-labelled cells remained; the exact decomposition reproduced a −4.28-point composition component of the −5.29-point detection change. New MECOM/M173-excluded classifiers have not been trained in these external cohorts.

**Fig. 8.**
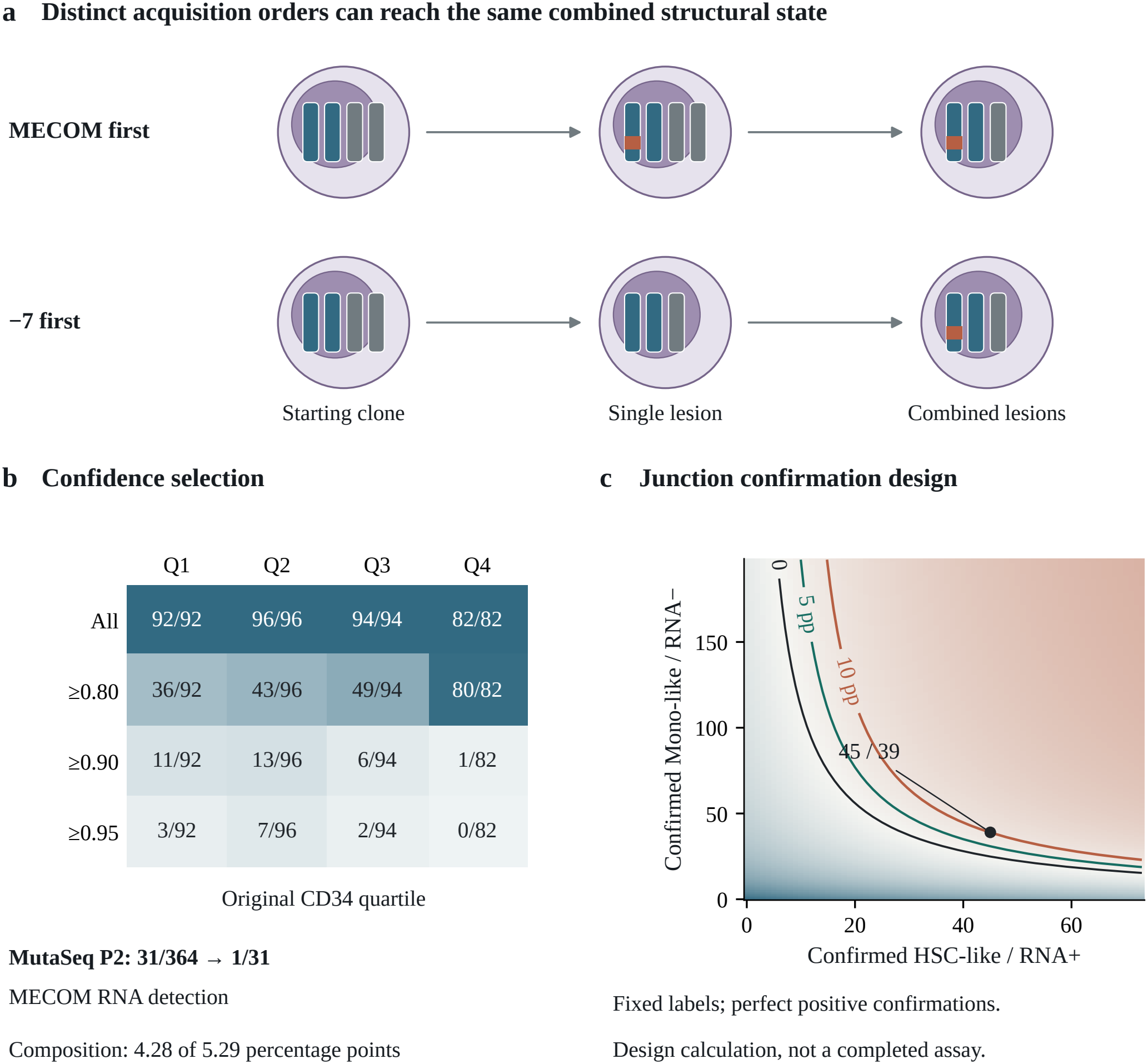
Discriminating biological histories. a, Conceptual alternative lesion orders, not inferred patient ancestry. Blue and gray bars inside the schematic cells represent two chromosome 3 and two chromosome 7 copies, respectively; rust denotes a MECOM rearrangement. b, Actual MutaSeq P2 CD34-quartile retention counts as confidence criteria change. c, Exact finite-census lower bound and example confirmation allocation for a prospective assay under the fixed deposited partition and perfect positive calls; no new junction measurements were made.

#### Cells without detected MECOM RNA can retain a perturbation-associated expression pattern

Using the fixed signed M173 gene set, we mapped 168/173 genes across the four AML328 expression matrices (71 maintained and 97 repressed). A conservative sensitivity analysis restricted the set to chromosome-annotated non-chr7 genes (61 maintained, 84 repressed). Cell scores were defined as the mean across the respective predefined arm of log2(10,000 × recorded gene count / recorded total + 0.1), with signed score equal to maintained minus repressed. This is a newly specified expression-similarity estimand, not the historical pseudobulk score or direct activity of MECOM protein. The source count and mutation files were verified against the original hashes.

Of 97 mutation-evidence-positive cells, 50 had detected *MECOM* RNA and 47 did not. Exact matching on day, deposited cell type and within-day depth quartile yielded eight strata with both detection states (41 detected and 31 undetected; 61/72 were progenitor-like). We weighted within-stratum differences by n_detected n_undetected/(n_detected+n_undetected). The maintained-arm detected-minus-undetected difference was +0.000249 score units; the released arm +0.004692; the signed score −0.004443. Excluding chr7 and unmapped genes gave −0.000149, +0.021581 and −0.021730 respectively. TP53-only results were similarly close to zero (+0.009309 signed score, −0.001895 after exclusion). A conditional stratified cell-resampling sensitivity yielded a central 95% range of approximately −0.064 to +0.055 for the primary signed-score contrast; leave-one-stratum-out contrasts ranged from −0.029 to +0.060. This is conditional on the observed cells and strata and is not a patient-level confidence interval or an equivalence test. Some strata are extremely small, and the common-support estimand cannot be transported to all mutation-positive cells or later erythroid populations.

We did not observe a large point contrast on the original matched support. Under the independent broad-lineage partition, the overlap population included 46 detected and 36 undetected mutation-positive cells across seven strata. The overlap-weighted signed contrast was +0.0275, but the diagnostic and day-29 estimates were −0.172 and +0.123, respectively. Broad lineage merges distinct developmental states; these are different conditional estimands. The changing sign is more informative than the pooled near-zero value. The conditional interval (−0.06351 to +0.05537) does not exclude differences outside ±0.05, and no equivalence margin was prospectively specified. Patient-specific junction linkage is required to attribute a contrast to regulation within carriers.

We asked whether the similar M173 profiles in detected and undetected mutation-positive cells reflect a reproducible abnormal expression programme relative to healthy marrow. Four independent donor pseudobulks were available, not their complete cell-level counts. We restricted all four AML328 matrices and healthy donor pseudobulks to 27,899 common measured genes; 168 M173 genes (71 maintained, 97 released) were retained, and 145 (61/84) after exclusion of chromosome 7 and unannotated genes. For each state and donor we transformed normalized pseudobulk counts as log2(CP10,000 + 0.1), took the median healthy value for each gene among at least two donors of the corresponding state, then averaged patient-minus-reference differences separately by arm. A patient-state residual is not a paired within-donor causal response. The signed contrast is the difference between these residual arms.

Both arms may move together. In mutation-positive progenitor-like cells at diagnosis, the signed residual was −0.043 in 11 detected and +0.276 in 11 undetected cells; on Day 29 it was +0.313 in 28 detected and +0.026 in ten undetected cells. Late erythroid signed residuals were +0.045, −0.181 and −0.105 at days 29, 113 and 171; the later cells lack direct mutation linkage. The sign and ordering are not invariant over time. These results do not establish normality, epigenetic memory or a stable genotype-specific activity score. Instead, they indicate why a context-conditioned expression programme and its measured intervention response must remain distinct estimands. All donor-specific gene residuals, including lymphoid controls, are in the supplementary results.

The exact two-order composition decomposition assigns 93.7%, 122.4% and 69.6% of the observed changes at D29, D113 and D171 to changing cell-state composition, respectively; a value exceeding 100% reflects an opposing within-state component (Supplementary Information). The patient-level interpretation is clear. A fall in a bulk programme during therapy may occur because an immature compartment contracts, because expression changes within a compartment, or both. A persistent genotype can remain in an unmeasured or low-expressing state. Conversely, a shift to more immature cells may increase a score even without increased expression in each primitive cell. For a clinical marker intended to assess the burden of a structural clone, genotype-linked measurement is needed. The present study does not validate an RNA score as a substitute for standard measurable residual disease testing or as a basis for treatment selection.

#### Sensitivity of longitudinal expression scores to gene weighting

Decomposition of the fixed 173-gene score distinguishes changing population composition from changing within-state expression. For perturbations with L1 radius 0.10 and a twofold cap on each equal baseline weight, the exact within-state ranges were −0.06366 to +0.09664 at day 29, −0.07495 to +0.14079 at day 113, and −0.05217 to +0.18039 at day 171. At the larger radius 0.25, composition retained its sign in all three contrasts: +0.04695 to +0.48024, −0.32976 to −0.02847 and +0.01012 to +0.30278, respectively. The contrast is substantive: directional conclusions about the within-state component are fragile under admissible gene weighting, whereas the composition component is comparatively stable under the tested family. These are exact extrema of the observed score under specified weights, not sampling confidence intervals or causal decomposition of regulatory activity. The original source replay and independent linear-programming certificate are retained in the accompanying data.

| Diagnostic AML328 state | Cells | Maintained residual | Released residual | Signed residual |
|---|---|---|---|---|
| Malignant-labelled HSC-like | 143 | +0.393 | +0.400 | −0.007 |
| Malignant-labelled monocyte-like | 214 | +0.193 | +0.215 | −0.022 |
| Malignant-labelled progenitor-like | 281 | +0.177 | +0.023 | +0.154 |
| Normal-labelled Mono | 79 | +0.267 | +0.111 | +0.156 |
| Normal-labelled early erythroid | 44 | +0.127 | +0.079 | +0.048 |

#### A proposed junction-specific assay to distinguish clone composition from transcription

The central biological question is whether the mature-looking cells carry the same MECOM derivative. The diagnostic specimen contains a structural abnormality, and cells with a malignant-like RNA profile need not all carry it. A mature compartment may contain fewer rearranged cells (clone sorting), rearranged cells with lower MECOM transcription (state-dependent attenuation), or a combination. Let *p* be the observed detection rate, *c* the true carrier fraction, *q* detection among carriers and *b* detection among noncarriers. The observation equation is

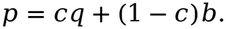

If only *p* is measured, many combinations produce the same observation. The previous latent three-bin enumeration supplied explicit examples of low carrier fraction and of high carrier fraction with reduced transcriptional output. These were compatible constructions, not measurements of a patient’s actual clone composition. Even additional expression features from the same cells do not automatically distinguish them if their genotype relationship is unknown.

This is where the finite-cell result in the quantitative foundations makes a practical advance. At diagnosis, even without any assumption about noncarrier expression, if both state groups independently have a minimum rearranged-cell fraction of 80%, the worst-case remaining gap in carrier detection is about 29.47 percentage points. The relaxed minimum common purity thresholds for a strictly positive gap on days 0, 29, 113 and 171 are 56.43%, 51.02%, 47.39% and 41.27%, respectively. These are requirements for a measurement, not estimates of clone purity.

A more efficient approach does not require confirming the same fraction in every stratum. Prioritize HSC-like cells in which MECOM was detected and monocyte-like cells in which it was not. If *a* and *b* of those respective cells are correctly confirmed to contain the patient-specific junction, the finite-census guaranteed gap is

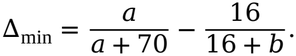

The strict positive criterion is *ab* > 1,120. All other cells may be assigned their most unfavorable compatible genotypes. This is an exact positive-confirmation design under the fixed deposited state partition; it does not assign unverified cells to a clone. The minimum successful confirmations for gaps strictly greater than 0, 5 and 10 percentage points are 67/75/84 at diagnosis, 26/37/48 at Day 29, 11/12/14 at Day 113, and 2/3/4 at Day 171 under the original deposited HSC-like/monocyte-like partitions. Under the stable broad primitive/monocyte partition the corresponding minima are 128/147/167, 43/69/98, 19/22/25 and 2/5/9. The broader primitive group includes progenitors and is not the same estimand; its larger confirmation burden is a consequence of the actual cell census. These are alternative indexed-sample designs, not prospective classifier validation.

For the diagnostic state partition, 45 true carrier confirmations among MECOM-positive HSC-like cells and 39 among MECOM-undetected monocyte-like cells would guarantee a within-carrier detection gap just over 10 percentage points; no such new confirmations were performed. Genotyping success rates and errors determine how many attempts are required. The proposed 45/39 allocation gives a lower gap of 10.040 percentage points and loses the strict 10-point guarantee after a single erroneous confirmation in either stratum. With an adversarial budget of at most one, two or five erroneous positive confirmations, the minimum positive-call totals for the strict 10-point bound increase from 84 to 85, 86 and 90, respectively (Supplementary Information). False negatives change the probability and number of attempts required to obtain the confirmations; they do not invalidate a bound conditioned on correctly confirmed positives. The same holds for heterogeneous sensitivity or correlated failures provided the positive-error budget is valid. An empirical assay calibration and a fixed prospective state partition are needed before applying these counts as a sampling plan. The theorem concerns the indexed finite sample, not a population-wide clinical confidence interval. The verification burden is small at later timepoints partly because the informative state strata are small; it is not evidence of a larger biologically generalizable effect.

An independent calculation using standard linear-fractional optimization (Charnes–Cooper transformation and SciPy HiGHS linear programming) independently reproduced the discrete enumeration at all 14,726 allocations (maximum absolute discrepancy 1.249 × 10^−16^). The strict >0, >5 and >10-point confirmation minima are 67, 75 and 84. The optimal 10-point allocations are 44:40, 45:39 and 46:38. This is an algorithmic cross-check, not independent clinical validation. A fixed state classifier and calibrated junction assay must precede prospective allocation. Optimal transport and branching-process approaches address complementary inference problems [46,47]; none supplies the unmeasured structural junction.

## Discussion

The recurrent involvement of *MECOM* in myeloid neoplasms is best understood at the level of the derivative chromosome rather than the diagnostic label alone. The structural census, transcript analyses and developmental measurements identify heterogeneity within their respective cohorts. Their juxtaposition defines a biological model, not a within-patient correlation across every layer: no shared patient identifier links derivative-resolved DNA, isoform-resolved RNA, perturbation response and single-cell rearrangement genotype across the complete study. Classical cytogenetics and sequence-resolved genomics are consequently complementary. The diagnostic call establishes a structural abnormality; the derivative, RNA products and cellular distribution define the biological questions that follow.

Three observations provide a physical foundation for this view. First, the two canonical rearrangements differ in FISH-inferred recipient regions, and the chromosome 7 association persists in the shared region categories. Molecular mapping independently demonstrates diverse intragenic and flanking configurations [10]. Second, the molecular positions span hundreds of kilobases, and a single narrow interval does not account for the diversity of observed derivatives. Third, the contrasting t(3;8) constructions place related donor regulatory sequences on different sides of the native promoters. The natural unit of mechanistic investigation is therefore the derivative chromosome: its regulatory cargo, junction orientation, promoter continuity, coding integrity and local chromatin organization. The normal-progenitor contact analysis adds an upstream constraint: the tested native enhancer–recipient pair does not exhibit exceptional same-distance contact at 40-kb resolution. Productive enhancer communication after rearrangement must be distinguished from proximity before rearrangement.

The architecture-specific form of chromosome 7 loss is especially revealing. Among loss-positive historical records, a segmental deletion is far more common in the selected t(3;12)/t(3;21) group than in the canonical group. Monosomy 7 changes the dosage of an entire chromosome, whereas segmental and derivative losses change a particular complement of genes and chromosomal structure. These are not interchangeable measures of cooperation. Canonical enhancer hijacking simultaneously perturbs GATA2 regulation, creating a plausible biological connection to a distinct dosage-selective landscape; fusion-associated disease and alternative enhancer configurations need not share that constraint. The present comparison identifies the difference in loss form, not its molecular cause. The aggregate clinical analysis further separates frequencies, specific lesion co-residence and chronological inference. A discordant specific deletion is not evidence that a rearranged clone has normal chromosome 7 dosage. Reconstructing these physical relationships is necessary to explain how the combined genomic states arise.

The molecular and cellular evidence gives a biological interpretation to the structural problem. The predominantly EVI1-only phenotype is not universal; native dual-positive, dual-negative and chimeric outcomes require source-specific assay definitions. The two-hairpin response and acute-degradation evidence reveal a transferable directional programme, but neither the effect amplitude nor cellular fate is invariant. A stronger early released-arm response can coexist with a different reported subsequent outcome. Our negative chromosome-7 accessibility/contact analyses do not prove the absence of cooperation; they motivate a distributed dosage or state-competence mechanism rather than a simple direct target pathway. Published CEBPA repression and enhancer dependence supply testable molecular anchors, not evidence that our observations identify a new causal interaction.

In AML328, developmental assignment excluding MECOM, the response programme and chromosome 7 preserves the primitive–monocytic detection gradient, and the independently assigned monocytes carrying concordant RNA-allele signals remain monocytic across feature sets. Some erythroid assignments are less stable. The mutation evidence and *MECOM* RNA detection differ in individual cells, but the mutation tracers are not the patient-specific MECOM derivative. Published differentiation studies [13] and paired structural/single-cell studies [48] show why the proposed same-cell junction observation is biologically meaningful. These findings locate a mature cellular compartment in which direct rearrangement genotyping would distinguish malignant differentiation from altered clone composition. The finite-census calculation identifies the confirmations sufficient to rule out carrier-composition alone as an explanation of a detection gap for a fixed cell-state partition. It separates a planned genotype observation from an already acquired one and, even with successful DNA linkage, cannot by itself distinguish transcription from state-dependent capture.

Pachinko [14] supplies a complementary language for the evolutionary problem. A chromosome rearrangement may change the probability of successful establishment, the number of surviving descendants, or the developmental state those descendants occupy. Changes in observed cell counts do not alone distinguish these mechanisms. The question about a founder therefore requires different measurements from the question about a retained descendant. We use the disease-specific finite-census design rather than reproduce the already-posted generic mathematical results as new findings. This also connects diagnostic observability to clonal biology: an assay can faithfully report its target while leaving the clinically relevant distinction unresolved.

Together, these findings motivate a structural–regulatory convergence model. The structural, transcript, perturbation and cellular datasets resolve complementary properties across different cohorts; they do not establish a joint patient-level causal trajectory. Different chromosomal routes can construct a recipient locus capable of oncogenic regulation while preserving distinct RNA products and dosage contexts. Regulatory activity influences differentiation, and clonal establishment, persistence and detection shape the clinical spectrum. The model explains why a single assay cannot recover every clinically relevant dimension. Its strongest discriminating experiments are derivative-phased isoform measurement, direct patient-specific junction detection within developmental states and matched perturbation across structurally defined backgrounds. These are distinct tests of a shared biological hypothesis.

## Conclusion

MECOM-rearranged myeloid neoplasms exhibit structural diversity and partial functional convergence. The distribution of breakpoint regions, the physical form of chromosome 7 loss and the diversity of native and chimeric transcripts reveal distinct properties obscured by a shared diagnostic designation. A structural diagnosis, a measured transcriptional state and a clonal relationship answer complementary clinical and biological questions. Resolving these properties in the same derivative and the same cell provides a route to a more precise understanding of disease biology.

## Data Availability

All data produced in the present study are available upon reasonable request to the authors

## Data and code availability

Public data sources include the Mitelman Database [18]; GEO GSE116256, GSE286032, GSE284558, GSE285803, GSE284556, GSE284553, GSE85712, GSE187356, GSE231485 and GSE121740; diagnostic SRA SRR8521664; CloneTracer (doi:10.6084/m9.figshare.20291628.v2); and MutaSeq (doi:10.6084/m9.figshare.12382685.v1). The Supplementary Information provides analytical definitions, numerical results and source inventories. Individual clinical records and patient identifiers from the 97-case series are not publicly available. Additional aggregate or appropriately deidentified derived information may be considered upon reasonable request, subject to applicable institutional approval and data-use restrictions. Controlled-access datasets remain subject to their original access requirements. The previously posted mathematical study is cited separately [14].

## References

1. Gröschel S, Sanders MA, Hoogenboezem R, et al. A single oncogenic enhancer rearrangement causes concomitant EVI1 and GATA2 deregulation in leukemia. Cell 2014;157:369–81. doi:10.1016/j.cell.2014.02.019.

2. Yamazaki H, Suzuki M, Otsuki A, et al. A remote GATA2 hematopoietic enhancer drives leukemogenesis in inv(3)(q21;q26) by activating EVI1 expression. Cancer Cell. 2014;25:415–427. doi:10.1016/j.ccr.2014.02.008.

3. Khoury JD, Solary E, Abla O, et al. The 5th edition of the World Health Organization Classification of Haematolymphoid Tumours: myeloid and histiocytic/dendritic neoplasms. Leukemia 2022;36:1703–19. doi:10.1038/s41375-022-01613-1.

4. Arber DA, Orazi A, Hasserjian RP, et al. International Consensus Classification of myeloid neoplasms and acute leukemias. Blood 2022;140:1200–28. doi:10.1182/blood.2022015850.

5. Döhner H, Wei AH, Appelbaum FR, et al. Diagnosis and management of AML in adults: 2022 recommendations from an international expert panel on behalf of the ELN. Blood. 2022;140:1345–1377. doi:10.1182/blood.2022016867.

6. Bruford EA, et al. HUGO Gene Nomenclature Committee (HGNC) recommendations for the designation of gene fusions. Leukemia. 2021;35:3040–3043. doi:10.1038/s41375-021-01436-6.

7. ISCN 2024: Summary of revisions and new nomenclature. Cytogenet Genome Res. 2025;165:1–8. PMID:40159394. https://pubmed.ncbi.nlm.nih.gov/40159394/.

8. Wang JC, Oo E, Enriquez E, Livingston N. Structural complexity and mechanistic diversity of MECOM rearrangements in myeloid neoplasms. Pathology. 2026;58:697–706. doi:10.1016/j.pathol.2026.06.004.

9. Salcedo-Porras N, AlBulushi F, Parlow JNC, et al. Optical genome mapping refines diagnosis of high-grade myeloid neoplasms through detection of MECOM rearrangements cryptic to conventional karyotype. Am J Clin Pathol 2026;166:aqag087. doi:10.1093/ajcp/aqag087.

10. Wei Q, Jen WY, Medeiros LJ, et al. Highly diverse MECOM rearrangements uncovered by optical genome mapping and the clinicopathologic features of MECOM-rearranged myeloid neoplasms. Haematologica. Published online 24 September 2026. doi:10.3324/haematol.2026.301338.

11. Ottema S, Mulet-Lazaro R, Beverloo HB, et al. Atypical 3q26/MECOM rearrangements genocopy inv(3)/t(3;3) in acute myeloid leukemia. Blood 2020;136:224–34. doi:10.1182/blood.2019003701.

12. Ottema S, Mulet-Lazaro R, Erpelinck-Verschueren C, et al. The leukemic oncogene EVI1 hijacks a MYC super-enhancer by CTCF-facilitated loops. Nat Commun. 2021;12:5679. doi:10.1038/s41467-021-25862-3.

13. Smeenk L, et al. Selective requirement of MYB for oncogenic hyperactivation of a translocated enhancer in leukemia. Cancer Discov. 2021;11:2868–2883. doi:10.1158/2159-8290.CD-20-1793.

14. Wang S. Pachinko: Inferring founder-level outcomes of biological interventions from aggregate counts. arXiv:2611.39213 (2026). https://arxiv.org/abs/2611.39213.

15. Tang Z, Tang G, Hu S, et al. Data on MECOM rearrangement-driven chromosomal aberrations in myeloid malignancies. Data Brief. 2019;24:104025. doi:10.1016/j.dib.2019.104025.

16. Subramanian S, et al. Genome-wide transcription factor–binding maps reveal cell-specific changes in the regulatory architecture of human HSPCs. Blood. 2023;142(17):1448–1462. doi:10.1182/blood.2023021120. GEO: GSE231485.

17. Gothe HJ, et al. Spatial chromosome folding and active transcription drive DNA fragility and formation of oncogenic MLL translocations. Mol Cell. 2019;75(2):267–283.e12. doi:10.1016/j.molcel.2019.05.015. GEO: GSE121740.

18. Mitelman Database of Chromosome Aberrations and Gene Fusions in Cancer. https://mitelmandatabase.isb-cgc.org/.

19. The MEASURE Genome Atlas: acute myeloid leukemia at diagnosis and complete remission. Blood 2025;146(Suppl 1):455. https://ashpublications.org/blood/article/146/Supplement%201/455/555657/The-MEASURE-Genome-Atlas-Acute-Myeloid-Leukemia-at.

20. Nakamura M, et al. Modelling and drug targeting of a myeloid neoplasm with atypical 3q26/MECOM rearrangement using patient-specific iPSCs. Br J Haematol. 2024;205:1430–1443. doi:10.1111/bjh.19720.

21. Peeters P, et al. Fusion of ETV6 to MDS1/EVI1 as a result of t(3;12)(q26;p13) in myeloproliferative disorders. Cancer Res. 1997. PMID:9044825.

22. Mitani K, Ogawa S, Tanaka T, et al. Generation of the AML1-EVI-1 fusion gene in the t(3;21)(q26;q22) causes blastic crisis in chronic myelocytic leukemia. EMBO J. 1994;13:504–510. doi:10.1002/j.1460-2075.1994.tb06288.x.

23. Yamamoto K, Yakushijin K, Ichikawa H, et al. Coexpression of ETV6/MDS1/EVI1 and ETV6/EVI1 fusion transcripts in acute myeloid leukemia with t(3;12)(q26.2;p13) and thrombocytosis. 2019. PMID:30526151.

24. Grasedieck S, Cabantog A, MacPhee L, et al. The retinoic acid receptor co-factor NRIP1 is uniquely upregulated and represents a therapeutic target in acute myeloid leukemia with chromosome 3q rearrangements. Haematologica. 2022;107:1758–1772. doi:10.3324/haematol.2020.276048.

25. Voss et al. Clinical experience of using integrated whole genome and transcriptome sequencing as a framework for pediatric and adolescent acute myeloid leukemia diagnosis and risk assessment. Leukemia. 2025. doi:10.1038/s41375-025-02774-5.

26. Sollier E, Riedel A, Toprak UH, et al. Enhancer hijacking discovery in acute myeloid leukemia by Pyjacker identifies MNX1 activation via deletion 7q. Blood Cancer Discov. 2025;6:343–363. doi:10.1158/2643-3230.BCD-24-0278.

27. Jin Y, Xu ZJ, Lv CR, et al. A rare cytogenetically cryptic MECOM rearrangement in a patient with myelodysplastic neoplasm and SF3B1 mutation identified by RNA sequencing: a case report. Front Oncol. 2026;16:1742267. doi:10.3389/fonc.2026.1742267.

28. Trubia M, et al. Characterization of a recurrent translocation t(2;3)(p15-22;q26) occurring in acute myeloid leukaemia. Leukemia. 2006. PMID:16619048.

29. De Weer A, et al. EVI1 overexpression in t(3;17) positive myeloid malignancies results from juxtaposition of EVI1 to the MSI2 locus at 17q22. Haematologica. 2008. PMID:18815193.

30. Yu K, Dillon LW, Tettero JM, et al. Genomics of acute myeloid leukemia at diagnosis and remission. Nat Commun. 2026;17:12237. doi:10.1038/s41467-026-79144-x.

31. Tang Z, Tang G, Hu S, et al. Deciphering the complexities of MECOM rearrangement-driven chromosomal aberrations. Cancer Genet. 2019;233–234:21–31. doi:10.1016/j.cancergen.2019.03.002.

32. Gao J, Gurbuxani S, Zak T, et al. Comparison of myeloid neoplasms with nonclassic 3q26.2/MECOM versus classic inv(3)/t(3;3) rearrangements reveals diverse clinicopathologic features, genetic profiles, and molecular mechanisms of MECOM activation. Genes Chromosomes Cancer. 2022;61:71–80. doi:10.1002/gcc.23004.

33. Eckfeld C, Stengel A, Huber S, et al. Subclonal MECOM rearrangements in myeloid neoplasms: enriched for TP53 mutations and adverse outcome. Leukemia. 2026;40:2067–2070. doi:10.1038/s41375-026-03057-3.

34. National Center for Biotechnology Information. MECOM MDS1 and EVI1 complex locus (Homo sapiens). Gene ID 2122; GRCh38.p14, NC_000003.12. https://www.ncbi.nlm.nih.gov/gene/2122. Accessed 8 December 2026.

35. Pastoors D, Havermans M, Mulet-Lazaro R, et al. MECOM is a master repressor of myeloid differentiation through dose control of CEBPA in acute myeloid leukemia. Blood. 2025;146:3098–3105. doi:10.1182/blood.2025028914.

36. Fleming TJ, et al. CEBPA repression by MECOM blocks differentiation to drive aggressive leukemias. Blood. 2025;146:3019–3035. doi:10.1182/blood.2025028954.

37. Pastoors D, et al. Oncogene EVI1 drives acute myeloid leukemia via a targetable interaction with CTBP2. Sci Adv. 2024;10:eadk9076. doi:10.1126/sciadv.adk9076.

38. Tanaka A, et al. Aberrant EVI1 splicing contributes to EVI1-rearranged leukemia. Blood. 2022;140:875–888. doi:10.1182/blood.2021015325.

39. Westover T, Walsh MP, Abdelhamed S, et al. Genomic landscape and clonal architecture in pediatric myeloid neoplasms with chromosome 7 deletions. Blood Neoplasia 2025;2:100093.

40. Eisfeld AK, Kohlschmidt J, Schwind S, et al. Mutational landscape and gene-expression patterns in adult acute myeloid leukemias with monosomy 7 as a sole abnormality. Cancer Res 2017;77:207–18.

41. Jotte MRM, Stoddart A, Martinez TC, et al. Multiplex gene editing models of del(7q) reveal combined CUX1 and EZH2 loss drives clonal expansion and drug resistance. Blood Neoplasia. 2025;2(2):100083. doi:10.1016/j.bneo.2025.100083.

42. Eldfors S, Saad J, Ikonen N, et al. Monosomy 7/del(7q) cause sensitivity to inhibitors of nicotinamide phosphoribosyltransferase in acute myeloid leukemia. Blood Adv. 2024;8(7):1621–1633. doi:10.1182/bloodadvances.2023010435.

43. van Galen P, Hovestadt V, Wadsworth MH II, et al. Single-Cell RNA-Seq Reveals AML Hierarchies Relevant to Disease Progression and Immunity. Cell. 2019;176:1265–1281.e24. doi:10.1016/j.cell.2019.01.031.

44. Beneyto-Calabuig et al. Clonally resolved single-cell multi-omics identifies routes of cellular differentiation in acute myeloid leukemia. Cell Stem Cell (2023). doi:10.1016/j.stem.2023.04.001.

45. Velten et al. Identification of leukemic and pre-leukemic stem cells by clonal tracking from single-cell transcriptomics. Nature Communications (2021). doi:10.1038/s41467-021-21650-1.

46. Schiebinger G et al. Optimal-Transport Analysis of Single-Cell Gene Expression Identifies Developmental Trajectories in Reprogramming. Cell 176, 928–943 (2019). doi:10.1016/j.cell.2019.01.006.

47. Athreya KB, Ney PE. Branching Processes. Springer (1972).

48. Leppä A-M, Grimes K, Jeong H, et al. Single-cell multiomics analysis reveals dynamic clonal evolution and targetable phenotypes in acute myeloid leukemia with complex karyotype. Nature Genetics (2024). doi:10.1038/s41588-024-01999-x. PMID:39587361.

49. Strassen V. The existence of probability measures with given marginals. Ann Math Statist 36, 423–439 (1965).

50. Tzeng WG. A polynomial-time algorithm for the equivalence of probabilistic automata. SIAM J Comput 21, 216–227 (1992).

51. Cheon H et al. Cyton2 lineage data and model. Front Bioinform (2021). doi:10.3389/fbinf.2021.723337. Deposited code/data: hodgkinlab/cyton2-paper.

52. Donada A et al. Clonal memory of cell division in humans diverges between healthy haematopoiesis and acute myeloid leukaemia. Nat Commun (2026). doi:10.1038/s41467-026-75250-y; Zenodo 19706438.

53. Chakrabarti S et al. Hidden heterogeneity and circadian-controlled cell fate inferred from single cell lineages. Nat Commun (2018). doi:10.1038/s41467-018-07788-5.

54. Lugthart S, Gröschel S, Beverloo HB, et al. Clinical, molecular, and prognostic significance of WHO type inv(3)(q21q26.2)/t(3;3)(q21;q26.2) and various other 3q abnormalities in acute myeloid leukemia. J Clin Oncol 2010;28:3890–8. doi:10.1200/JCO.2010.29.2771.

55. Richard-Carpentier G, Rausch CR, Sasaki K, et al. Characteristics and clinical outcomes of patients with acute myeloid leukemia with inv(3)(q21q26.2) or t(3;3)(q21;q26.2). Haematologica. 2023;108:2331–2342. doi:10.3324/haematol.2022.282030.

56. Sinanidis I, Tsakiroglou P, Dubner B, et al. Serine auxotrophy is a targetable vulnerability driven by PSAT1 suppression in AML. Leukemia. Published online 23 October 2026. doi:10.1038/s41375-026-03176-x.

57. Kingman JFC. Poisson Processes. Oxford University Press (1993).

58. Obeng EA, Chappell RJ, Seiler M, et al. Physiologic expression of Sf3b1(K700E) causes impaired erythropoiesis, aberrant splicing, and sensitivity to therapeutic spliceosome modulation. Cancer Cell 2016;30:404–417. doi:10.1016/j.ccell.2016.08.006.

59. Cancer Genome Atlas Research Network. Genomic and epigenomic landscapes of adult de novo acute myeloid leukemia. N Engl J Med. 2013;368:2059–2074. doi:10.1056/NEJMoa1301689.

