## Supplement for "From a call to a claim: structural and functional resolution of *MECOM*-rearranged myeloid neoplasms"

Shuoshuo Wang: ORCID 0000-0002-8216-6164
Jia-Chi Wang: ORCID 0000-0002-1095-1091
Correspondence: wangshuo@broadinstitute.org; jwang62@bidmc.harvard.edu


#### Contents



| | | |
|---|---|---|
| **1** | **Overview** | **3** |
| **2** | **Literature and cytogenetic landscape** | **3** |
| 2.1 | Published case classifications | 3 |
| 2.2 | Historical cytogenetic investigations | 3 |
| 2.3 | Architecture-conditioned chromosome 7 loss in the historical and clinical comparisons | 4 |
| 2.4 | Aggregate breakpoint comparisons and sensitivity to unresolved record identity | 4 |
| 2.5 | Normal-progenitor chromatin contact test | 5 |
| 2.6 | Normal hematopoietic DNA-break landscape | 5 |
| 2.7 | Published clinical and genomic studies | 5 |
| 2.8 | Linked structural and transcript observations | 7 |
| **3** | **Structural, molecular and cellular analyses** | **8** |
| 3.1 | Detailed source methods and robustness analyses | 8 |
| 3.2 | Molecular and cross-layer validation details | 21 |
| 3.3 | Paired-assay sensitivity | 24 |
| 3.4 | Reproducibility of numerical results | 24 |
| 3.5 | Historical canonical rearrangements and monosomy 7 | 24 |
| 3.6 | Additional molecular and cellular figures | 25 |
| 3.7 | Supplementary Fig. 3: Reference EVI1 domains and peptide models | 25 |
| **4** | **Part III. Extended empirical results and measurement robustness** | **25** |
| 4.1 | Structural source inventory | 25 |
| 4.2 | Transcript calls | 25 |
| 4.3 | Perturbation transfer | 26 |
| 4.4 | Single-cell measurement | 27 |
| 4.5 | External AML | 28 |
| 4.6 | Regulatory composition | 28 |
| 4.7 | Verification design | 28 |
| 4.8 | Additional sensitivity analyses | 28 |
| 4.9 | Paired-assay regression and resampling | 28 |
| 4.10 | Positional-resolution sensitivity and heterogeneous transcript calls | 28 |
| 4.11 | Confirmation errors and attempts | 29 |
| 4.12 | Independent lineage sensitivity and evidence linkage | 29 |
| 4.13 | Cohort relationships | 29 |
| 4.14 | Lineage reassignment and confirmation requirements | 30 |
| 4.15 | Additional paired-assay sensitivity and molecular calibration | 30 |
| 4.16 | Molecular recognition extension | 30 |
| 4.17 | Historical structural interval evaluation | 32 |
| **5** | **Mathematical foundations and measurement design** | **32** |
| 5.1 | Biological problem and mathematical framework | 32 |
| 5.2 | From chromosome history to the observation law | 34 |
| 5.3 | Recurrence, establishment and sampling | 35 |
| 5.4 | The founder outcome law | 37 |
| 5.5 | From measured founder patterns to constrained redirection | 38 |
| 5.6 | Latent competence and challenge design | 40 |
| 5.7 | A direct finite-cell bridge to cytogenomics | 40 |
| 5.8 | Empirical stress tests of the mathematical assumptions | 41 |
| 5.9 | What the mathematics establishes, and what remains open | 43 |
| 5.10 | Task-dependent genomic measurement | 43 |

5.11 Error-aware finite-census verification and practical feasibility . . . . . 44
5.12 Sensitivity of inference to response, state partition and verification . . . . . 45

### 1 | Overview

Abbreviations: AML, acute myeloid leukemia; MDS, myelodysplastic syndrome or neoplasm as reported; MPN, myeloproliferative neoplasm; CML, chronic myeloid leukemia; FISH, fluorescence in situ hybridization; OGM, optical genome mapping; WGS, whole-genome sequencing; WTS, whole-transcriptome sequencing; LOH, loss of heterozygosity; UMI, unique molecular identifier; HSC, hematopoietic stem cell; M173, the predefined 173-gene perturbation response set. D0, D29, D113 and D171 denote the deposited sampling days for AML328.

Part I describes the literature and cytogenetic inventories. Part II presents structural, transcript and molecular analyses, including negative results. Part III presents additional empirical and measurement-sensitivity analyses. Part IV provides the mathematical derivations and the proposed genotype-verification design. The previously reported founder-outcome framework is cited separately [14]. Source records are counted according to their original units, without assuming that publications contain distinct patients.

### 2 | Literature and cytogenetic landscape

#### 2.1 | Published case classifications

The table gives historical classifications, not independent clinical confirmation. CN/LOH denotes copy number or loss of heterozygosity. The Wang 12 are a nested subset of 97; Hu 2018 is a source-patient registry lacking patient-to-event assignment. All 132 records had unassessed cross-source duplication. The historical classifications and subsequent source-specific qualifications are kept separate. No source-negative record is upgraded on the basis of RNA alone.

**Supplementary Table 1:** Historical source classes by publication

| Source | Confirmed | CN/LOH | Germline | Germline+LOH | No event | Probable | Unknown | Total |
|---|---:|---:|---:|---:|---:|---:|---:|---:|
| Hu 2017 | 15 | 0 | 0 | 0 | 0 | 0 | 0 | 15 |
| Hu 2018 (unmapped) | 12 | 0 | 0 | 0 | 0 | 0 | 0 | 12 |
| Jin 2026 | 1 | 0 | 0 | 0 | 0 | 0 | 0 | 1 |
| Lee 2022 | 3 | 0 | 0 | 0 | 0 | 1 | 0 | 4 |
| Mikkilineni 2025 | 2 | 0 | 0 | 0 | 0 | 0 | 0 | 2 |
| Atypical enhancer study [11] | 25 | 4 | 0 | 0 | 3 | 0 | 1 | 33 |
| Salcedo-Porras 2026 | 12 | 0 | 0 | 0 | 0 | 0 | 0 | 12 |
| Tang 2019 (t(3;8)) | 18 | 0 | 0 | 0 | 1 | 0 | 1 | 20 |
| Valkama 2025 | 4 | 1 | 0 | 0 | 10 | 0 | 0 | 15 |
| Venugopal 2024 | 0 | 0 | 3 | 3 | 0 | 0 | 0 | 6 |
| Wang 2026 (aggregate nested subset) | 12 | 0 | 0 | 0 | 0 | 0 | 0 | 12 |

#### 2.2 | Historical cytogenetic investigations

The high-sensitivity Mitelman screen identified 1,886 investigations, 1,835 within-reference case aliases, 678 references, 2,421 reported clone texts and 2,032 event links. Cytogenetic candidates and unresolved configurations were retained without assigning molecular confirmation. The 813 canonical investigations were selected by a distinct eligibility criterion.

**Supplementary Table 2:** Structural route by historical disease family

| Disease | Canonical | Atypical | Other / unresolved | Total |
|---|---:|---:|---:|---:|
| Ambiguous or special category | 13 | 4 | 3 | 20 |
| AML | 655 | 376 | 153 | 1184 |
| CML | 75 | 123 | 16 | 214 |
| MDS | 82 | 98 | 23 | 203 |
| MDS/MPN | 16 | 13 | 2 | 31 |
| MPN | 8 | 9 | 2 | 19 |
| Other nonmyeloid | 18 | 57 | 140 | 215 |

Clone-level text attribution identified 525 explicit co-reports of selected 3q26 and exact monosomy 7, 55 compatible with inheritance through an idem designation, two in different clone texts with unresolved relationships, and 1,304 without an explicit monosomy 7 token in the selected clone text. These classifications describe reported cytogenetic clones, not independently measured genotypes.

#### 2.3 | Architecture-conditioned chromosome 7 loss in the historical and clinical comparisons

The analysis used five Mitelman exports. Grouping by rearrangement class and publication–case key yielded 442 records from 118 publications: 247 inv(3), 109 t(3;3), 44 t(3;12) and 42 t(3;21). Exact monosomy 7 and del(7) were mutually exclusive in this table. The selected noncanonical comparison does not encompass all MECOM-associated translocations. The karyotype designations identify reported chromosome loss, not molecularly mapped copy-number intervals.

**Supplementary Table 3:** Selected historical AML case keys and chromosome 7 loss form.

| Architecture class | Keys | Exact −7 | del(7) | Either token |
| --- | ---: | ---: | ---: | ---: |
| Canonical inv(3)/t(3;3) | 356 | 200 | 9 | 209 |
| Selected t(3;12)/t(3;21) | 86 | 14 | 11 | 25 |

Among positive keys, the deletion-versus-monosomy odds ratio is 0.05727 (95% confidence interval 0.02036–0.16111; two-sided Fisher $P=1.9162\times10^{-7}$). The strict loss contrast is 3.4691 (95% confidence interval 2.0811–5.7830; $P=1.0214\times10^{-6}$). The adjusted generalized estimating equation for the canonical indicator, with year and publication clustering, gives odds ratio 3.4812 (1.6469–7.3588; $P=0.001090$). The corresponding unadjusted odds ratios after removal of the largest publication, removal of the three largest publications and restriction to single-segment records are 2.6130, 2.2876 and 3.0541. The exact original bootstrap implementation had a problematic replicate summary; its interval is not used here. The source table and calculations are kept separately from the broader 813-investigation comparison. No pan-AML structural-burden result enters this analysis.

**Supplementary Table 4:** Clinical aggregate comparison of reported chromosome 7 loss (96 evaluable cases of the 97-case source cohort).

| Architecture | Loss | Evaluable cases |
| --- | ---: | ---: |
| inv(3) / pericentric inv(3) | 14 | 39 |
| t(3;3) | 7 | 8 |
| t(3;21) | 2 | 15 |
| Other / complex | 20 | 34 |

The clone-level classification of eight t(3;3) observations is reported only in aggregate: four explicitly concordant for the reported lesion, one discordant for the specific founding deletion, two unresolved and one endpoint-negative. Discordance for the specific deletion does not imply normal dosage of chromosome 7.

#### 2.4 | Aggregate breakpoint comparisons and sensitivity to unresolved record identity

The original curated clinical table and the September analytical table contained 97 entries each, with complete agreement in recorded architecture and FISH region. The mutually exclusive source annotations are summarized in Fig. 2. The strict inv(3) versus t(3;3) comparisons were 23/37 versus 0/8 for centromeric-to-3′ localization and 4/37 versus 5/8 for exclusive 5′ localization (Fisher $P = 0.001483$ and $0.004425$; Holm-adjusted $P = 0.002967$ and $0.004425$). Mixed annotations occurred in 3/12 complex and 1/85 noncomplex cases ($P = 0.005540$). The conservative chromosome 7 loss indicator (explicit whole-chromosome loss or del(7q)/7q-loss, excluding other-only abnormalities) was positive in 43/97 entries; architecture-group counts were 13/39 inversions including pericentric inversions, 7/8 t(3;3), 2/15 t(3;21) and 21/35 other or complex. This indicator is separate from the earlier adjudicated 96-case loss endpoint summarized above.

For the breakpoint-conditioned comparison, let $X_j$ denote the number of chromosome 7-positive t(3;3) entries in shared FISH region $j$ (3′ or 5′), with stratum size $N_j$, total positive entries $K_j$ and t(3;3) entries $n_j$. Conditional on these margins under independence, $X_j \sim \mathrm{Hypergeom}(N_j, K_j, n_j)$. The exact distribution of $X_1 + X_2$ is the convolution of the two probability mass functions. Summing probabilities no larger than the observed mass gave a two-sided $P = 0.016414$. There were 21 evaluable entries in the two shared categories, with 7/8 translocations and 3/13 inversions positive. The exploratory comparison conditions on the recorded region, not the underlying nucleotide junction. The small strata are not released as individual records.

The publication–case-key table contains no verified cross-publication patient crosswalk. Rather than assume an arbitrary duplicate fraction or a nondifferential duplication mechanism, we enumerated selective removal from the two cells that support each observed odds-ratio direction. For the strict loss comparison, 44 record removals are sufficient to bring the odds ratio to unity or below (all from the 61 selected noncanonical loss-negative keys); no smaller removal achieves this. For deletion versus monosomy among loss-positive keys, removing all 11 selected noncanonical deletion records eliminates that comparison cell. If all four cells must remain positive, at least 84 selectively removed records are needed to bring the odds ratio to unity or higher (74 canonical monosomy records and ten noncanonical deletion records). The empty-cell scenario is a loss of estimability, not a finite reversal. These are worst-case combinatorial sensitivities, not estimated duplicate counts, corrected odds ratios or a claim of robustness to 30% correlated duplication. The analysis preserves the native clinical and historical denominators separately.

#### 2.5 | Normal-progenitor chromatin contact test

The deposited GSE231485 Hi-C matrices [16] provide a test upstream of rearrangement ascertainment. At 40-kb resolution, the previously specified intervals chr3:128,603,426–128,604,425 and chr3:169,381,156–169,381,656 (GRCh38; source interval convention retained) are separated by 1,019 bins. The comparison includes all 3,939 eligible chromosome 3 bin pairs at that separation; missing sparse entries are imputed as zero recorded contacts. The observed contact and empirical upper-tail probability are listed below. No alternate anchor, resolution or state was selected after the result was known.

**Supplementary Table 5:** Fixed-pair Hi-C comparison in normal hematopoietic progenitors.

| Fraction | Observed contact | Nonzero null pairs | Upper-tail P |
| --- | ---: | ---: | ---: |
| Stem / multipotent progenitor | 0 | 1188 | 1.000 |
| Common myeloid progenitor | 0 | 1156 | 1.000 |
| Granulocyte–monocyte progenitor | 1 | 1454 | 0.3693 |
| Megakaryocyte–erythroid progenitor | 0 | 1098 | 1.000 |

The target pair is not exceptional at this resolution. Sparse-matrix nondetection does not establish absence of physical contact; the result addresses a particular fixed-pair model, not the full three-dimensional formation landscape. Separate early formation and later survival measurements would distinguish contact-associated generation from selection for productive derivatives.

#### 2.6 | Normal hematopoietic DNA-break landscape

The BLISS analysis used deposited profiles of primary human CD34-positive bone marrow cells (GSE121740 [17]). The comparison used 99 complete 2-Mb chromosome 3 bins (GRCh37), including chr3:168–170 Mb. One vehicle and two etoposide profiles were analyzed; the second deposited vehicle profile was not included. The results summarize position counts and do not estimate between-donor uncertainty.

**Supplementary Table 6:** Recorded break positions in primary CD34-positive bone marrow cells.

| Sample | Chr 3 positions | 168–170 Mb | Rank / 99 |
| --- | ---: | ---: | ---: |
| GSM3687236 (vehicle) | 93,984 | 1,022 | 35 |
| GSM3687237 (etoposide) | 1,849,778 | 20,740 | 30 |
| GSM3687239 (etoposide) | 2,015,658 | 21,957 | 37 |

Relative to the vehicle profile, the two local increases are 20.29 and 21.48, and the chromosome-wide increases are 19.68 and 21.45. Their ratios are 1.03 and 1.00, respectively. This comparison does not support a regionally exceptional response to etoposide at the tested resolution. It does not measure the rate of successful rearrangement formation, the orientation of repaired junctions or the subsequent survival of cells bearing those junctions.

#### 2.7 | Published clinical and genomic studies

The literature inventory includes 48 sources. Reports from the MD Anderson and Munich Leukemia Laboratory series may share patients; the Tang Cancer Genetics and Data in Brief papers describe the same 129-case series. Cohorts, nested subsets, and reference cell lines are therefore tabulated separately.

**Supplementary Table 7:** Literature and data resources (reported denominators; overlapping series are not summed)

| No. | Source | Study denominator | MECOM scope |
| --- | --- | --- | --- |
| 1 | Salcedo-Porras et al., AJCP (source) | 252 HGMN, 224 AML | 12 *MECOM*-rearranged cases |
| 2 | Balducci et al., Blood Cancer Journal (source) | 68 successful OGM analyses | 3 MECOM-associated patients UPN87/122/134 |
| 3 | Gerding et al., International Journal of Cancer (source) | 27 AML/MDS cases | 2 MECOM coordinate observations recorded in the literature inventory |

**Supplementary Table 7:** Literature and data resources (reported denominators; overlapping series are not summed)

| No. | Source | Study denominator | MECOM scope |
| --- | --- | --- | --- |
| 4 | Neveling et al., American Journal of Human Genetics (source) | 52 hematologic genomes | 1 inv(3) coordinate in literature inventory |
| 5 | Soler et al., Cancers (source) | Routine acute leukemia cohort | 1 recorded in the literature inventory t(3;8) event |
| 6 | Levy et al., Blood Advances (source) | 100 AML in multicenter evaluation | Case 23 ETV6::MECOM recorded in the literature inventory |
| 7 | Torres-Hernández et al. (source) | 150 MDS/AML in referenced cohort | 2 records eligible in original analysis; 3 MECOM SV/CNV and 6 partner refinements not necessarily disjoint |
| 8 | Loghavi et al., AJH, MD Anderson AML (source) | 159 OGM-tested AML | 14 *MECOM* rearrangement overall; 7 OGM-only |
| 9 | Wei et al., Modern Pathology, MD Anderson MDS (source) | 236 OGM-tested MDS | 4 *MECOM* rearrangements detected only by OGM; total *MECOM* rearrangement undetermined |
| 10 | Mestre et al. (source) | Therapy-related myeloid and younger MDS | Exact *MECOM* rearrangement count unresolved |
| 11 | Institutional historical optical-mapping records | 12 records noted in historical analysis | Identity and overlap unresolved; not included in public patient-level data |
| 12 | Yu et al., MEASURE; supplementary S4 (source) | 992 SV/CNV S4 rows; 183 case IDs in original analysis | 7 MECOM-associated patients, 14 S4 events |
| 13 | Voss / St. Jude MECOM WGS disease-first cohort (source) | Pediatric AML series | 6 *MECOM* rearrangement WGS observations noted |
| 14 | Ottema et al., Blood atypical 3q26/MECOM (source) | ~33 source observations in historical inventory | 25 FISH-rearranged; 4 amplified; 2 unclear in one partial reconstruction |
| 15 | AML328 / GSE116256 MECOM state heterogeneity | AML328 sample | One reported case; state heterogeneity |
| 16 | Wang et al., Pathology, City of Hope (source) | 97 *MECOM*-rearranged cases | 97; 12 detailed complex cases |
| 17 | Tang et al., Cancer Genetics, MD Anderson (source) | 129 *MECOM*-rearranged cases | 129; architecture distribution previously reconstructed |
| 18 | Tang et al., Data in Brief companion | Same 129 cases as Tang 2019 | 0 additional patients by this companion alone |
| 19 | Tang et al., pericentric inv(3), Cancers (source) | 17 pericentric inv(3) cases | 17 MECOM-associated cases in previously reconstructed architecture table |
| 20 | Pericentric inv(3), 2023 (source identity unresolved) | 17 reported records | Potential overlap with another 17-case series |
| 21 | Gao et al., Genes Chromosomes Cancer (source) | Classic vs atypical comparison | MECOM atypical structural cohort |
| 22 | Ronaghy et al., t(3;12), Modern Pathology | t(3;12) series | MECOM/ETV6; chr7 associations |
| 23 | Hu et al., longitudinal MECOM MPN | 15 in previous inventory | 15 historical MECOM-associated observations |
| 24 | Hu et al., MECOM MDS/MPN | 12 in previous inventory | 12 historical MECOM-associated cases |
| 25 | Zhang et al., MDS/MPN | 12 reported records | MECOM-relevant MD Anderson lineage |
| 26 | Tang et al., t(3;8) subgroup within Tang129 | Subset; 20 source rows noted in past census | Contained within 129-case parent |
| 27 | Lugthart et al., JCO AML (source) | 6,515 AML parent cohort | ~146 in 3q comparison framework in original analysis |
| 28 | Richard-Carpentier et al. | 108 inv(3)/t(3;3) | 108 canonical cases |
| 29 | Halik et al., J Hematology Oncology (source) | 519 chromosome-7-abnormal AML | 27 inv(3)/t(3;3) in original analysis |

**Supplementary Table 7:** Literature and data resources (reported denominators; overlapping series are not summed)

| No. | Source | Study denominator | MECOM scope |
|---|---|---|---|
| 30 | Haferlach et al. large MLL series | 332 in prior external inventory | MECOM subset unspecified |
| 31 | Haferlach et al. cryptic 3q study | 27 in prior external inventory | MECOM/cryptic subset unresolved |
| 32 | Summerer et al. MLL genomic context | ~120 in prior external inventory | MECOM subgroup not reported separately in this analysis |
| 33 | Jen/Lee et al., MD Anderson lineage | 152 in the reported series | MECOM-relevant subset not independently enumerated |
| 34 | Valkama et al. | 15 observations noted historically | *MECOM* rearrangement versus copy-number abnormalities not identical |
| 35 | Mikkilineni et al., t(3;12) | 2 new primary cases + historical citations | 2 independently reported new cases in the reported series |
| 36 | Jin et al., cryptic MECOM | 1 case | 1 case in previous external inventory |
| 37 | Cashman et al., multi-clone AML | 1 reported case | One MECOM-containing AML case in previous inventory |
| 38 | Eckfeld et al., subclonal MECOM (source) | Subclonal MECOM cohort; exact denominator not recovered | Subclonal *MECOM* rearrangements |
| 39 | Zhao et al., MECOM breakapart FISH (source) | Diagnostic MECOM probe study | *MECOM* rearrangement diagnostic cases |
| 40 | Mitelman cancer chromosome-aberration database (source) | Database; 603 strata / 1,051 events in historical summary | inv(3), t(3;3), t(3;x), t(x;3), derivatives |
| 41 | Ottema et al., Nature Communications (source) | MECOM CTCF and MYC SE enhancer model | Mechanistic positive control |
| 42 | Gröschel et al., Cell (source) | Canonical 3q21q26 enhancer hijacking | MECOM enhancer relocation precedent |
| 43 | Yamazaki et al., Cancer Cell (source) | GATA2 enhancer relocation model | MECOM enhancer mechanism precedent |
| 44 | GSE286032 MECOM perturbation RNA (source) | 439 MECOM-responsive transcripts in original analysis | No coherent direct chromosome 7 transcriptional program |
| 45 | GSE188940 and HSPC epigenomic/BLISS/Hic tracks (source) | Normal HSPC mechanistic reference sources | Multiple distinct accession studies; not a patient MECOM case cohort |
| 46 | Structural observation inventory | 66 observation records, not patients | 17 previously eligible external OGM entries from three reported series |
| 47 | de Boer et al., Scientific Reports (source) | 18 bone marrow aspirates; ten followed-up OGM calls | BMA7: MECOM-involving inv(3) + adjacent 3q25.33 and 3q26.2 deletions |
| 48 | Leppä et al., Nature Genetics (source) | 8 primary CK-AML plus derived xenografts | HIAML85 and CK397 each have MECOM-associated chr3 rearrangements; OGM of primary HIAML85 vs CK397 PDX |

Contemporary clinical studies: the 330-case clinicopathologic series [10] (330 patients, 101 with OGM); Eckfeld et al. [33] (901 patients, 85 subclonal *MECOM* rearrangements); Salcedo-Porras et al. [9] (252 evaluated high-grade myeloid neoplasms, 12 identified *MECOM* rearrangements); clinical cytogenetic series [8] (97 structural cases). MEASURE final publication in December 2026 updates its preprint entry and is not a second cohort. Source citations are in the main bibliography. No one-to-one cross-study linkage is asserted.

#### 2.8 | Linked structural and transcript observations

All 33 atypical-study records matched the later qualitative structure–RNA abstraction. Two historical non-rearrangement classes have later resolved structural descriptions: HF-15 and TG-05. These are record-level conflicts, not definitive contradictions of biology. AJCP Case 8 is corrected from GATA2-associated to CDK6-associated on primary-source review; the DNA structural annotation does not establish an RNA fusion. The case-level overlay is retained separately from the immutable original source registry. The 78 secondary t(3;12) cases remain quarantined from individual counting. Unassessed duplication cannot be removed by counting unique row labels.

### 3 | Structural, molecular and cellular analyses

#### 3.1 | Detailed source methods and robustness analyses

*Structural positions, optical-mapping resolution and derivative topology*

We compared patient-linked breakpoint representation across short-read whole-genome sequencing, optical mapping and targeted long reads. OGM boundaries frequently represent labels or structural segment edges rather than nucleotide-equivalent junctions. The most informative comparison therefore retains reported precision, patient linkage, event class and native assembly before examining how often independent source series enter broadly similar MECOM neighborhoods.

The original source sequence analysis examined local GC content, repeats, tandem repeats and other structural-opportunity annotations. Across the historically assessed neighboring reference regions, gross GC fractions were comparable and no single simple repeated element explained the reported rearrangements. These observations motivate examination of full derivative topology—especially retained promoters, enhancer cargo and boundary elements—rather than attributing rearrangements to one reference-interval feature.

The independently characterized EVI1-proximal CTCF motif provides a functional candidate for derivative models. Source observations are not concentrated at a uniform short distance from this motif: among six MEASURE positions, only one is within 5 kb and two within 20 kb; OGM records likewise do not yield a compact short-radius cluster. The correct structural follow-up is oriented derivative reconstruction, not assigning every event to a single reference-coordinate anchor.

Structural-opportunity modeling depends on the assay’s chance of observing a breakpoint, label boundary or rearrangement. The original scans and their alternative opportunity distributions are retained as a historical technical example, rather than as a current test of a bounded MECOM domain. The active analyses use individual source coordinates, patient-level units and measurement-aware structural representations.

In one BMA7 case, long-read refinement changed the reported MECOM-side position by 5,476 bp relative to the OGM representation. This direct comparison illustrates why apparently precise reference positions from different assay technologies are not necessarily identical physical breakends. It motivates joint reporting of native coordinates, interval precision, event membership and the evidence supporting orientation.

The source-wide atlas is the appropriate substrate for a future derivative reconstruction. It describes 31 study–patient entries, 66 boundary records, and different amounts of resolution across WGS, OGM and targeted long reads. Coordinates must remain linked to their patients and events: multiple boundaries cannot be treated as additional independent chromosome rearrangements.

The predefined narrow-interval comparison did not establish preferential lesion formation. The following analyses retain assay-specific coordinate precision and event membership.

*Structural atlas, coordinate liftover and positional evidence*

Of 66 chromosome 3 boundary observations, 46 were reported in GRCh38, 19 in GRCh37 and one as a fractional source coordinate. Reciprocal liftover was reported for the 19 GRCh37 positions; the individual transformed values could not be independently reconciled from the available primary records. The main coordinate plot uses source-resolved positions rather than imputing these values.

Sample and study coverage

The numeric atlas spans 31 analyzed study–patient entries. By study group, these are: - 12 Salcedo-Porras OGM cases. - 7 MEASURE WGS patients. - 3 Balducci OGM patients. - 3 Torres-Hernández source patients. - 2 Gerding OGM case entries. - 1 de Boer/BMA7 patient. - 1 Neveling case entry. - 1 Soler case entry. - 1 Levy case entry.

Unresolved identifiers were retained where the original publication did not permit unambiguous patient assignment.

**Coordinate harmonization** The 19 GRCh37 positions were reported to have passed reciprocal UCSC chain mapping. They are not treated as independently verified nucleotide junctions.

**Additional optical-mapping observations** The published supplementary material identified three structurally relevant patients in Torres-Hernández et al.; two were included in the 17-patient comparison.

Patient #58: OGM t(7;3)(q21.2;q26.2)(92770587;168950005); chr3 breakpoint 168,950,005; retained as a putative MECOM-related event with evidence-layer separation because the case showed MECOM overexpression but negative MECOM FISH.

Patient #133: OGM t(3;12)(q26.2;p13.2)(169486367;11819702) and

t(16;3)(q24.1;q21.3)(85659098;128591142); two chr3 coordinates retained, one directly MECOM-side and one distal same-patient chr3 endpoint.

Patient #71: OGM inv(3)(q26.2q26.2)(169493790_169761331); both chr3 interval boundaries retained as unconfirmed locus-intersecting inversion boundaries.

These five Torres-derived boundaries increased the coordinate inventory from 61 to 66 rows. Importantly, they represent three source patients, not five new independent cases.

The nominal coordinate correspondences below motivate direct molecular comparison.

Nominal coordinate matches do not establish identical physical rearrangements.

Two main neighborhoods were identified:

GRCh38 169,052,490: Balducci UPN122 and Salcedo-Porras Case 01 share an exact nominal reported position.

GRCh38 169,165,150–151: Balducci UPN134, de Boer/BMA7, and Salcedo-Porras Case 05 cluster around the same nominal reference position. Specifically, Balducci UPN134 maps to 169,165,150; de Boer/BMA7 maps to 169,165,151; and Salcedo-Porras Case 05 is recorded as the original fractional reported coordinate 169,165,150.5.

These correspondences are deliberately labeled as nominal positional matches only. They do not establish patient identity, biological duplication, or physical junction equivalence.

**Comparison of optical mapping with targeted long reads** The BMA7 study is uniquely informative because it includes both OGM-reported structural boundaries and Cas9-directed long-read boundary refinement. The OGM and long-read coordinates for the BMA7 MECOM-side event are not identical; the long-read-refined position differs from the OGM-reported boundary by 5,476 bp. This observation strongly supports the atlas policy of preserving the distinction between reported structural coordinates and independently refined physical junction positions.

**MEASURE whole-genome sequencing** The MEASURE series includes seven patients contributing 22 chromosome 3 boundaries from 14 structural-event records. Primary translocation positions and other same-patient endpoints are distinguished.

**Interpretation of nominal coordinate matches** Two nominal positional neighborhoods are especially instructive: 169,052,490 (Balducci UPN122 and Salcedo-Porras Case 01) and 169,165,150–151 (Balducci UPN134, de Boer/BMA7, and Salcedo-Porras Case 05, the latter represented by a fractional reported coordinate). These matches justify explicit cross-study comparison, but do not establish that independent patients carry an identical physical junction. The BMA7 OGM/long-read positional offset demonstrates why the distinction matters. The discriminating structural endpoint is not just proximity on a reference chromosome; it is whether derivative structures that occupy related genomic neighborhoods preserve common regulatory-facing architectural features.

##### *Atypical transcript exceptions, case-prefix group tests and proxy prediction*

Crucially, the 33 cases are not a uniform prospective cohort. Their reported plus/minus transcript categories reflect source-specific assays; a negative means “not detected or classified as negative in that source,” not universal molecular absence. The qualitative phenotype is still useful because it is prespecified, retains exceptions and can be mapped against reported partners without retrospectively changing the definition.

Among the 22 source-described breakpoint-resolved atypical cases, 18 were $\Phi$-positive and four failed the phenotype; among eleven unresolved cases, eight were positive and three failed. A source-based two-sided Fisher comparison gives odds ratio 1.6875 and $P=0.661$; the current data do not establish that molecular resolution itself determines $\Phi$ frequency. This is valuable because a failure of mechanistic phenotyping cannot simply be attributed to the cases with missing structural detail. Two exceptions have EVI1 and MDS1-EVI1 co-expression despite reported structurally resolved partner configurations; two resolved exceptions lack detected expression of either measured transcript. Those are the high-information configurations for future case-level receiver-integrity analysis.

**Derivative architecture and RNA phenotype** A derivative-resolved analysis would encode source-verified donor-side regulatory identity, native orientation, MECOM-side breakend, reciprocal junction if available, element retention or truncation, fusion-producing or enhancer-hijacking class, and matched source $\Phi^*$ phenotype. “Partner reported” is not synonymous with enhancer donor directly proven by functional assay. Moreover, preserving a CTCF motif in the reference assembly does not demonstrate its retention on the derivative chromosome. The structural comparison identified an ASTRAL junction geometry in which an apparent local regulatory element could lie on a discarded fragment depending on breakend orientation. This makes topology a configuration-level measurement rather than an annotation pasted onto a reference position.

The appropriate prospective prediction is an out-of-sample structural-to-regulatory one: a prespecified model trained on source-verified configurations should better classify held-out $\Phi^*$ states (including the seven exceptions) than breakpoint position alone, partner chromosome label alone, or case-prefix group effects. No such prediction has yet been demonstrated by the current case table.

The coarse-feature prediction held out four case-prefix families within the atypical enhancer study [11]. The prevalence baseline had log loss 0.5413, compared with 0.5550 for coarse event/resolution and 0.5453 after addition of partner chromosome. An expanded encoding gave 0.5474. These tests do not constitute independent external validation; incomplete derivative topology limits structure-to-transcript prediction.

##### *Alternative regulatory mechanisms and negative results*

The functional-genomic analysis independently interrogated a proposed direct MECOM-to-chromosome-7 mechanism using bulk transcript response, acute nascent transcription, chromatin accessibility, regulatory occupancy, and CEBPA-centered 4C. Its positive control was biologically substantive: MECOM depletion reproducibly engages a prodifferentiation program with a coherent CEBPA component, consistent with contemporary acute-degradation and CEBPA-dose experiments. This provides a mechanistic anchor for interpreting the later single-cell state gradient. However, the exact magnitude and transcript denominator depend on the branch: The genome-wide concordance analysis described 38,556 RefSeq transcripts, a principal 631-transcript response set and a broader 859-transcript concordant set. The older Cancer Genetics response screen described 439 transcripts, whereas the later two-shRNA 24-hour test fixed 173 genes. These response sets use different eligibility criteria and are not independent replicates.

The analysis found no convincing multilayer evidence to designate SAMD9, SAMD9L, or another nominated chromosome-7 locus as a directly regulated MECOM target in the tested systems. The acute nascent-transcription assay did not support reproducible SAMD9/SAMD9L regulation; the chromatin-accessibility and available regulatory-occupancy layers did not generate a coherent locus-level positive candidate; CEBPA promoter/+42-kb enhancer 4C reproduced local architecture but did not identify a stable interchromosomal chromosome-7 contact across tested clones and treatments. These are specific negative experiments, not evidence that chromosome-7 loss lacks biological consequences.

Chromosome-level transcript annotation was not completed for the 38,556-RefSeq feature table. Therefore a formal numerical genome-wide competitive enrichment P value for chromosome 7 was not produced. The evidence supports failure to identify a direct candidate or coherent tested mechanistic program, not a statistically demonstrated absence of all chromosome-7 MECOM-responsive transcripts. This protects the interpretation from converting incomplete annotation into a negative genome-wide test. The more plausible remaining research objects are distributed dosage interactions, state- and genotype-dependent cooperation, and chromosome-7 structural context conditional on specific MECOM architectures. The full assay-specific results and the distinction between untested and tested-negative evidence are preserved in the supplementary dossier.

The available perturbation data support the MECOM–CEBPA differentiation axis but did not establish a coherent tested direct MECOM-to-chromosome-7 target program. A completed chromosome-wide competitive enrichment analysis was unavailable for the 38,556-RefSeq table because the required genomic annotation was absent in the available source table. Consequently, this result is an unsuccessful candidate-level/mechanistic convergence test, not proof that chromosome-7 dosage has no transcriptional effect. Monoallelic chromosome-7 loss itself necessarily modifies transcription at dosage-sensitive loci, and combinations of 7q lesions can affect differentiation, chromatin biology and stress response.

##### *Perturbation-program sensitivity and alternative module designs*

This independent perturbation dataset is a strong mechanistic reference for a MECOM-responsive expression program. It is not a list of 173 directly bound MECOM regulatory targets, and the 170/173 persistent gene response reflects timepoints of the same experimental system rather than 170 patient-level confirmations.

This conclusion is deliberately narrower than claiming a lineage switch, epigenetic memory loss, or a treatment-resistance mechanism. Such claims require cell-by-cell rearrangement genotype and ideally patient-level replication. The publication-level reanalysis also checked selected candidates including PSAT1, ERG, BCL2 and MCL1. At D0, PSAT1 was undetected in both the primitive and mature comparisons (0/424 and 0/215); MCL1 was detected in 96/215 mature versus 71/424 primitive cells, while ERG and BCL2 showed the opposing directional pattern. These observations generate explicit metabolic/survival questions but do not constitute functional drug-response measurements.

BM1 and BM2 contained only 4 and 14 primitive cells, respectively; BM3 contained 46 primitive/170 monocyte-lineage cells, BM4 439/900, and BM5 was CD34-enriched with 1,923 primitive but only four monocyte-lineage cells across two preparations. Donor-stratified comparisons accordingly foreground BM3 and BM4 while retaining the pooled BM1–BM5 calculation as sensitivity. Gene-level post hoc 17-, 7-, 10- and 29-gene modules are useful decomposition devices, but the patient AML328 helped define them; their apparent classification performance cannot be interpreted as held-out disease validation. The original original 173-gene program remains the primary transferred signature.

##### *Statistical model details and additional data controls*

Source criteria and historical cohort

Overall study design. This study used a staged observational genomic analysis to examine whether structurally heterogeneous MECOM-associated abnormalities converge at finer genomic resolution and, subsequently, whether the genomic substrate underlying such convergence can be characterized at the sequence and regulatory levels. The analytical framework was designed as a sequential increase in genomic resolution: reconstruction of the clinical and cytogenetic landscape → reconstruction and normalization of MECOM-associated structural observations → unbiased genome-wide analysis of the spatial distribution of structural coordinates → statistical evaluation of spatial recurrence using empirical null models that reproduce the relevant search procedure → independent evaluation of the resulting genomic region using a separate structural-genomic dataset → sequence-level characterization of the fixed genomic interval → integration of independent regulatory and sequence-based annotations → formulation of a testable model distinguishing structural opportunity from functional selection. These stages were kept distinct so that observations generated during downstream characterization could not be used to define, expand, contract, or otherwise alter the genomic object identified during the discovery analysis.

Analytical units. Different analytical units were used for different questions: patient, specimen, clone (when clonality was supported by source data), structural event, coordinate, interval, and sequence. Patient-level independence was maintained when observations from multiple structural events or multiple measurements could otherwise introduce pseudoreplication. Multiple coordinates derived from the same patient, structural event, or measurement were not automatically treated as independent biological replicates.

For each reported structural observation, the analysis recorded source, specimen or case identifier, event class, chromosome, coordinate or interval, assembly, and coordinate type. Multiple representations of an event were distinguished from independent events.

Separation of specimen-level observation from biological inference. The study distinguished observations made at the specimen level from conclusions concerning clonal composition or evolutionary history, following the hierarchy: specimen-level co-occurrence → clonal co-residence → temporal ancestry → selection → mechanism. Each successive level required evidence beyond that required for the preceding level.

The discovery scan, independent evaluation and sequence characterization used separate analytical steps. The selected interval was held fixed during evaluation and annotation. Regulatory annotations were examined after the positional comparison.

Structural coordinate reconstruction

MECOM-associated structural observations used for genomic-coordinate analysis were reconstructed from the source datasets identified for the study, at the level of the reported structural observation rather than by inferring a common structural mechanism across cases. For every observation entering coordinate analysis, source and measurement information were retained, including dataset/source, patient or case identifier, specimen identifier, structural-event identifier (where distinguishable), structural-event class, MECOM-side versus partner-side representation, chromosome, reported coordinate or interval, genome assembly, coordinate representation, evidence type, and any publication-level qualification concerning coordinate precision.

A structural observation was considered MECOM-associated only when the source data explicitly linked the reported structural event to MECOM involvement; MECOM involvement was not inferred solely from chromosome 3 location, proximity to the *MECOM* locus, cytogenetic similarity to a known *MECOM* rearrangement, or the presence of a compatible chromosome-level abnormality.

Structural observations were classified according to the structural information provided by the source (translocation, inversion, other structural rearrangement, copy-number-associated structural observation, or structurally unresolved MECOM-associated observation). For rearrangements involving MECOM, the MECOM-side coordinate was distinguished from the partner-chromosome coordinate and other coordinates generated by the same structural event; partner-side coordinates were not substituted for MECOM-side coordinates in the primary convergence analysis.

For the homogeneous chromosome-3 source display, the six primary MEASURE translocation observations were separated from the distinct tandem-duplication sensitivity observation. Their positions were mapped to native reported coordinates and retained as continuous data. Different event classes were not pooled to manufacture a recurrent genomic interval.

MEASURE genomic coordinates were interpreted according to the hg38/GRCh38 reference assembly, consistent with the MEASURE source Methods, which describe alignment of cleaned sequencing reads to the hg38 reference genome using BWA with sample fingerprinting against the Homo_sapiens_assembly38.haplotype_database.txt reference resource. The independent OGM dataset was analyzed using its reported GRCh38 coordinates without additional assembly conversion, and the two datasets were kept analytically independent.

Structural genomic coordinates were not assumed to have equivalent biological precision: each coordinate was assigned a representation class (exact point coordinate, integer genomic position, interval or range, coordinate derived from a reported range, approximate coordinate, or other source-qualified representation), and this representation class was retained throughout downstream analysis. When a source reported a structural location as a genomic interval rather than a single coordinate, the interval itself was retained as the primary source representation; where a representative coordinate was required, the transformation used was explicitly recorded and treated as nominal rather than as evidence of an exact nucleotide-level breakpoint.

Multiple records were reviewed to determine whether they represented independent structural events, multiple measurements or representations of the same event, separate events within the same patient, or repeated observations from different analytical pipelines; only independent qualifying observations were retained as separate events in analyses requiring event-level counting. Patient identity was retained as a separate field from structural-event identity, and for analyses requiring independent biological cases, observations were collapsed or restricted at the patient level according to the prespecified analysis.

Following source reconstruction, genomic coordinates were normalized into a common analytical representation (chromosome, one-based coordinate convention, GRCh38/hg38 assembly, explicit coordinate type) without changing the underlying source observation; both original and normalized representations were retained where transformation was necessary. Before genome-wide scanning, the normalized coordinate table was independently audited against source records for chromosome, coordinate, assembly, structural class, MECOM-side designation, patient/case identifier, duplicate status, coordinate precision, and transformation history, with discrepancies resolved by returning to the source record.

Coordinate reconstruction was completed before functional annotation: at this stage, coordinates were treated as spatial observations only, and no coordinate was preferentially retained or excluded because of proximity to a promoter, enhancer, transcription-factor binding site, splice site, repeat, transposable element, chromatin boundary, or previously reported biological feature. This separation was maintained so that the genomic convergence analysis remained discovery-driven rather than annotation-driven.

The coordinate analysis retains event membership, genomic assembly and measurement resolution; distinct assays are not pooled into a common nucleotide-junction distribution.

Active spatial data representation. MEASURE case-level translocation coordinates are shown on a continuous GRCh38 axis, with the structurally distinct tandem-duplication endpoint indicated separately. These are source-reconstructed reference positions rather than a defined hotspot, locus boundary, or new exposure. The source-case identifiers and native coordinates remain available in the public observation table.

Cross-platform atlas interpretation. OGM labels, structural segment edges, WGS breakends and long-read junctions are retained under their reported coordinate and source-assembly semantics. Observations sharing a patient or structural event are not promoted to independent cases. Positions with only unverified GRCh37-to-GRCh38 projections remain in a separate unverified class, so a visually proximate coordinate does not imply molecular identity.

Regulatory interpretation. Independent published enhancer, promoter and CTCF annotations are used to nominate properties to measure on a reconstructed derivative: enhancer cargo, physical orientation, promoter survival, and boundary retention. Their overlap with a reference-coordinate break is neither a required feature nor proof of activity. Original spatial-window and sequence-composition tests survive only in the historical structural interval evaluation.

Transcript phenotype and exceptions

The RNA phenotype $\Phi^*$ was defined as reported EVI1-positive/MDS1-EVI1-negative before case-level classification. Thirty-three previously reconstructed atypical source records were classified using their reported transcript calls, partner annotations, and breakpoint-resolution flags. Case-level observations were transcribed from the published descriptions. We calculated proportions, Wilson intervals, an exploratory resolved-versus-unresolved Fisher comparison, and leave-one-case-prefix group-out proportions without changing phenotype criteria. The two types of exception were derived from the original paired EVI1 and MDS1-EVI1 categories, not reassigned by structural partner. No published patient-identifying private material is needed for this phenotype table.

AML328 and independent perturbation

Raw GEO GSE116256 demultiplexed expression matrices and original annotation files were reprocessed using the original data for the AML328 and normal marrow comparison. Original state labels were used to construct diagnosis-time and longitudinal tables, MECOM detection was nonzero gene count, and the original QC-adjusted logistic model included malignant state, log-UMI count and cycling. The 173-gene program was defined independently in GSE286032 based on two hairpins at 24 hours; 48–120-hour data assessed persistence, not membership. The current transfer aligned gene symbols before comparison and imposed a minimum of ten aggregate counts on each relevant source side. For each informative gene, the sign of the expected MECOM-active pattern was taken from the two-hairpin fold-change direction. The AML328 primitive-versus-mature log-expression gradient was compared with the corresponding normal BM4 gradient; a separate mature-state residual compared malignant AML328 monocyte-lineage and normal BM4 monocyte-lineage cells. This transfer remains exploratory because gene-level expression measurements are correlated and the key malignant comparison is one individual. The repeated analysis reproduced the exported tables byte for byte; this does not verify the positional null arrays or establish direct genotype linkage.

Coordinate harmonization

A publication-level structural inventory was assembled without treating optical labels, segment endpoints and long-read junctions as identical coordinate types. The final October 19 addendum reported 22 WGS, 38 OGM and six LRS boundaries, along with GRCh37-to-GRCh38 authenticated reciprocal mapping for nineteen eligible records. The 66-row reconstructed table contains the original boundary text and the five reported Torres-Hernández additions. Individual final chain-projected coordinates are unavailable for some observations; those records are not used to infer exact physical distances.

Statistical interpretation and independent analysis counts

Statistical units and denominators follow their source designs: Mitelman uses publication-stratified investigation records; separate structural atlas representations are grouped by patient and event; AML328 analyses distinguish cell states and time points within one patient; perturbation transfer retains gene-level direction and cross-donor reference sensitivity. Clinical clone relationships are summarized in aggregate; patient-level records are not released.

##### *Expanded assay inventory and comparison of OGM and FISH evidence*

The structural source register encompasses publications, public-data reports, companion publications, aliases and functional resources. These categories are retained independently of whether the paper reports basepair-level MECOM coordinates. The numeric WGS/OGM/long-read atlas is a selected assay-resolved subset of the literature. The registry is not a meta-analysis denominator, and sources sharing patients are not counted as independent cases. The supplementary CSVs retain each source title, native assembly declaration, sample identification, availability of source data, URL, and the missing measurement. The earlier manually screened OGM source inventory could not be fully reconciled with the available records. Unmatched studies remain registered rather than being silently dropped.

**Supplementary Table 8:** Published optical-mapping cohorts and structural observations

| Source | Year | Reported observation | Status |
| --- | --- | --- | --- |
| Salcedo-Porras et al., AJCP | 2026 | 12 *MECOM*-rearranged cases | Published structural subset |
| Balducci et al., Blood Cancer Journal | 2022 | 3 MECOM-associated patients UPN87/122/134 | Provisional projection |
| Gerding et al., International Journal of Cancer | 2022 | 2 MECOM coordinate observations reported | Literature observation |
| Neveling et al., American Journal of Human Genetics | 2021 | 1 inv(3) coordinate in earlier compilation | Literature observation |
| Soler et al., Cancers | 2023 | 1 reported t(3;8) event | Literature observation |
| Levy et al., Blood Advances | 2023 | Case 23 ETV6::MECOM reported | Literature observation |
| Torres-Hernández et al. | 2026 | 3 MECOM SV/CNV and 6 partner refinements, potentially overlapping | Published data |
| Loghavi et al., AJH, MD Anderson AML | 2024 | 14 *MECOM* rearrangement overall; 7 OGM-only | Literature record; not plotted |

**Supplementary Table 8:** Published optical-mapping cohorts and structural observations

| Source | Year | Reported observation | Status |
| --- | --- | --- | --- |
| Wei et al., Modern Pathology, MD Anderson MDS | 2025 | 4 *MECOM* rearrangements detected only by OGM; total *MECOM* rearrangement undetermined | Literature record; not plotted |
| Mestre et al. | 2026 | Exact *MECOM* rearrangement count unresolved | SOURCE_SCREENING |

The 61-boundary source inventory and the 66-boundary structural atlas use different inclusion criteria and representation of OGM and long-read observations. They are not combined. Patient overlap across publications is unresolved.

Table S11. Major cytogenetic and FISH families omitted by nucleotide-only figures.

The complementary-measurement principle is specific: chromosome banding describes chromosomal architecture and within-sample clone frequency at limited resolution; FISH probes interrogate locus signals and their spatial separation or copy number; OGM orders mapped optical segments; paired short-read breakends and long-read junctions can resolve physical molecular adjacency; and isoform-resolved RNA reports which transcript product is expressed. An individual modality may miss cryptic alterations or be unable to establish lineage ancestry. Published descriptions were never converted to invented sequence-resolved coordinates.

##### *Structural grammar and biologically discriminating regulatory predictions*

The candidate structure of the recipient *MECOM* locus can be represented by five properties: MECOM promoter and isoform coding-exon integrity; identity and activity of a physically linked donor enhancer; segment orientation and intervening insulation; topology and content of the reciprocal derivative; and explicit involvement of chromosome 7 as donor sequence versus numerical or interstitial loss. The diagnostic operation alone is not a sufficient proxy for any of those properties. In a public candidate set from Ottema et al., complete oriented architecture is not available for all 33 source cases, so a held-out model based on complete derivative regulatory geometry cannot yet be fitted.

The newly proposed cis-structural double-lock model compares enhancer-hijacked EVI1 activation, native GATA2 enhancer deprivation, and EVI1/MDS1-EVI1 isoform output in the same genotype-matched biological background. It predicts that equalizing EVI1 protein without correcting GATA2 enhancer dosage or receiver isoform structure will not necessarily equalize differentiation trajectories. The competing pure-dosage model predicts convergence after EVI1 level matching. A decisive factorial design would vary EVI1 dosage, GATA2 restoration, and MDS1-EVI1 promoter integrity under identical differentiation and drug conditions, then measure CEBPA cis-regulatory activity, state occupancy, transcript isoforms and treatment response. This is a mechanistic design, not an executed result of the current manuscript.

The narrow-interval hypothesis, coarse structural prediction of RNA phenotype, and direct chromosome 7 target model did not establish their proposed mechanisms. The negative results constrain the structural–regulatory model.

##### *Diagnostic state and perturbation robustness reanalyses*

Reanalysis of AML328 MECOM counts. The all-timepoint public source table contains 2,152 malignant-classified cells. At diagnosis, the primary primitive category includes 424 HSC-like/progenitor-like cells and the mature lineage 215 Mono-like/ProMono-like cells. MECOM counts $\geq 1$, $\geq 2$ and $\geq 3$ were 218, 131 and 71 in primitive cells and 16, 3 and 0 in monocyte-lineage cells. HSC-like and progenitor-like subgroups were analyzed separately. The threshold-1 logistic model, with HSC as reference and covariates for state and log(UMIs+1), estimated monocyte $\beta=-2.543$ (95% CI $-3.156$ to $-1.929$). At threshold 2, $\beta=-3.311$ (95% CI $-4.513$ to $-2.109$). Threshold 3 has complete separation and was not interpreted with an ordinary logistic P value.

UMI count equalization. Hypergeometric downsampling used each cell’s MECOM count as successes and its remaining UMIs as failures, drawing a fixed 1,000, 2,000 or 3,000 UMIs per eligible cell, with random seed 20261123 and 200 iterations. Cells with fewer total UMIs than the target were excluded. At 1,000 UMI, all D0 HSC-like (143), progenitor-like (281) and monocyte-like (214) cells remained eligible. Median detection fractions were 0.322, 0.238 and 0.037. At 3,000 UMIs, only 42/143, 166/281 and 46/214 cells, respectively, remained eligible; estimates at that target are explicitly conditional on high-depth cells.

Gene-level robustness. The original full 173-gene program was not changed. An absolute 24-hour $\log_2$FC difference $\leq 0.3$ between hairpins SH1147 and SH1150 retained 102 genes; a $\leq 0.5$ threshold retained 137. Of the genes informative against BM4, positive signed excess gradients were 63/91, 39/61 and 50/75 for the full, $\leq 0.3$ and $\leq 0.5$ groups. Agreement across BM3 and BM4 was 50/57 full and 35/40 under the $\leq 0.3$ sensitivity. The filtered subsets were not prespecified validation signatures, and RNAi seed-mediated common off-target effects have not been excluded.

State mixture. Across 35 standardization settings (seven primitive UMI fractions and five pseudocounts), AML328 ranked first to sixth among six AML cases with evaluable primitive and monocyte compartments. This tests score sensitivity, not MECOM genotype.

Gene-module and full-response analyses. Six previously defined gene modules were used to estimate symmetric composition and within-state components in three AML328 contrasts. The subsequent analysis used all four original expression and annotation pairs to recompute the complete 173-gene score. The six-module summaries are non-independent auxiliary analyses; the complete response-set analysis is reported separately.

Coordinate resolution. The six primary MEASURE WGS observations span 783,005 bp. The separate 66-boundary inventory includes GRCh37 records for which individual transformed positions could not be independently reconciled. The six source WGS positions are therefore displayed separately from OGM boundaries.

Observed counts, gene-wise sensitivity and state-standardized rankings; all numerical inputs and recomputation script are supplied in the public source records.

##### *Longitudinal response score and gene-weight sensitivity*

The four original GSE116256 expression and annotation pairs were reconstructed, with 6,405 total cells across D0, D29, D113 and D171. D0 contained 1,094 cells (693 malignant-classified), D29 1,880 (1,145 malignant), D113 2,029 (153 malignant) and D171 1,402 (161 malignant). Primitive and monocyte eligibility was retained as in the original analysis. Five predefined signature genes were absent from all four original DEM gene tables (SNX10-AS1, H3C12, AKAP19, OTULINL and TENT5A); source-zero representation was used for the exact replay. Annotation-versus-expression UMI checks had zero discrepant cells at every timepoint.

Score decomposition (Total / Composition / Within): D29 +0.2628079934 / +0.2463178709 / +0.0164901225; D113 −0.1470485623 / −0.1799708254 / +0.0329222631; D171 +0.2108586444 / +0.1467479810 / +0.0641106634. Maximal numerical score discrepancy was 4.996×10−16. Composition percentages exceed 100 when within-state and composition signs oppose. These are symmetric Shapley-style algebraic allocations under a nonlinear score, not causal mediation.

For each quantity, source-derived per-gene counterfactual coefficients were recomputed before the LP. Under the narrower weight constraint (normalized nonnegative gene weights, L1 departure ≤0.10, per-gene cap 2× equal weight), within-state intervals were: D29 [−0.06366,+0.09664], D113 [−0.07495,+0.14079], D171 [−0.05217,+0.18039]. Under the broader weight constraint (L1 ≤0.25), composition intervals were D29 [+0.04695,+0.48024], D113 [−0.32976,−0.02847], D171 [+0.01012,+0.30278]. The intervals describe perturbations of the analytical gene weights, not experimental confidence bounds.

The minimal total weight reallocated before a positive within-state effect crossed zero under threefold per-gene caps was approximately 0.77%, 1.15% and 2.18%, respectively. The response gene set remained fixed; subset sensitivity used 170 and 166 concordant genes.

##### *Transcript-specific responses in 45 RNA libraries*

Original series: three treatment arms (SHcontrol378, SH1147 and SH1150), nominal 24/48/72/96/120-hour puromycin-selection times, three source replicates per arm–timepoint cell; 45 compressed Salmon quant.sf files. All 45 original source hashes matched the original manifest, and each sample reported 69,004 transcript estimates. The exact historical transcriptome FASTA or Salmon equivalence classes were not restored. EstimatedReads, EffectiveLength and TPM are retained in the companion 90-row accession table.

At 72 hours, NM_001105078 control 5.277902 TPM median, SH1147 2.177955, SH1150 2.057177; all six treated estimates were below the minimum of the three control estimates. NM_001105077 control 0.954858, SH1147 0.855370, SH1150 1.213875; ranges overlap. The relative short-minus-long log2 contrasts were −1.11825 and −1.70556. At nominal 24 hours the short-associated accession was +78% and +87% versus contemporaneous control, showing that the 72-hour result cannot be generalized across selection times.

Three-replicate descriptive effects must not be treated as patient-level replication. TPM is compositional; transcript cross-mapping is possible; and selection-hour annotations do not establish time since MECOM protein reduction. The differences constrain which RNA-index and junction-recovery experiment has the highest value. They do not validate PR-containing or PR-lacking protein abundance, altered EVI1+18 splicing, phosphorylation, CTBP binding, drug sensitivity or clinical prognosis.

##### *Query-specific causal identifiability, conditional finite enumeration and null-preserving model boundaries*

At a fixed cellular state, the binary detection equation $p=b+c(q-b)$ has $c$ (derivative carriage), $q$ (carrier transcript detection) and $b$ (noncarrier detection) as independent unknowns. Since the observed $p$ provides only one equation, clone sorting and cell-state-dependent output can produce the same observed detection even when the cell state and library depth are recorded. Direct carrier genotyping or independently calibrated conditional expression distributions are needed to collapse the ambiguity.

The finite grammar in the finite model enumerates 2,016 explicitly parameterized hypothetical combinations over carriage, attenuation, putative regulatory feedback, enhancer-class and chromosome-7 fitness/ascertainment choices. Under the labelled sensitivity assumption that unattenuated derivative carriers retain at least 40% detection, 168 combinations are conditionally incompatible with the defined monocyte detection interval; 1,848 survive. This is a tool-specific feasibility count, not a number of possible real biological mechanisms and not independent evidence for any feedback pathway.

For binary chromosome-7 co-occurrence, observed frequency is the product of unobserved formation, fitness/retention and ascertainment contributions; an observed cross-product ratio alone does not identify the selected component. An investigation-level association and published architecture descriptions cannot provide an estimate of the selection effect without external bounds on formation and reporting. Exact monosomy 7 is never silently pooled with del(7q), and a derivative physically incorporating chromosome-7 material is not reclassified as independent co-mutation.

A mechanistic invariance claim should survive all compatible source histories. For a query $\psi(\theta)$, optimize lower and upper values across source-consistent $\theta$ and stop when bounds are decision-invariant; do not demand identification of every nuisance parameter. The proposed chromosome-7 growth operator, CEBPA-enhancer hysteresis and CTBP/ERG cut sets remain mathematical hypothesis generators requiring genotype-matched cellular perturbation and clone fitness assays.

##### *Functional proteoform prior art versus data measured in this preprint*

Established mechanisms include MYB-dependent activity of the relocated GATA2 enhancer, CTCF-facilitated recruitment of MYC blood enhancers in t(3;8), and MECOM–CEBPA regulation; Tanaka et al described SF3B1-dependent EVI1+18 splicing; Schmoellerl et al showed ERG activation and rescue in experimental models; and Pastoors et al demonstrated a targetable EVI1–CTBP1/2 interaction. These are externally published mechanisms and must not be rewritten as discoveries made in the current secondary analysis.

The current work measures qualitative EVI1/MDS1-EVI1 RNA calls in 33 public source cases and Salmon accession-level RNA estimates from one MUTZ-3 perturbation series. It does not measure native EVI1-145, MDS1-EVI1, EVI1+18, post-translational variants or macromolecular complexes across a patient cohort. A comprehensive functional proteoform model therefore remains a hypothesis rather than a biomarker or validated drug-selection score.

##### *The atypical transcript exceptions and assay measurement model*

Among 33 atypical structural cases, the reported RNA phenotype is 26 short EVI1-positive/MDS1-EVI1-negative, four double-positive and three double-negative. The original structural analysis classified 22 cases as structurally resolved at the required case-level confidence whereas the paper described 23 mapped breakpoint positions; these denominators are not equivalent. Seven named exceptions in the original source ledger are SO-23, TG-01, TG-04, TG-08, HF-21, HF-24 and HF-25. Four of the seven had resolved structure in one historical ledger, but case-specific breakpoint assignments remain incomplete. The analysis retains the reported classifications and does not assign unverified junction coordinates.

Relevant isoform distinctions include the native short EVI1 transcript family, PR-containing MDS1-EVI1, EVI1-3L, RP +/-9-aa splice variants and EVI1-delta324. Importantly, different promoters, splice leaders and start codons may lead to shared protein coding sequences, while nominal transcript accession abundance can be altered by the quantification index. These facts do not justify the hypothesis that every productive 3q26 event yields an identical 1,051-aa PR-negative protein. The only empirical RNA exception rate here is the source assay’s 26/4/3 classification; translated product identity is not established. An independent assay must distinguish 5′ leader and MDS1-EVI1 junctions, reads spanning internal splice variants, and protein N-terminal epitopes with validated sensitivity.

The 45 original Salmon transcript quantifications from GSE286032 represent 3 arms x 5 selection times x 3 replicate files. Each original quantification file contained 69,004 transcript entries. At 72 hours, the estimated short-class historical accession NM_001105078 had median TPM 5.2779 in control, 2.1780 under SH1147 and 2.0572 under SH1150. This is evidence about the RNA quantification target in the historical index. The other nominal NM_001105077 accession was less consistently suppressed; the index-specific sequence must be recovered before asserting that the assay precisely quantifies PR-domain MDS1-EVI1 protein or its biological activity. RNA positivity does not establish protein stoichiometry.

##### *GSE286032 signature definition and cross-perturbation comparability*

The fixed M173 definition is: a gene must be measurable and concordantly altered by each of two independently targeted MECOM shRNAs at 24 hours in MUTZ-3 at an absolute log2 effect of at least 0.5 and FDR below 0.05 in each hairpin; MECOM is excluded. Ninety-nine genes rise after MECOM depletion and are operationally labeled MECOM-repressed; 74 decrease and are labeled MECOM-maintained. The two sets are a perturbation-response signature, not a prior classification of direct target genes or protein-binding events. The original time-series source reported 170/173 persisting in the predicted direction at three of four later time points and 166/173 in all four. These are source-conditional per-gene persistence observations, not 166 independent trials of a common pathway.

The perturbation-response set and the published 173-gene multiomics union from Fleming and colleagues are separately defined gene sets; identical cardinality does not establish identity. Transfer of direct cis-regulatory annotations requires an explicit gene-level crosswalk and concordant assay definitions. A proposed 29-gene core derived by intersecting a different paper’s models must likewise be distinguished from the 29/101 genes selected by all-four-model directional concordance in the predefined signature.

##### *Acute response design, exact label enumeration and predictive benchmarks*

GSE284558 includes MUTZ-3 (6 and 24 hours), HNT-34 (6 hours), OCI-AML4 (6 hours), and UCSD-AML1 (6 hours) under tagged MECOM degradation and matched DMSO. The contrast structure is 3-versus-3 for the MUTZ-3/HNT-34/OCI-AML4 six-hour assays and 2-versus-2 for UCSD-AML1. The four fixed six-hour contrasts have 20 x 20 x 20 x 6 = 48,000 joint within-model label assignments. Equal model weighting prevents a contrast with more cells from dominating. The exact randomization probability is conditional on exchangeability and fixed selected samples; it is not a patient-population p-value. Both median-ratio normalization and library-size normalization were reported.

The common 101-gene measurable set consisted of 54 MECOM-repressed and 47 MECOM-maintained genes. The four-model equal mean aligned repressed effect was 0.546 (median-ratio) or 0.605 (library-size); the maintained effect 0.139 or 0.075. The corresponding arm differences were 0.407 (0.212–0.602) and 0.530 (0.124–0.935), respectively. The maintained-arm null was less stable under normalization. The 29/101 complete sign-agreement observation does not establish independent gene-level replication because genes are correlated. The original conditional-label null for the matched fixed gene set is more appropriate than a naive independent coin-flip binomial null. Joint matching for baseline expression, detection, maturation slope and perturbation magnitude was not performed.

In the held-out cell-line benchmark, the four held-out-line predictions for M173 measurable genes had Spearman rho 0.531, 0.552,

0.618 and 0.550, for HNT-34, MUTZ-3, OCI-AML4 and UCSD-AML1. The corresponding MAE values were 0.620, 0.531, 0.573, 0.551; zero-effect MAEs 0.700, 0.422, 0.683, 0.673. Thus one held-out-line predictor was worse than zero despite moderate rank correlation. Five contrasts were analyzed; dispersion estimation in the two-replicate condition warrants caution. A discovery score that predicts sign but loses to zero on effect magnitude is not a validated quantitative transfer model. Directional and quantitative predictive performance are therefore distinct.

##### *Direct versus indirect MECOM responses: falsifiers and experimental tests*

The published MYB/GATA2 enhancer work and two 2025 Blood studies show direct, perturbational evidence for enhancer-mediated EVI1 activation and the MECOM–CTBP-associated CEBPA repression mechanism. Acute 1–1.5-hour SLAM-seq/PRO-seq, MECOM occupancy, CEBPA enhancer acetylation/accessibility and subsequent cell-state changes could form a time-ordered evidence hierarchy. A direct-target designation requires a source-linked chromatin feature, rapid nascent transcription and locus-specific perturbation support, not merely an upregulated RNA signal after six hours. Equally, absence of early detection does not prove no direct MECOM activation in every tissue or isoform.

Three mechanistic response classes are plausible: immediate nascent-transcription changes associated with occupancy, delayed CEBPA-associated differentiation, and late or modality-specific changes. Classification requires matched nascent RNA, steady-state RNA and chromatin measurements; gene-specific kinetics for PSAT1, PHGDH, PSPH and ATF4 were not established in this analysis.

The independent intervention tests that would most strongly identify a specific CEBPA-mediated pathway are CEBPA enhancer deletion or CRISPRi, CEBPA coding perturbation, acute MECOM depletion, and direct measurement of the retained G2DHE enhancer on the same derivative allele. A sustained indirect response that disappears after CEBPA loss would support mediation; a nascent response preceding CEBPA accumulation and accompanied by MECOM occupancy would support an immediate target. Neither pattern must be assumed in advance.

##### *AML328 latent genotype, count model and rare-clone test*

At AML328 day 0, the four relevant source-defined groups had HSC-like 73/143 MECOM detectable, progenitor-like 145/281, malignant-classified monocyte-like 16/214 and normal-classified monocytes 7/79. The HSC-like 0/1/2+ category counts were 70/32/41 and malignant monocyte-like 198/13/3. For malignant-classified versus normal-classified monocytes, the 2x2 table is [16,198;7,72], odds ratio $(16 \times 72)/(198 \times 7) = 0.83117$, Fisher two-sided P approximately 0.8069. For the multi-UMI conditional counts, the OR comparing HSC and malignant monocyte positives is $(41 \times 13)/(32 \times 3) = 5.552$; independently recomputed two-sided Fisher P is approximately 0.01134.

Let G be the unobserved binary rearranged carrier status, C the source RNA cell-state annotation and Y the observed MECOM count. The monocyte count distribution is a mixture $(1 - \pi_C) f_0(Y \mid C) + \pi_C f_1(Y \mid C)$. Illustrative mixture models show near-indistinguishable likelihoods at very different carrier fractions and carrier expression rates when only truncated UMI count categories are known. This is a meaningful nonidentifiability demonstration. It is not proof of complete structural nonidentifiability under arbitrary future full-count or allelic measurements; those may add information. A limiting model assumes that every HSC/progenitor cell carries inv(3). The assumption is not established by single-cell DNA measurements and requires sensitivity analysis.

The most relevant raw files are GSM3587931/32 for D0, GSM3587937/38 for D29, GSM3587933/34 for D113, and GSM3587935/36 for D171. Annotation fields include CellType, PredictionRefined, read depth and expressed mutation evidence. The deposited expressed-mutation measurements do not establish the inv(3) junction in individual cells. A valid genotype-linked test requires measurement error controls, DNA capture sensitivity, false-positive breakpoint frequency and clonally informative read depth on the same cells or indexed nuclei. The exact minimum sample size depends on carrier prevalence and sensitivity; no fixed ‘150 or 1,090 cells’ design should be treated as universally powered.

##### *Longitudinal score decomposition, mathematical invariants and alternatives*

The original AML328 longitudinal source contains 6,405 cells at D0, D29, D113 and D171. A separate normal-reference group had additional cells; cross-context totals must not be used as the denominator for AML328-only longitudinal tests. The two-compartment score combines primitive and monocyte-lineage RNA abundances on an untransformed expression scale before applying a signed log2 transformation. If p(t) is the primitive UMI-mass fraction and E(t) the two state-specific gene-expression profiles, then the two-order average of the composition-first and expression-first changes is exact conditional on the function S(p,E). A different score S produces a different decomposition. An unobserved state at one timepoint requires an explicit boundary-support convention, not silent zero imputation.

The original changes and partitioned contributions were: D29 total +0.262808, composition +0.246318, within-state +0.016490; D113 total -0.147049, composition -0.179971, within-state +0.032922; D171 total approximately +0.211, composition +0.147, within-state +0.064. Composition as fraction of net total gives 93.7%, 122.4%, and 69.6%. The D113 sign opposition means the within-state component offsets part of the composition change. Earlier exact bounded reweighting preserved the composition sign but could change the within-state component’s sign; the feasibility bounds retain the original weight constraints.

Alternative score families should include signed rank, UCell-like rank normalization, count-scale, negative-binomial residuals, and pseudobulk estimands. Compare cell fractions and UMI-mass fractions, fixed source annotations and a separately defined unsupervised state representation excluding MECOM and the scored signature genes. Test cross-sample standardized-cell-state mixtures to distinguish a general signature property from an unusually strong AML328 mixture. These are proposed sensitivity analyses, not additional empirical results.

##### *Protein isoforms and CTBP2 motif-binding structural constraints*

The structural model compares EVI1 core motifs PFDLT and PLDLS, separated by 26 intervening residues under its canonical short-protein numbering. CTBP2 8ATI is a crystal structure of a CTBP2-peptide complex, not a structure of EVI1 simultaneously occupying two grooves. A predicted ~72.5 Angstrom inter-groove chord is below a ~102.6 Angstrom nominal all-trans contour length but lies in a relatively extended region of a disordered peptide ensemble. Protein orientation and solvent-accessible geodesic impose further costs. Accordingly ‘reachable’ is a steric necessary condition, not an affinity or cooperative-regulation measurement. The archived structural comparisons include Chai and Boltz models; extending the native sequence to 35 residues did not preserve the geometry obtained with the 15-residue peptide.

A decisive in-vitro test compares purified CTBP2 oligomeric conditions and EVI1 peptide constructs containing PLDLS alone, PFDLT alone, both motifs, and single-motif mutants across linker lengths. The expected interaction must be reported as actual stoichiometry, equilibrium affinity, kinetics and mutation dependence before assigning a bivalent binding mode. All model-derived PDB placements and peptide sampling seeds are computational replicates of an assumption, not independent experimental molecular complexes.

##### *57-gene donor-crossed normal-gradient-matched reference test*

The originally executed benchmark used a 57-gene informative subset from the fixed M173 list, with a background pool of 6,362 genes and 2,000 matched reference modules per cross-donor comparison. For each of BM3→BM4 and BM4→BM3, four quantities were reported: mean aligned excess developmental gradient, positive-excess fraction, mean differentiated-state residual and positive-residual fraction. The original matching script and seed were not recovered; therefore null quantiles and empirical percentiles are transcribed results, not independently regenerated estimates.

The aligned excess-gradient observed in BM3→BM4 was 0.4900848846541919, against source null 2.5–97.5% [−0.2873969052383144, +0.1891342899025745], with source observed percentile 1.0. For BM4→BM3, the observation was 0.4688243101836254 versus [−0.3141174246381431, +0.2459058482084303], percentile 0.9995. Positive-excess fractions were 0.7719298245614035 and 0.6491228070175439; their source percentiles were 1.0 and 0.9975. This is evidence of an unusual malignant-versus-normal excess relative to a specific normal-abundance/gradient matched null, not a MECOM-genotype-specific patient reference distribution.

Mature-state residual observations were −0.3753489581668509 and −0.3018063972296351, with null 2.5–97.5% ranges [−0.3330838556028419, 0.1701335411276096] and [−0.3568248773473428, 0.1515071270890014], respectively; source percentiles were 0.012 and 0.0705. The mean standardized matching distances were 0.3199212625413762 and 0.4560687236163938. These nonzero distances should be retained as an explicit balance diagnostic, rather than a blanket statement that every gene property was perfectly matched. The recovered record does not certify control of gene–gene correlation structure, gene length, GC content, baseline perturbation effect or a genotype-negative AML comparator.

The analyses distinguish: (i) unadjusted primitive-to-mature gradient, (ii) subtraction of a physiological reference gradient, (iii) original source matched-gene null for 57 genes, (iv) a proposed full 173-gene null that matches developmental slope and shRNA responsiveness and tests the longitudinal composition allocation. These are distinct targets; only the first three were evaluated.

##### *External-only line aggregation of the acute-degradation source table*

The predefined acute-degradation comparison selected 101 eligible common genes, combined multiple lines and used a 6-hour median-ratio procedure, yielding +0.546 for the repressed arm and +0.139 for the maintained arm. A complementary GSE284558 analysis estimates each line’s response using its measurable gene set. It records mean direction-aligned effects and numbers of measured genes. These estimates use a different gene universe from the common 101-gene comparison.

At 6 hours, the recovered line-level means were: HNT-34 n=68 repressed mean +0.47061167595361225, n=60 maintained mean +0.05995922473427576; OCI-AML4 n=79 repressed mean +0.3756941291638591, n=66 maintained mean −0.028643063678141654; UCSD-AML1 n=77 repressed mean +0.8056801969315911, n=58 maintained mean +0.12113527541692368. For completeness the source MUTZ-3 row was n=87 repressed +0.39342660168704735 and n=62 maintained +0.10756413188710935. Unweighted equal-line averages across only the three external cellular models are repressed +0.550662, maintained +0.050817, gap +0.499845; values are derived solely from the original line means, without claiming a p-value.

The three external models admit 2,400 treatment-label allocations under within-line permutation: $\binom{6}{3}\binom{6}{3}\binom{4}{2} = 2,400$. The corresponding three-line exact test was not executed; the number of possible allocations is a design quantity rather than an observed probability.

The gene-level cross-line heterogeneity table provides additional mechanistic targets. The recorded six-hour Cochran-type heterogeneity test, for example, yielded CEBPA Q=17.879, FDR=0.00818 and FCGR2A Q=33.057, FDR=0.0000165 under the original model. These are heterogeneity signals, not evidence that every gene responds identically across models. If a direct-response program is proposed, line-dependent magnitude should become a target of biological explanation rather than being suppressed by pooling.

##### *Atypical RNA-outcome exception sensitivity and case-prefix group*

The published 33-case source comprises 26 EVI1-positive/MDS1-EVI1-negative, 4 double-positive and 3 double-negative cases under the originating assay definitions. The leave-one-case-prefix group-out results are reported in Supplementary Table 11. Its four conditional sample sizes are 32, 16, 26 and 25, with corresponding predominant-category counts 25, 12, 20 and 21. This demonstrates the reported majority remains numerically dominant under each of the specified family exclusions. Case-prefix group categories are report-defined groupings; they must not be restated as proof of patient-level independence or four distinct external experiments.

The exact binary-call Hamming reassignment envelope considers alternative assignments of a 33-element binary classification with 26 originally called predominant. Under at most k adverse flips, the lowest possible predominant count is $\max(0,26-k)$, while under favorable reassignment the upper count is $\min(33,26+k)$. To lose a strict majority requires $26-k \leq 16$, hence $k \geq 10$. This is a precise worst-case number of classification reversals; it does not imply that misclassification rates are known, independent or biologically plausible. The reported 26/4/3 categorical calls remain source-assay outcomes, not definitive isoform production states. The cases with atypical calls should be prioritized for per-case primer/target audit and orientation-resolved structural comparison, with promoter integrity and enhancer cargo recorded separately from RNA detection.

##### *The minimal inverse problem: clone sorting versus conditional transcription*

Let z denote an observed or latent differentiation stratum; $G=1$ denote true carriage of the case-specific MECOM derivative; $R=1$ indicate detection of at least one MECOM transcript count. Define $c_z=P(G=1|z)$, $q_z=P(R=1|G=1,z)$, and $b_z=P(R=1|G=0,z)$. The law of total probability gives $p_z=P(R=1|z)=c_zq_z+(1-c_z)b_z=b_z+c_z(q_z-b_z)$. This equality is an observation model, not a mechanistic assumption about repression.

Proposition (nonidentifiability from detection alone). For any $0<p_z<1$, infinitely many triples $(c_z,q_z,b_z)$ yield the same $p_z$. Proof: choose any $b_z$ in $[0,p_z)$, and choose $c_z$ satisfying $(p_z-b_z)/(1-b_z) \leq c_z \leq 1$. Define $q_z=b_z+(p_z-b_z)/c_z$. The definition ensures $b_z \leq q_z \leq 1$ and substitution yields the observed $p_z$. Therefore $p_z$ alone cannot separately identify the derivative-bearing fraction and RNA detection among carriers. In particular, $p_z=0.075$ admits $(c,q,b)=(1,0.075,0)$, $(0.075,1,0)$, and $(0.25,0.30,0)$. These are illustrative mathematical constructions, not estimates of the actual AML328 carrier fraction. End proof.

A state-specific count model could represent $Y|G,z,d \sim NB(d\lambda_{G,z},\phi_{G,z})$, optionally with additive ambient counts and assay-specific capture. More RNA features and better capture-quality modeling may constrain mixtures. Without calibrated genotype measurements, however, a flexible ungenotyped mixture is not point-identified. Founder variant positivity cannot determine carriage of a descendant structural lesion unless clonal phylogeny and co-carriage are independently established.

The primary estimands of a future genotype-linked study are separate. Carrier-frequency difference: $\tau_{sort}=P(G=1|\text{mature})-P(G=1|\text{primitive})$. Conditional regulatory difference: $\tau_{state}=E(Y|G=1,\text{mature})-E(Y|G=1,\text{primitive})$, with depth and assay definition held appropriately. A structural architecture interaction is $\tau_{AZ} = \delta(a_1) - \delta(a_0)$, where $\delta(a) = E(Y \mid G = 1, A = a, \text{mature}) - E(Y \mid G = 1, A = a, \text{primitive})$. The present datasets do not estimate $\tau_{AZ}$. Estimating it requires several different architectures and independent biological replication, not merely more cells from AML328.

A clinically consequential variant of the model conditions on clone history. Let each clone k carry an architecture $A_k$ and an associated chromosome-7 state $X_{7k}$; its cells occupy differentiation state Z, trans-regulatory state U and chromatin state H. The physical derivative defines possible cis interactions, whereas the realized transcriptional response $C=f(A,Z,U,H)$ depends on context. This possibility structure makes state gating a testable hypothesis but does not demonstrate it. A positive same-cell result would distinguish persistent-derivative attenuation from clone sorting; a null or reversed interaction would likewise be informative.

##### *Exact allocation of a nonlinear M173 score without a causal claim*

Let $G$ be the fixed 173-gene set, $w_g$ its signed gene weights, $\kappa$ the pseudocount, $p_t$ the primitive-compartment fraction measured as UMI mass, and $E_{Pg,t}, E_{Mg,t}$ the state-normalized profiles. Define

$$X_g(p,E) = pE_{Pg} + (1-p)E_{Mg}, \qquad S(p,E) = \frac{1}{|G|}\sum_{g \in G} w_g \log_2[X_g(p,E) + \kappa].$$

At baseline $(p_0, E_0)$ denotes the observed mixture and profiles; at follow-up $(p_t, E_t)$ denotes the new mixture and profiles. The two-factor allocation is

$$\begin{aligned}
\Delta_{\text{comp}} &= \tfrac{1}{2}\{S(p_t,E_0) - S(p_0,E_0) \\
&\quad + S(p_t,E_t) - S(p_0,E_t)\}, \\
\Delta_{\text{within}} &= \tfrac{1}{2}\{S(p_0,E_t) - S(p_0,E_0) \\
&\quad + S(p_t,E_t) - S(p_t,E_0)\}.
\end{aligned}$$

The mixed counterfactual states cancel, yielding $\Delta_{\text{comp}} + \Delta_{\text{within}} = S(p_t,E_t) - S(p_0,E_0)$. This identity is exact for the specified score and allocation. It is not causal mediation because mixture and expression profiles are not independently randomized; both may be influenced by genotype, treatment, differentiation and clone selection.

The reported fractions 93.7%, 122.4% and 69.6% are $\Delta_{comp}/\Delta_{total}$ under this fixed definition. Values exceeding 100% are possible when $\Delta_{within}$ opposes $\Delta_{comp}$. If one changes gene weights, pseudocounts, transformations, RNA-mass weighting or state partition, the allocations can change. Bounded-weight linear programming in the source prespecification showed the small within-state component can reverse sign under allowed perturbations.

For $K>2$ states, the composition factor is a vector $\pi$ in the K-simplex and the state-expression factor is a $K\times|G|$ matrix $E$. The same two-factor symmetric allocation formula applies to $S(\pi,E)$, but it estimates mixture versus within-state profile changes conditional on the chosen K-state partition. Splitting a compartment changes the estimand; it is not automatically a consistency check on the two-state answer. The stronger test asks whether the biological direction survives partitions justified without M173 response genes, and whether matched-response negative control sets show the same allocation.

##### *Developmental flows, survival and observational equivalence*

A time series of cell-state distributions cannot by itself distinguish differentiation transitions, differential clone proliferation and differential clone death. Let $n_{k,t}(z)$ denote clone k’s abundance in state z at time t, $K_k(z,z'|D_t)$ a transition kernel under treatment D, and $r_k(z'|D_t)$ net growth of destination cells. A schematic model is $n_{k,t+1}(z')=\exp[r_k(z'|D_t)] \Sigma_z n_{k,t}(z)K_k(z,z'|D_t)$. A change in the measured proportion of mature cells can therefore arise from transition rates, growth, sampling or changes in the derivative-positive clone frequency. Even if the state distributions are measured without error, K and r need not be separately identified from two snapshots.

Optimal-transport methods provide a disciplined language for inferring cell-state flows from repeated destructive samples, as developed in the work of Geoffrey Schiebinger and colleagues. Their use here would require explicit growth assumptions, sample/time alignment, normal-cell controls, clone-resolved information where feasible, and out-of-sample tests on additional patients. No optimal-transport leukemia analysis was executed for this study. The appropriate high-value extension is a genotype-constrained transition-and-selection model that jointly predicts observed state distributions and genotype-carrier frequencies, compared with models allowing only clone sorting, only state-dependent transcription, or both.

Hysteresis is a separate, stronger proposition. A delayed return of expression after perturbation is consistent with slow but single-valued relaxation. To establish bistable memory, compare genetically matched lineages reaching the same final state and input from different perturbation histories and demonstrate persistent stationary output differences after sufficient equilibration. The current delayed RNA and chromatin observations do not by themselves establish that property. Feedback and PSAT1-mediated memory remain hypotheses for prospective tests.

##### *Evidence classes for direct transcriptional responses*

A gene-level causal assessment would require, for each gene in the response set, the 24-hour dual-shRNA direction, six-hour degron direction by cell model, 1–1.5-hour nascent RNA response when reported, local MECOM and CTBP occupancy, chromatin accessibility/H3K27ac changes, CEBPA enhancer perturbation evidence and lineage-state gradients. Define Class A as rapid nascent response plus local target occupancy with locus-specific functional support; Class B as rapid RNA response lacking that full local evidence; Class C as delayed CEBPA-associated or differentiation response; Class D as model-specific, indirect or stress-associated effect; and Class U as unresolved. Class membership has not yet been assigned to all 173 genes. The observed six-hour directional transfer is consistent with but does not prove direct repression for each member.

Published experimental studies establish MECOM-mediated CEBPA repression [35,36], reversible EVI1 output despite retained 3q26 FISH in sorted fractions, and MECOM-associated PSAT1 suppression in defined experimental contexts. These mechanisms provide the biological context for the present analyses of structural and transcriptional heterogeneity.

The matched-null and treatment-label analyses address directional RNA response; matched protein target engagement and independent genotype-resolved patient measurements are needed to establish the proposed biological connections.

**Supplementary Table 9:** 57-gene donor-crossed matched reference, eight comparisons

| Donor transfer | Statistic | Observed | Null 2.5% | Null 97.5% | Percentile |
|---|---|---|---|---|---|
| BM3→BM4 | Mean excess | +0.490 | -0.287 | +0.189 | 1.0 |
| BM3→BM4 | Positive excess, fraction | +0.772 | +0.333 | +0.596 | 1.0 |
| BM3→BM4 | Mean mature-cell residual | -0.375 | -0.333 | +0.170 | 0.012 |
| BM3→BM4 | Positive residual, fraction | +0.404 | +0.333 | +0.579 | 0.268 |
| BM4→BM3 | Mean excess | +0.469 | -0.314 | +0.246 | 0.9995 |
| BM4→BM3 | Positive excess, fraction | +0.649 | +0.368 | +0.596 | 0.9975 |
| BM4→BM3 | Mean mature-cell residual | -0.302 | -0.357 | +0.152 | 0.0705 |
| BM4→BM3 | Positive residual, fraction | +0.386 | +0.333 | +0.579 | 0.141 |

**Supplementary Table 10:** Original 6-hour acute-degradation arm contrasts

| Model | Arm | Genes | Aligned mean |
| --- | --- | --- | --- |
| HNT-34 | Maintained | 60 | +0.060 |
| HNT-34 | Repressed | 68 | +0.471 |
| MUTZ-3 | Maintained | 62 | +0.108 |
| MUTZ-3 | Repressed | 87 | +0.393 |
| OCI-AML4 | Maintained | 66 | -0.029 |
| OCI-AML4 | Repressed | 79 | +0.376 |
| UCSD-AML1 | Maintained | 58 | +0.121 |
| UCSD-AML1 | Repressed | 77 | +0.806 |

**Supplementary Table 11:** Case-prefix group removal sensitivity of the atypical 33-case RNA calls

| Excluded case-prefix group | Retained cases | Predominant phenotype | Fraction |
| --- | --- | --- | --- |
| BB | 32 | 25 | 0.781 |
| HF | 16 | 12 | 0.750 |
| SO | 26 | 20 | 0.769 |
| TG | 25 | 21 | 0.840 |

**Supplementary Table 12:** AML328 targeted expressed-mutation tracer; not a MECOM junction genotype

| Time | State | Cells | Informative reads | Mutation+ |
| --- | --- | --- | --- | --- |
| D0 | HSC-like | 143 | 6 | 3 |
| D0 | Progenitor-like | 281 | 32 | 22 |
| D0 | Monocyte-like | 214 | 1 | 0 |
| D113 | HSC-like | 29 | 0 | 0 |
| D113 | Monocyte-like | 78 | 0 | 0 |
| D171 | HSC-like | 63 | 1 | 1 |
| D171 | Monocyte-like | 15 | 0 | 0 |

##### *Reciprocal 57-gene reference comparison*

Let G be the fixed 57-gene eligible set, let R_BM3 and R_BM4 denote the two donor-specific normal developmental gradients, and let D_AML328 denote the original malignant primitive-minus-mature gradient on the stated signed response scale. The central excess contrast is a functional of D_AML328 and R_BM*, not a raw EVI1 count. Reference-module draws were generated from the 6,362-gene background under the recorded abundance/normal-gradient matching rule, separately with BM3 as discovery and BM4 as evaluation and with those roles reversed. This separation avoids using exactly the same donor to define and assess a reference gradient but does not create independent AML patients or eliminate all possible dependence between genes.

Eight original source metrics were reported: mean excess, fraction positive excess, mature-state mean residual and fraction positive mature residual, each under two donor-crossed reference constructions. The mean excess was +0.490085 and +0.468824, both above their recorded 97.5th null limits (+0.189135 and +0.245906). The mature residual was negative at both evaluations, −0.375349 and −0.301806; whether a negative residual itself is biologically decisive requires the intended directional alternative. Thus we distinguish a large gradient difference from a residual mature-state MECOM program and do not treat one as a surrogate for the other.

The observed ranks are empirical percentiles, not independently derived p values after adaptive gene eligibility. If the selection and matching algorithm looked at the same malignant gradient used for the final contrast, the percentile could be optimistically selected. The missing original matching code and detailed per-draw assignments therefore remain a limitation of independent replication. A stronger counterfactual must also preserve between-gene dependence, baseline expression, normal developmental slope and sensitivity to unrelated myeloid perturbations. These extra controls cannot be inferred from the 2,000-draw summary alone.

##### *External-only response estimands and strong predictive baselines*

For each line l and original arm a, the descriptive response is the unweighted mean of measured signed gene effects among genes belonging to that arm and passing source measurement eligibility in line l. Its denominator changes with the line and arm.

The equal-external-line statistic is $E_a=(1/3)$ sum over HNT-34, OCI-AML4 and UCSD-AML1 of the respective arm mean. For the recovered six-hour table, $E_{repressed}=+0.5506620006830208$ and $E_{maintained}=+0.05081714549101926$; their difference is +0.4998448551920016. The difference is not a pooled gene-level effect and cannot be assigned a p value by treating its 224/184 measured gene observations as independent biological replicates.

The original four-model fixed-common-subset arm contrast (+0.546 vs +0.139 log2 units) conditions on a different common-gene population and normalization method; it is not a numerical replication of the external-only all-measured-effects statistic. A full external-only test should first define the intersection of genes measurable in the three held-out models, preserve fixed arm labels, recompute line-specific normalized contrasts from raw replicated counts, and then enumerate treated/control label assignments under a valid joint null. The older figure contract reported a 2,400-allocation design but the exact output has not been recovered. The current manuscript makes no significance claim for that historical run.

The predictive benchmark must be kept independent from the aligned arm mean. A predictor can rank genes correctly while failing to improve absolute error. The original held-out prediction showed Spearman $\rho$ of 0.531, 0.552, 0.618 and 0.550 for HNT-34, MUTZ-3, OCI-AML4 and UCSD-AML1. Prediction MAEs were 0.620, 0.531, 0.573 and 0.551, versus zero-model MAEs of 0.700, 0.422, 0.683 and 0.673. MUTZ-3 therefore fails a simple zero-effect MAE baseline despite directional concordance. Reporting only correlations would obscure this negative result.

##### *Mutation-tracer observational bounds and sensitivity to background detection*

The AML328 baseline expression data give $p_{HSC}=73/143\approx0.51049$ for malignant-classified HSC-like cells, $p_{Mono}=16/214\approx0.07477$ for malignant-classified monocyte-like cells, and $p_{NormalMono}=7/79\approx0.08861$ for normal-classified monocytes. In a two-type representation with carrier fraction $\pi$, noncarrier detection $p0$, and carrier detection $p1$, the observed fraction is $p_{obs}=(1-\pi)p0+\pi p1$. If $p0$ and $p1$ are both unknown, infinitely many parameter triples fit the observed fraction. If $p1>p0$ and $p0$ is fixed to 7/79, then the monocyte point estimate $p_{obs}< p0$ has no positive-$\pi$ solution; that is a mathematical property of this particular fixed-background assumption, not evidence that all carriers are absent. The two fractions are statistically indistinguishable at the source count resolution, and state-dependent capture/background or sampling variation permits other constructions.

A sorting-only counterexample needs to state the noncarrier background and carrier expression assumptions explicitly. For instance, if $p1\approx0.51$ and $\pi\approx0.025$, then $p0\approx(0.07477-0.025\times0.51)/0.975\approx0.0636$. This background is numerically below the normal-classified monocyte estimate but is not excluded by the 7/79 denominator alone. It must not be promoted to an observed capture effect. If the carrier fraction is materially higher, a pure sorting model requires a correspondingly different carrier detection probability or background. Models that claim a $0.67\times$ globally lower monocyte capture despite higher monocyte total-UMI depth lack support from a library-wide depth mechanism; any differential capture explanation must be transcript- or state-specific and independently testable.

The clone-associated mutation calls do not resolve $\pi$. At diagnosis, only one of 214 malignant-classified monocyte-like cells was informative for the targeted expressed-mutation tracer and none had a called leukemia-associated mutation. That observation contains little information about the prevalence of direct inv(3) carriage. Across four timepoints the mutant cells are concentrated in the better-covered primitive/progenitor compartments. The as defined by the source malignant classifier remains a useful RNA phenotype but must not be relabeled as verified derivative genotype. The source-independent differentiation-with-FISH evidence in Smeenk et al. establishes the biological possibility of genotype persistence with EVI1 attenuation in a different experimental system; it does not supply the missing AML328 linkage.

#### 3.2 | Molecular and cross-layer validation details

##### *EVI1 protein sequence and isoform evidence*

The chromosome and RNA analyses motivate the question of whether different products alter the molecular interactions involved in MECOM regulation. Reference sequence mapping retained eight reviewed UniProt records and two literature-derived reconstructions. EVI1 reference Q03112-1 (corresponding to NP_001098548.2) contains 1,051 residues, with seven proximal and three distal zinc fingers and the PFDLT (553–557) and PLDLS (584–588) motifs. The longer MDS1–EVI1 reference is 1,239 residues. The RP9 sequence lacks nine residues; the +18 nucleotide insertion produces a six-residue FLLHTG insertion after residue 819 in the reconstructed 1,057-residue sequence. The Delta324 junction is provisional; conditional constructs remain separate from directly curated products. The amino-terminal PR region and RBBP4-associated interaction region are distinct from the local CTBP motifs. No patient protein isoform concentration, post-translational modification, or native complex was measured by this mapping.

The GSE190653 isoform perturbation dataset has one library per arm and dose is a potential confounder; the descriptive expression differences do not establish replicate-based differential expression. GSE42251 contains four libraries per arm in HeLa cells and did not establish a global wild-type versus Delta324 separation under the original analysis; lack of significance is not evidence of equivalence. GSE190652 supplies one peak set per tested isoform with incomplete overlap, not a replicated comparison of binding specificity. GSE202207 measures endogenous total EVI1 occupancy rather than +18-specific occupancy. The full analysis tables and negative results are retained.

##### *Structural calibration, peptide boundaries and dual-motif geometry*

###### *Test design*

The structural work asks whether the prediction system can recover experimentally known local interfaces before drawing conclusions from predicted EVI1 interactions. The experimental references include PDB 1HL3, 6BW3, 8ATI and 2OME. The 8ATI peptide is a RAI2 analogue, not native EVI1. Experimental copy-specific contacts, receptor construct mapping and artificially displaced controls provide calibration. Twenty-two planned Boltz prediction jobs were completed. A separate independent-model Chai run terminated with host memory exhaustion after diffusion and yielded no coordinates. Consequently no independent-model agreement is claimed. The structural confidence, predicted alignment error and interface scores are measures of model output, not equilibrium binding constants.

Initial seed-11 calibration recovered 96% of native contact residues in 1HL3 and approximately 89.7–92.5% in 6BW3; the corresponding 8ATI prediction recovered none. These variable calibration results motivate inspection of local geometry rather than relying on confidence alone. For EVI1, the 15-residue wild-type PLDLS context recovered 13 of 14 analogue reference receptor motif-contact residues in all three seeds, with local motif confidence 94.8–95.1. The more native 35-residue wild-type contexts recovered 0 of 14 and 1 of 14 in two matched seeds; confidence values fell to 40.94 and 35.03. The 35-residue mutant PLASS contexts recovered 0 of 14 and 5 of 14, with confidence 38.09 and 32.80. Receptor-aligned wild-type motif backbone RMSD between longer-context seeds was 13.71 Å, compared with 0.27–0.45 Å among short-context seeds. This failure is evidence of model sensitivity to the supplied sequence boundary, not evidence of absent EVI1–CTBP interaction.

The atomic audit measured the minimum heavy-atom distance to native CTBP2 V72 (construct residue 61). All three short wild-type models had their closest peptide atom within the five-residue motif (leucine at peptide position 9), at 3.48–3.57 Å. In every longer model the closest atom instead belonged to a flanking residue, at 3.42–3.74 Å; motif-specific distances ranged from 8.08 to 18.84 Å. A whole-peptide distance would therefore yield a misleading impression of preserved motif recognition. Figure 4 compares selected predictions on a shared receptor fit, orientation and scale; the unplotted short mutant remains in the all-model table.

Peptide-boundary comparison (Supplementary Fig. 5). Experimental CTBP2 and predicted peptides were aligned to the same receptor and viewed at the same scale. The 8ATI peptide is an analogue rather than native EVI1. Three short wild-type, two long wild-type and two long mutant predictions are shown.

##### *Necessary geometry of two motif sites*

Published functional work (Pastoors et al., Science Advances 2024, doi:10.1126/sciadv.adk9076) identifies PLDLS as the decisive motif in the tested transformation systems. The two candidate EVI1 motifs have 26 intervening residues. The geometric test does not override this single-motif functional result. We asked whether two template-derived motif placements on a CTBP2 dimer require a separation greater than the nominal extended contour of this sequence. Four deposited 2OME dimers and three analogue peptide templates from 8ATI were used, with 24 receptor fits over 330 shared observed alpha carbons (0.521–0.662 Å RMSD). Combining fits in both directions yielded 72 placements. These are nonindependent sensitivity configurations, not 72 experiments. The distance between the projected terminal alpha carbon of PFDLT (residue 557) and the projected initial alpha carbon of PLDLS (584) was 73.046–73.718 Å. The median was 73.411 Å. The nominal maximum extended contour of 27 alpha-carbon steps of 3.8 Å is 102.6 Å. The calculated separation is approximately 71–72% of this contour.

Thirty-six of 72 configurations avoided the defined less-than-2-Å clashes of motif backbone atoms with receptor heavy atoms; all avoided motif–motif backbone clashes. The remaining configurations were not omitted. This test does not establish a realistic linker path, repacked EVI1 side chains, NAD compatibility, energetic feasibility, probability of simultaneous binding or stoichiometry. The actual EVI1 linker was not modelled. The result establishes only a necessary geometric constraint conditional on the chosen receptor and analogue motif templates. Supplementary Fig. 2 illustrates that argument and its sensitivity to placements. The separate earlier direct 8ATI assembly calculation gave 72.416 and 72.616 Å for two directed assembly geometries; those are a different template set and are not pooled with the 2OME projection results.

Dual-motif rendering technical notes (Supplementary Fig. 2). Actual experimental CTBP2 receptor coordinates and projected analogue motif backbones, not an experimentally observed EVI1 complex. Seventy-two directed template placements comprise four dimers and three peptide templates. The linker is not reconstructed; 27 alpha-carbon steps at 3.8 Å define a nominal extended contour. Clashes use a less-than-2-Å backbone/receptor-heavy-atom criterion. Molecular traces are coordinate-derived representations; labels and plots are editable in the accompanying vector file.

##### *Splice-junction counts for the +18 event*

The established SF3B1-associated EVI1 +18 event motivated re-examination of GSE187356 isogenic K562 wild-type and K700E junction counts. Negative-strand event coordinates were reconciled with reference sequence, and the source files were recovered by GSM prefix. Canonical and +18 junction counts were 28/0 and 28/0 in the two wild-type samples, and 7/1 and 4/1 in the two mutant samples. The mutant event denominators of eight and five fall below the previously specified minimum of ten. Each mutant had one read supporting the exact event, a weak junction observation, not a reliable quantitative genotype contrast or protein measurement. No pooled read-level significance test is interpreted as patient-level evidence. The GSE85712 human MDS matrix uses a two-column consolidated junction convention. The independently calibrated interval convention and recovered human results are detailed in S11. The original recovery scripts and tables are preserved.

The supplied processed tables and coordinates support the displayed panels. The data-availability statement describes the source material and access conditions. The figures are coordinate-derived and not a ray-traced experimental EVI1 complex. Source-based experimental calibration is distinguished from template projection and predicted geometry throughout.

Derivative-phased DNA, RNA and protein measurements would distinguish regulatory and protein-level mechanisms. The cell-line response comparison alone does not predict patient-specific phenotypes.

#### *Testing linked chromosome, RNA and response observations*

##### *Breakpoint and transcript reconciliation*

The original 33-case series reports 26 EVI1-only, four dual-positive and three dual-negative RNA calls. The source prose identifies 23 breakpoint-localised cases: six downstream of EVI1 (all EVI1-only), two upstream of MDS1 (one dual-positive and one dual-negative) and 15 between the promoters. The recovered row ledger contains 22 table-resolved cases (18 EVI1-only, two dual-positive and two dual-negative). We treated the 23/22 discrepancy as unresolved; it is not a licence to assign a breakpoint to a patient from its transcript state. The 12 feasible aggregate tables are obtained by allowing zero to three dual-positive and zero to two dual-negative calls in the 15-case inter-promoter group, assigning the remainder to EVI1-only, and checking that the unresolved 10 cases account for the residual cohort totals. This gives 10–15 EVI1-only and 12–15 MDS1-EVI1-negative calls. Under the stronger unverified nesting assumption, each of the 11 unresolved case rows is allowed to be the extra case in the prose group. The corresponding inter-promoter counts are 12–13 EVI1-only and 13–14 MDS1-EVI1-negative. These are identified sets conditional on source constraints, not confidence intervals, probability distributions or validation of the nesting assumption. The 33 cases in the published source and the 31 study–patient entries in the structural atlas are not joined by partner or position. Source: Ottema et al., Blood 2020;136:224–234, doi:10.1182/blood.2019003701; source author thesis chapter 2 provides the aggregate prose and named upstream cases. Complete case-specific breakpoint assignment remains unverified.

##### *Calibration of human splice-junction coordinates*

We derived unique intron intervals between adjacent exons from the original hg19 UCSC RefSeq annotation of MECOM. The event of interest and intervals sharing its relevant acceptor or donor were excluded, as were introns 30 bp or shorter. Across 21 distinct control introns in nine human specimens (189 specimen–intron opportunities), the unshifted 0-based interval representation matched 189 rows, including 82 with nonzero counts (184 total supporting reads). No rows matched any of the eight competing combinations of −1, 0 or +1 endpoint offsets. We therefore counted the exact negative-strand event at chr3:168810890–168812863 and the alternative at chr3:168810908–168812863 (source interval notation; equivalent STAR inclusive starts 168810891 and 168810909). The two target rows are present in all nine human files. The coordinate calibration is independent of the target event, but does not substitute for read-level remapping. The source reports unique junction-supporting counts from STAR. Reference annotation: UCSC Genome Browser, hg19 RefSeq (https://genome.ucsc.edu/).

##### *Human sample-level event counts*

The canonical/alternative counts in the nine specimens, in source sample order, were 0/0, 0/0, 8/2, 0/0, 1/0, 1/0, 1/0, 1/0 and 0/1. The two alternative-positive specimens both have reported K700E mutations (GSM2282083 and GSM2282089). The first reaches the ten-read minimum; its observed fraction is 2/10. The second has a single read and is not quantitatively eligible. Three specimens have no event coverage, and none has 30 or more reads. There is no patient-level genotype contrast of adequate precision; no pooled read-level significance test is appropriate. The source does not establish the rearranged MECOM status of these MDS samples. This reanalysis supplies direct RNA junction observations, not newly discovered splice biology or a measured protein isoform. Source: GSE85712, Obeng et al., Cancer Cell 2016;30:404–417, doi:10.1016/j.ccell.2016.08.006.

##### *Prediction by shared chromosome class*

The four 6 h responses are from the same study, GSE284558 (Fleming et al., Blood 2025;146:3019–3035, doi:10.1182/blood.2025028954). The three rearranged lines are MUTZ-3, UCSD-AML1 and HNT-34; OCI-AML4 has high *MECOM* expression and a KMT2A fusion background; its parental chromosome-3 architecture is complex and it is not a clean normal-chromosome-3 control. The 101 common signature genes are fixed across the lines. For each held-out rearranged line, we compared the per-gene average of two same-class training responses with the averages of each of the two possible mixed pairs. Under median-ratio normalisation, the same-class minus mean mixed-pair errors for MUTZ-3, UCSD-AML1 and HNT-34 are −0.0404, +0.0215 and −0.0254; under library-size normalisation, −0.0085, +0.0196 and −0.0517. Negative values favour same-class prediction. The all-three training average has lower error in five of six comparisons; HNT-34 under library-size normalisation is the exception. Reassigning the singleton to each line in turn is a descriptive sensitivity analysis, not a randomised test of cytogenetic status. Under library-size normalisation, making HNT-34 the singleton yields an apparent −0.0233 improvement, exceeding the actual partition’s −0.0135. The gene-specific errors are dependent within a model; no gene-resampling p value is interpreted as independent evidence of architecture effects.

##### *Why the full causal chain is not identified*

A model with four cell-line indicator variables has rank four; appending the vector (1,1,1,0), denoting the three rearranged models versus OCI-AML4, leaves its rank unchanged. Consequently a chromosome-class coefficient cannot be separated from unrestricted line-specific effects. Additional biological replicate cultures improve the response estimates but do not create new derivative identities. The available case ledger links reported structure and RNA calls within cases, the human splice data link reported SF3B1 genotype to RNA junction counts, the molecular predictions link an input peptide sequence to model geometry, and the degradation experiment links intervention to response within a cell line. None provides all these measurements in the same derivative-bearing cell or patient. This is an empirical design constraint, not evidence that architecture has no biological effect. A discriminating future experiment would require multiple independent backgrounds per architecture or controlled isogenic rearrangement or product contrasts, quantitative RNA and protein measurements, and comparable cell states. The existing 31-entry atlas and the 33-case RNA series remain source-distinct.

*Testing the links from chromosome structure to RNA and response*

a, Exact feasible counts of EVI1-only calls among the 15 reported inter-promoter breaks under the aggregate constraints and the unverified 22-plus-one nesting assumption. b, Observed source junction counts from the nine human MDS specimens (GSE85712); three have no event coverage and only one meets the ten-read threshold. c, Held-out 6 h responses in three rearranged cell lines, using the fixed common 101 genes. Green circles represent the same-class training pair, ochre diamonds the mean error of the two mixed pairs, and vertical black marks the mean response from all three training lines. These panels represent three different evidence systems, not one linked patient cohort.

#### 3.3 | Paired-assay sensitivity

*Comparison of karyotyping with SNP 6.0 array measurements*

In the 44-state representation table 177 karyotype-positive patient-state records had 79 same-direction SNP6 representations. This is a count of states, not patients. The 20 chromosome-scale SNP6-conditioned records all matched whole-chromosome karyotype status; the separate −7 forward table contains 15/21 same-direction cases. A different −7 abundance-eligible subset contains 11/16 concordant records. The estimates refer to distinct eligibility criteria. The abundance slope is calculated after centering both outcome and continuous abundance within signed state; An independent replay reproduced the slope, leave-one-state-out bounds and counts. The patient-cluster bootstrap (10,000 draws) and within-state permutation (100,000 draws) were recomputed independently, as described below. The updated bootstrap interval is 0.3074–0.9444 and the conditional permutation probability is 1.99998e−5. The preceding historical calculation used the same input but a different random-number sequence; its interval was 0.3045–0.9448. This analysis used corrected multiplicity grammar (two added observations), not the superseded 0.58865 slope. Assembly adjudication favored hg18 over hg19/hg38 (0 versus 3 and 6 coordinate violations across 22 chromosomes); Chromosome-length coverage does not establish probe-level detection. Raw segmentation and ISCN parser replay, event-scale legacy provenance were not included in this comparison. This is an empirical example of modality-conditioned representation, not a MECOM-specific result.

#### 3.4 | Reproducibility of numerical results

Independent linear-fractional optimization, transformed to a standard linear program, and direct discrete enumeration agree at all 14,726 confirmation allocations (maximum absolute difference $1.249 \times 10^{-16}$). The 67/75/84 strict minima are exact for the original partition and correct positive confirmations. Alternative labels and erroneous-confirmation budgets change these minima. No new junction calls were made.

The original 2,000 null draws per normalization match each of 101 common genes to a background gene from the 100 nearest by mean normalized expression across four models, without reuse and preserving the arm assignments. Observed raw arm separation was 0.680214 and 0.684664; null upper 97.5th percentiles were 0.119929 and 0.120108; neither had an exceedance (plus-one probability 1/2001). This does not match detection fraction or variance, reselect M173, or normalize protein target engagement. The original T and D contrasts remain separate estimands.

The receiver–RNA join explicitly links two cases upstream of the MDS1 promoter (one dual-positive and one dual-negative); 31 remain unassigned. Cell-level concordance and all-autosome candidate controls reproduce the observations reported in the main text. These are descriptive RNA data, uncorrected for ambient RNA and ASE. The M173 matched interval crosses ±0.05; no equivalence claim is warranted. The P2 confidence-selection decomposition independently reproduces the original result.

#### 3.5 | Historical canonical rearrangements and monosomy 7

They use distinct units from the Mitelman Database, not independent replication cohorts. The original comparator-level records and complete first-investigation case table were unavailable for independent replay. Therefore the following is an aggregate-level account, not a replayable case-level analysis; these numbers are not used to establish a new population prevalence, an independent mechanistic association, or an adjusted clinical effect.

**Supplementary Table 13:** Canonical cytogenetic investigations and monosomy 7

| Canonical investigation category | Investigations | Exact monosomy 7 | Fraction |
| --- | ---: | ---: | ---: |
| inv(3)(q21q26) | 574 | 253 | 44.1% |
| t(3;3)(q21;q26) | 239 | 110 | 46.0% |
| Total | 813 | 363 | 44.6% |

Historical association design: condition on reference publication; classify canonical configurations from ISCN; distinguish exact whole-chromosome loss from del(7q); compute a Mantel–Haenszel common odds ratio from reference-specific two-by-two tables. The reported value was 3.91 across 150 informative publications. A 10,000-draw fixed-margin stratified randomization was performed in the original analysis. Investigation counts are not verified unique-patient counts. The required reference-specific comparator cells and randomization outputs are absent; no new OR or uncertainty is computed from the aggregate counts.

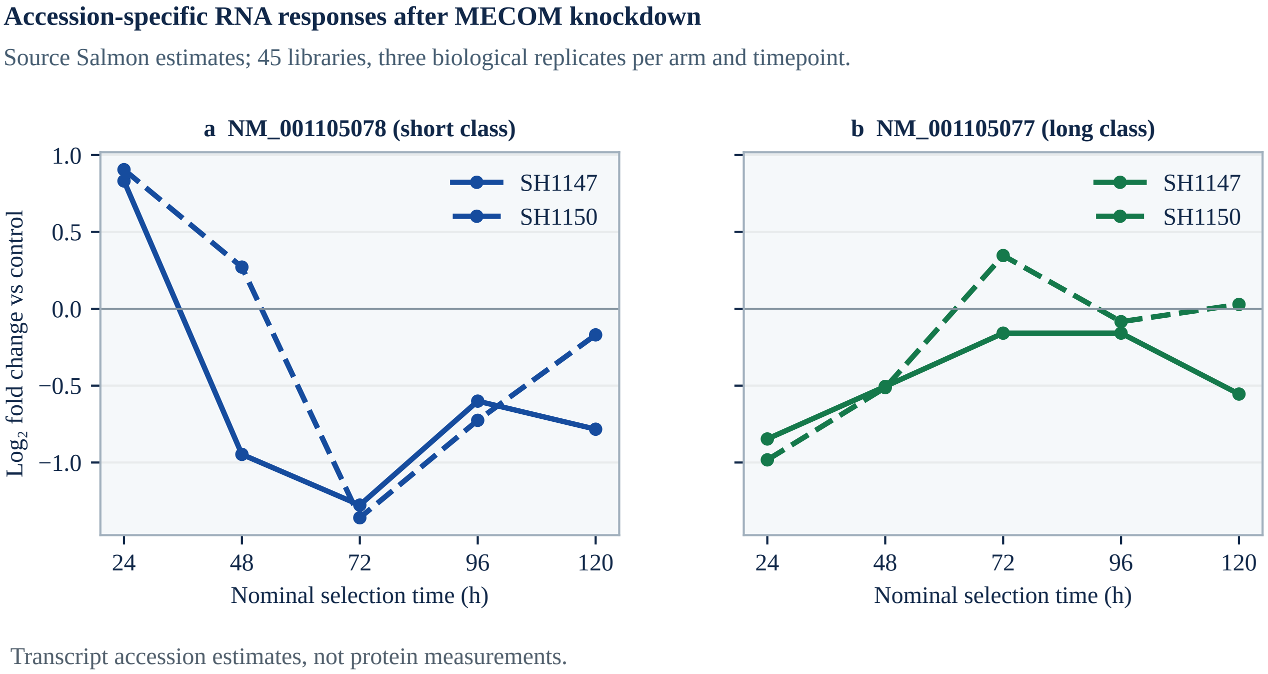


Supplementary Fig. 1. Accession-specific RNA response. The ten points per accession are two hairpin-by-five-timepoint contrasts of replicate-median Salmon TPM against corresponding control medians. Source: GSE286032; 45 libraries. These are estimated transcript abundances, not measured protein forms. NM_001105077 does not identify a complete PR domain; NM_004991 is the canonical full MDS1–EVI1 transcript.

#### 3.6 | Additional molecular and cellular figures

#### 3.7 | Supplementary Fig. 3: Reference EVI1 domains and peptide models

### 4 | Part III. Extended empirical results and measurement robustness

#### 4.1 | Structural source inventory

The available registry includes 47 source-supported numeric GRCh38 positions for plotting (including one literal fractional source position). The historical aggregate conversion record is not enough to reconstruct every individual final coordinate; only individually supported conversions enter a new coordinate-specific analysis. This prevents numerical precision from exceeding physical assay precision. In the BMA7 paired OGM and targeted Cas9-long-read source, the reported MECOM-side coordinates differ by 5,476 bp in the native reference convention. That difference matters if a proposed model depends on a capture radius or an enhancer contact over smaller distances.

Two nominal neighborhoods of reported positions recur near GRCh38 169,052,490 and 169,165,150–151. They are useful candidates for careful reconstruction, not proof that separate cases share the same nucleotide adjacency. A source study may report an interval boundary while another reports an actual sequence join. Apparent agreement across methods is not automatically independent replication of a molecular event. We preserve method, assembly, coordinate semantics, patient, source, derivative and event membership in the structural registry.

#### 4.2 | Transcript calls

The historical analysis classified 22 of 33 cases as structurally resolved. The primary report separately described 23 mapped MECOM-region breakpoint positions: 15 between the MDS1 and EVI1 promoters, six downstream of EVI1 and two upstream of MDS1. A breakpoint position is not a patient. The complete case-to-position crosswalk is unavailable; the 22 resolved cases and 23 positions are neither disjoint groups nor additive denominators. Two cases assigned to the upstream category had different RNA outcomes. Thus the promoter interval, by itself, cannot specify the regulatory consequence. Adversarial recoding of the qualitative RNA labels shows that at least ten changes among 33 cases would be required to remove the strict majority of the dominant category. This is a deterministic robustness calculation, not a model of actual assay error.

The clinical significance is not that the historical RNA assays are unreliable. They measure precisely defined transcript targets. The significance is that even a frequent recurrent RNA pattern does not imply one universal protein product or one molecular dependency. A negative assay for MDS1–EVI1 cannot rule out every PR-domain-containing product; a positive EVI1 assay may encompass different transcript accessions, splice forms or fusion products. For example, SF3B1-associated EVI1 mis-splicing can produce a functionally altered six-amino-acid insertion [38], demonstrating why coarse transcript-class convergence does not establish proteoform equivalence. Protein measurements and their assay targets are needed to distinguish them.

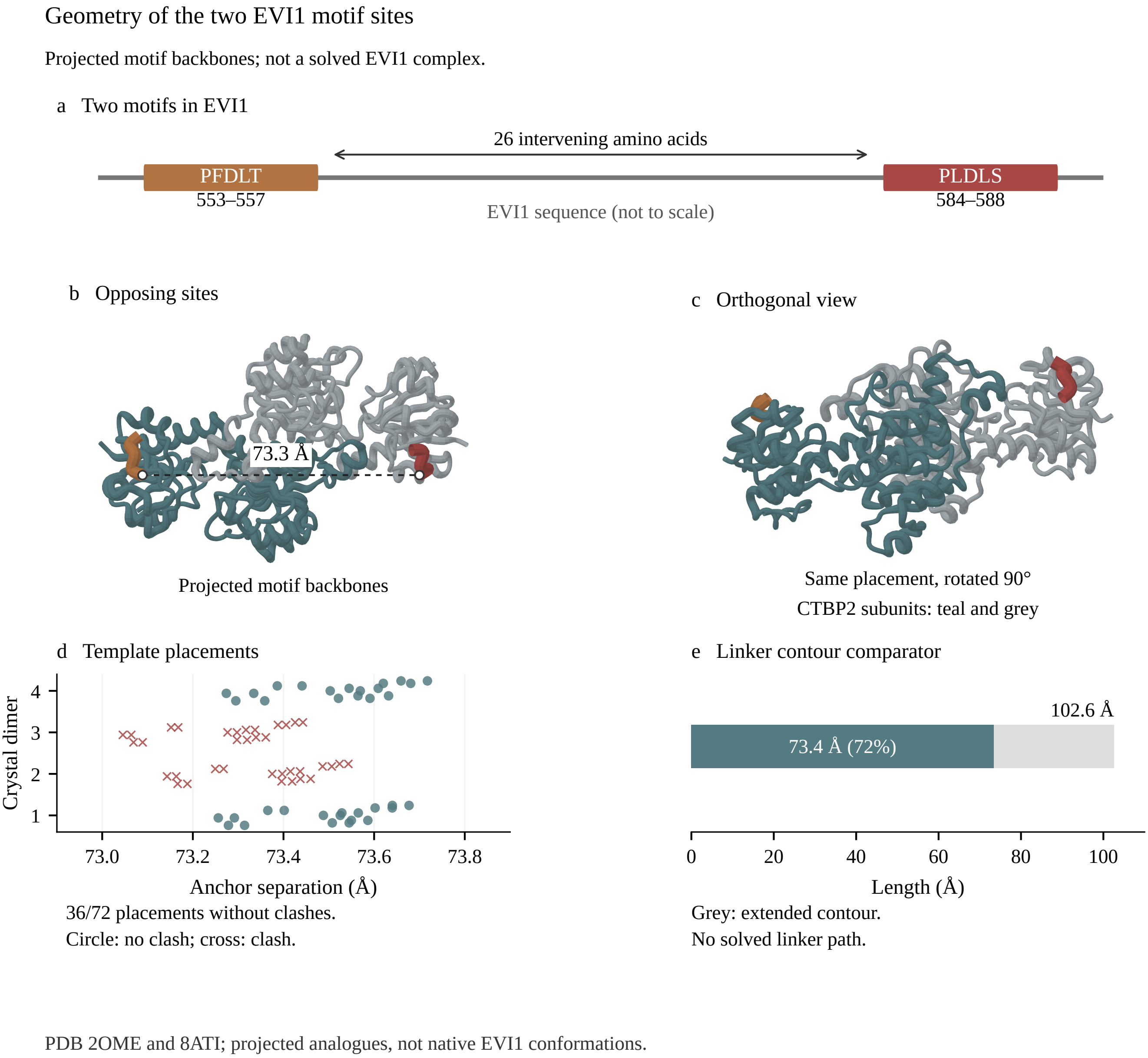


Supplementary Fig. 2. Coordinate-derived CTBP2 dual-motif geometry. Experimental CTBP2 dimers (PDB 2OME) and analogue motifs from PDB 8ATI are used in 72 directed template placements; 36 avoid the receptor clash criterion. The displayed motif backbones are projected from the analogue, not native EVI1 or an experimentally resolved EVI1–CTBP2 complex. The interval between the candidate EVI1 motifs contains 26 intervening residues. The nominal extended contour is a geometric comparator, not a solved linker.

#### 4.3 | Perturbation transfer

Values are mean direction-aligned log2 fold changes, with the maintained arm sign reversed so that positive values indicate agreement with its fixed response. The two fits are not averaged because eligibility and implementation differ. In MUTZ-3 at 24 h, the released-minus-maintained difference becomes negative in both fits (−0.157 and −0.120). The older time-series comparison also showed later strengthening of the maintained arm (+0.402 median-ratio, +0.268 library-size from 6 to 24 h). This supports a later strengthening of the maintained arm in MUTZ-3, not a universal early-versus-late mechanism or amplitude difference in all four lines.

The assays reported by Fleming et al. are asymmetric across these models. The recovered figures and legends document viable-cell counts in MUTZ-3 and HNT-34, Annexin V in HNT-34, CD34 in MUTZ-3 and UCSD-AML1, CD14/CD15 in MUTZ-3, and EdU/PI in MUTZ-3 and UCSD-AML1. Absence of a documented assay is not evidence of absence of the corresponding event. MUTZ-3 also initially proliferates and ultimately dies in culture after MECOM depletion. Thus a cell may transiently differentiate and then die, while another may die before differentiation is detected. The two reported phenotypes need not be mutually exclusive terminal outcomes. This is not a technical objection to the primary papers, which answer their own biological questions; it defines the narrower question that our comparative reanalysis can address.

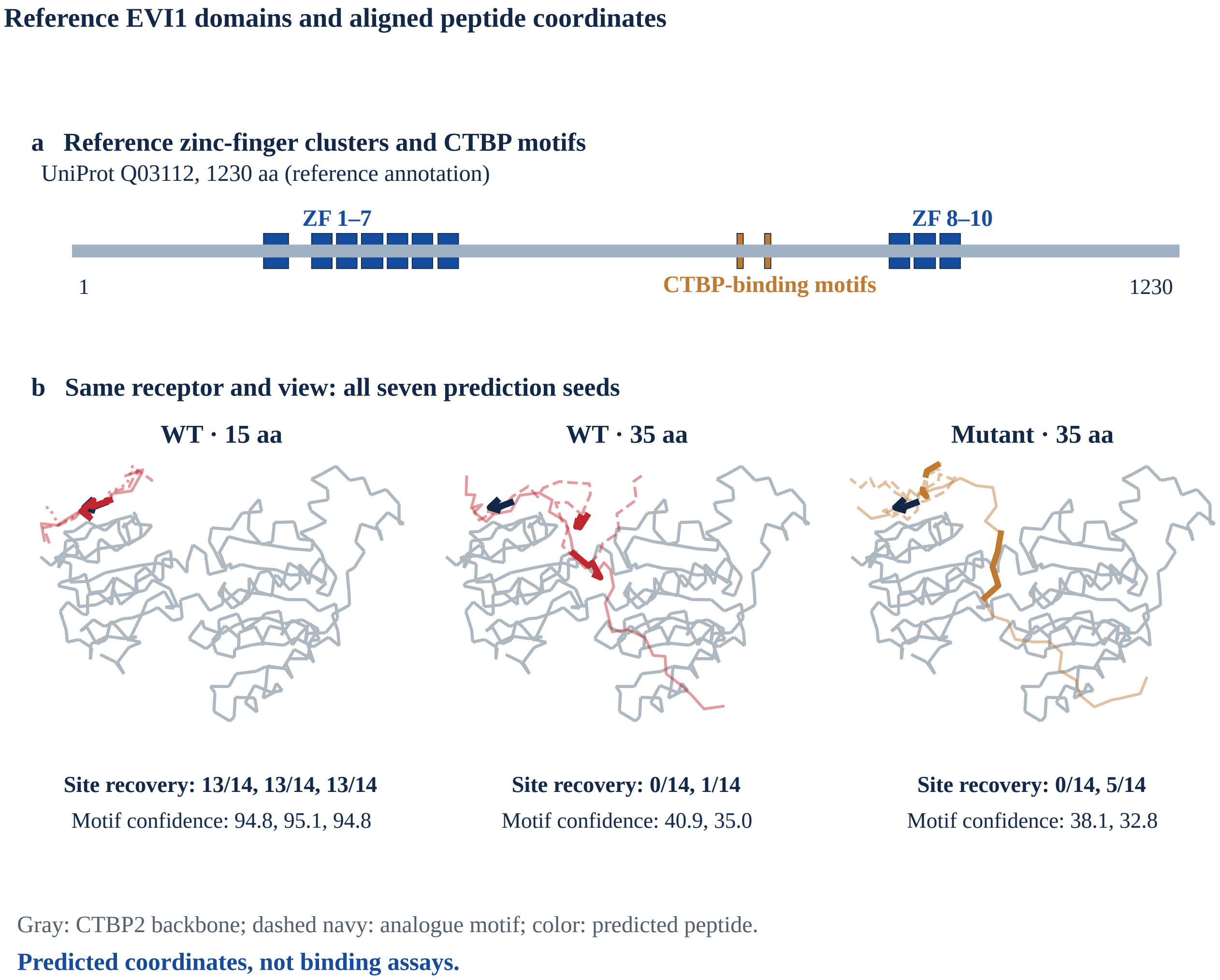


Supplementary Fig. 3. Reference UniProt Q03112 features and experimental CTBP2 receptor with seven aligned predicted peptide C-alpha paths. Reference annotations are not inferred fusion proteins. The displayed models are the same seven predictions as Supplementary Fig. 5, rendered in a separate view; no independent experiment is implied.

#### 4.4 | Single-cell measurement

If cell $i$ has $N_i$ total observed UMIs and $K_i$ MECOM UMIs, the exact expected detection probability after without-replacement rarefaction to $d$ observed molecules is

$$1 - \frac{\binom{N_i - K_i}{d}}{\binom{N_i}{d}}, \quad N_i \geq d.$$

This is an expectation under subsampling of the observed RNA library, not a simulation or measurement of absolute transcription. At $d = 1{,}000$, all the relevant HSC-like and monocyte-like cells in this comparison were eligible.

A reference-phase test provided an important boundary on interpretation. Of nine candidate loci, seven matched a phased GRCh38 population reference panel. None of 5,096 reference chromosome copies carried the complete proposed retained allele pattern. This finding does not exclude a patient-specific haplotype; it does prevent treating the entire proposed pattern as established phase. We retain the observation of distributed allelic concordance, without calling shared homolog identity or an individual-cell DNA copy number.

Selective depletion remained present when monocytes were split according to availability of non-ACTB candidate alleles. The covered and uncovered normal-labelled monocyte subsets (21 and 52 eligible cells) had other-autosome-centered chr7 log2 ratios of −0.720 and −1.037, respectively, and both ranked first. Early erythroid subsets (16 and 26 cells) yielded −0.607 and −0.746. This implies that the expression deficit is not limited to cells with informative allelic observations. The two measurements both derive from RNA, however; their agreement supports a chromosome-abnormal population hypothesis rather than directly confirming monosomy 7. The normal-labelled state does not establish normal morphology or an absence of leukemia.

#### 4.5 | External AML

The analysis was performed for all eligible patient/state contrasts and 15 additional markers. At 4,000 counts A.1 showed larger gradients for CD34 and SPINK2 than for MECOM, demonstrating that developmental gating is not specific to MECOM. B.4’s healthy-labelled comparison had a larger gradient than its leukemic-labelled comparison, and A.1 lacked an adequate within-patient healthy comparison. We therefore do not claim a universal disease-amplified gradient. The observed gating is context-dependent; the disease-specific consequence arises when the marker is used to infer a defining genomic lesion. The cytogenetic diagnoses of A.1, B.3 and B.4 were not independently resolved, so these are external expression-discovered candidates rather than validated *MECOM*-rearranged replication cases.

#### 4.6 | Regulatory composition

A bulk-like score can change simply because the mixture of cells changes. Let $w_t$ represent the measured state mixture and $x_t$ the state-specific expression profiles at time $t$. For any fixed score function $S(w, x)$, the exact two-order (symmetric) decomposition from time 0 to $t$ uses the two contributions

$$D_w = \frac{1}{2}[S(w_t, x_0) - S(w_0, x_0) + S(w_t, x_t) - S(w_0, x_t)],$$

$$D_x = \frac{1}{2}[S(w_0, x_t) - S(w_0, x_0) + S(w_t, x_t) - S(w_t, x_0)].$$

Then $S(w_t, x_t) - S(w_0, x_0) = D_w + D_x$. The identity follows by cancellation; it is valid for nonlinear scores as well as linear means. It is a descriptive allocation for specified counterfactual recombinations of expression profiles and weights. It is not an estimate of the causal effect of inducing differentiation. In the two-compartment score, the mixture represents an RNA/UMI contribution rather than simply a cell proportion. It must not be interpreted as a biological clone fraction.

A component can exceed 100% of the net change when the other component has the opposite sign, just as two opposing forces may yield a small net displacement. In the new six-state arithmetic decomposition of the direct MECOM detection fraction, the overall proportions were 35.64%, 57.55%, 20.26% and 45.96% on days 0, 29, 113 and 171. The corresponding occupancy contributions to net change were 73.72%, 65.71% and 109.30%, respectively. The different percentages are not a contradiction: the former is a particular nonlinear gene-set score and the latter a direct detection fraction with a different state representation. Measured composition explains much of the net change under both specified definitions, conditional on source labels and their respective mixture metrics; within-state changes are nonzero. The RNA-weighted decomposition is not a cell-fraction decomposition, and classifier independence remains unverified.

#### 4.7 | Verification design

At diagnosis, alternative cross-validated state labels derived without MECOM and the 173-gene programme retain substantial raw detection gaps (40.1 and 40.5 percentage points under kNN and nearest-centroid predictions). They change the genotype verification burden: 94 and 110 successful confirmations are required for a strict ten-point certificate, versus 84 using deposited labels. These are robustness tests of the expression-defined partition, not validation against genotype. The proposed 45/39 allocation reaches ten points in only 27% of 2,000 vote-sampled relabelings. The cell-state classifier and assay must therefore be fixed before final sample-size design.

#### 4.8 | Additional sensitivity analyses

#### 4.9 | Paired-assay regression and resampling

The original patient-state table (provided in the accompanying analysis data) contains 118 observations from 48 patients across 35 represented signed states. The primary state-centered least-squares slope is 0.5538163988760746. We independently resampled 48 patient clusters with replacement for each of 10,000 draws, retaining multiplicities and recomputing within-state means. The percentile interval was [0.307391, 0.944382]. A separate conditional diagnostic shuffled the binary same-direction endpoint within each signed state 100,000 times (seed 170818), yielding a two-sided plus-one probability of 2/100001; the null central 95% was [−0.262031, 0.265148]. This permutation does not preserve within-patient outcome dependence and is not the primary patient-cluster uncertainty analysis. The bootstrap used seed 170817.

A state-indicator OLS model gave patient-cluster robust SE 0.159233 and normal-approximation interval [0.241726, 0.865907]. For a binary-link sensitivity, a working-independence logistic GEE included signed-state fixed effects and patient-cluster sandwich uncertainty; states without both outcomes were excluded to avoid constant-state separation. It converged on 75 observations in 11 states, 44 patients: coefficient 4.745777 per unit metaphase abundance (SE 1.127102), OR per 0.10 = 1.607335 (95% interval 1.288746–2.004682). This is an informative-state sensitivity rather than a new primary population. A minimum 20-metaphase threshold gave 108 records, 42 patients, 34 states, slope 0.485021; all 118 original records had at least 15 metaphases. At 25, only one record remained, so no slope was estimable. The analysis did not select cases conditional on positive SNP6 outcome, because that would remove the variation to be explained. The forward and reciprocal analyses have different, deliberate conditioning rules. Culture duration and raw array segmentation remain unavailable.

#### 4.10 | Positional-resolution sensitivity and heterogeneous transcript calls

For each original source GRCh38 numeric boundary, we used the fixed interval $I = [169150000, 169270000]$ and an assumed symmetric bound $e = 0, 1, 5, 10, 20, 40$ or $60$ kb. A record is guaranteed inside $I$ if its entire $[p-e,p+e]$ interval lies inside $I$;

it is possibly inside if the intervals intersect. We did not infer error widths from the platform name or pool measurement types as equivalent. The 18 Salcedo-Porras numeric boundaries have 6/18 inside at $e=0$ and 3–6/18 compatible at $e=40$ kb. The 22 MEASURE numeric boundaries have 5/22 inside at $e=0$ and 2–5/22 at $e=40$ kb. These counts include multiple boundaries per case/event; they are not the independent local-opportunity test of 6/12 or the selected six primary WGS comparison. The envelope does not establish a resolution-adjusted hotspot P value. Its purpose is to show the uncertainty that follows from coordinate precision without inventing a probability kernel.

For the 33 reported transcript calls, at most $m$ arbitrarily incorrect case classifications imply that the true EVI1-only count is bounded below by $\max(0,26-m)$ and above by $\min(33,26+m)$. At $m=9$ the lower count remains 17; at $m=10$ a strict majority is no longer guaranteed. This simple finite-census envelope is not a calibrated estimate of assay sensitivity or specificity. The case-prefix group and individual call tables remain intact; no missing derivative–RNA crosswalk is imputed.

#### 4.11 | Confirmation errors and attempts

For the fixed diagnostic partition the HSC-like RNA-positive stratum has 73 cells, with 70 RNA-undetected HSC-like cells; the monocyte-like RNA-undetected stratum has 198 cells, with 16 detected monocyte-like cells. If $a$ and $b$ accepted positive junction calls contain at most $E$ erroneous positives combined, then the lower detection contrast is the minimum over nonnegative integer $eH,eM$ with $eH+eM \le E$ of $\max(0,a-eH)/(\max(0,a-eH)+70) - 16/(16+\max(0,b-eM))$. Monotonicity permits using the full error budget. Exhaustive enumeration over $a=0,\ldots,73$ and $b=0,\ldots,198$ gives the following minimum accepted-positive totals and one optimal allocation per error budget; these are not counts of attempted genotypes.

**Supplementary Table 14:** Error-aware junction confirmation

| Maximum erroneous positives | Strict gap >0 | Strict gap >5 pp | Strict gap >10 pp | One allocation for >10 pp (a,b) |
|---:|---:|---:|---:|---:|
| 0 | 67 | 75 | 84 | 44,40 |
| 1 | 68 | 77 | 85 | 45,40 |
| 2 | 70 | 78 | 86 | 46,40 |
| 5 | 73 | 81 | 90 | 45,45 |

Positive-only identification does not use a negative call to rule out carriage. False negatives, heterogeneous detection probabilities and dependence affect the attainable number of accepted positives and thus the probability of reaching the required allocation. They cannot be substituted by fractional confirmed-cell counts in a deterministic guarantee. An external validation of positive-call error and an independently fixed prospective state partition are required for operational planning. No new junction confirmations were performed.

#### 4.12 | Independent lineage sensitivity and evidence linkage

#### 4.13 | Cohort relationships

The following evidence units are not pooled across assays. A source-patient overlap is counted only when directly documented. Unresolved cross-study identity is not evidence of distinct individuals.

**Supplementary Table 15:** Relationships among clinical and molecular datasets

| Source | Unit | Direct linkage available | Missing link |
|---|---|---|---|
| MEASURE / optical mapping / targeted refinement | 66 chr3 boundary records, 31 study–patient entries | Reported structural configuration and assay type | Uniform nucleotide breakends, full transcript and cellular linkage |
| Atypical transcript series | 33 source cases | Source RNA classes; two explicit receiver–RNA links | Complete phased derivative–RNA crosswalk |
| MUTZ-3 / acute-degradation | 45 and 28 libraries respectively | Within-model intervention and RNA response | Matched protein engagement and patient transport |
| CTBP2 structural analyses | Experimental templates and prediction seeds | Coordinate-derived model comparisons | Native EVI1 complex validation |
| TCGA-LAML | 200 paired cases; 118 eligible observations | Patient-state paired assays | Culture/purity covariates, uniformly reprocessed arrays |
| AML328 | One patient, four timepoints, 6,405 cells | Cell barcodes, RNA, expressed mutation tracers, diagnostic RNA alleles | Same-cell MECOM DNA junction |

**Supplementary Table 15:** Relationships among clinical and molecular datasets

| Source | Unit | Direct linkage available | Missing link |
| --- | --- | --- | --- |
| CloneTracer / MutaSeq | Separate AML studies | Published clone assignments; MutaSeq direct nuclear/mitochondrial RNA variant evidence | Confirmed MECOM derivative linkage |
| Published scNOVA/CITE-seq [48] | HIAML85 and CK397 | Structural and expression observations from corresponding patients | Same indexed cell junction–RNA linkage in our target comparison |
| Published Smeenk et al. [13] | Canonical MECOM AML and MUTZ-3 | Differentiation fractions and EVI1 output | Direct linkage to AML328 cells |

The published studies are independent published observations. The studies do not establish patient-level linkage across all assay modalities.

#### 4.14 | Lineage reassignment and confirmation requirements

The methods in the main article define the broad reference classifier. All 24 donor-state holdouts were assigned correctly under each feature-set size; this is a pseudobulk check only. The stable counts are 1,019/1,094, 1,764/1,880, 1,985/2,029 and 1,336/1,402 for days 0, 29, 113 and 171. The reference centroids and cell assignments were retained for the analysis. A normal source label is not a DNA-verified normal genotype. For the allele comparison, candidate loci and orientation are unchanged; all 21 originally informative source monocytes retain monocytic identity. Only 6/18 original erythroid cells retain erythroid identity across all three sizes (9/18 at 60). No allelic genotypes are imputed from the reassigned classes.

**Supplementary Table 16:** Developmental reassignment and genotype verification

| Day | Original HSC-like / monocyte-like positive confirmations (0/5/10 pp) | Stable broad primitive / monocyte positive confirmations (0/5/10 pp) |
| --- | ---: | ---: |
| 0 | 67 / 75 / 84 | 128 / 147 / 167 |
| 29 | 26 / 37 / 48 | 43 / 69 / 98 |
| 113 | 11 / 12 / 14 | 19 / 22 / 25 |
| 171 | 2 / 3 / 4 | 2 / 5 / 9 |

For the broad partition, if $A$ is the number of detected primitive cells, $H$ the number of undetected primitive cells, $M$ the number of detected monocytes and $B$ the number of undetected monocytes, enumerate $1 \le a \le A$ and $1 \le b \le B$ with $a/(a+H) - M/(M+b)$ strictly exceeding the specified threshold. The minimum $a+b$ is recorded with the lexicographically first minimizing allocation. At day 0, $(A,H,M,B)=(219,204,20,226)$, and the strict 10-point minimum is 167 (91,76). These quantities change because broad primitive includes progenitors and stable subsets differ, not because the theorem changes. Error budgets remain conditional on calibrated positive confirmations. The original fine partition and associated error-budget curves are preserved.

Matched broad-lineage M173 comparisons used 82 cells on support, seven strata, overlap weighting. Detected-minus-undetected signed score was +0.027465, maintained +0.028456, released +0.000991. Day 0 and day 29 signed contrasts were −0.172234 and +0.123150. This sensitivity does not establish equivalence. All cells and strata, including those outside common support, are included in the data tables. No raw ambient correction or same-cell DNA validation was performed.

#### 4.15 | Additional paired-assay sensitivity and molecular calibration

The original 118 observations were refit with log total metaphases as a covariate. State fixed effects and patient-cluster sandwich intervals were used for the linear probability model, and working-independence binomial GEE for outcome-variable states. Adjusted slope 0.556334 (0.241076–0.871591), OR per 0.10 fraction 1.601909 (1.286659–1.994400), and adjusted slope 0.503967 in the $\ge 20$ subset. No $\ge 30$ records were eligible. No new raw segmentation or unmeasured purity adjustment was performed. The original endpoint and all inherited uncertainty analyses remain unchanged.

The experimental 8ATI native-analogue predictions recovered zero contacts at 4 Å, unlike the 1HL3 and 6BW3 calibrations. The prediction comparison should therefore be read as input-boundary dependence within this system, not a demonstration of native binding failure. independent engines and native-analogue re-sampling have not been executed in this analysis.

#### 4.16 | Molecular recognition extension

*Molecular recognition predictions depend on peptide context*

Could the reproducible early response be attributed to a particular EVI1 protein complex? Experimental studies establish that EVI1 can engage C-terminal binding proteins CTBP1 and CTBP2, which participate in transcriptional repression, and identify the five-amino-acid PLDLS sequence as essential in the tested leukaemic transformation systems. [37] The existence of a second candidate

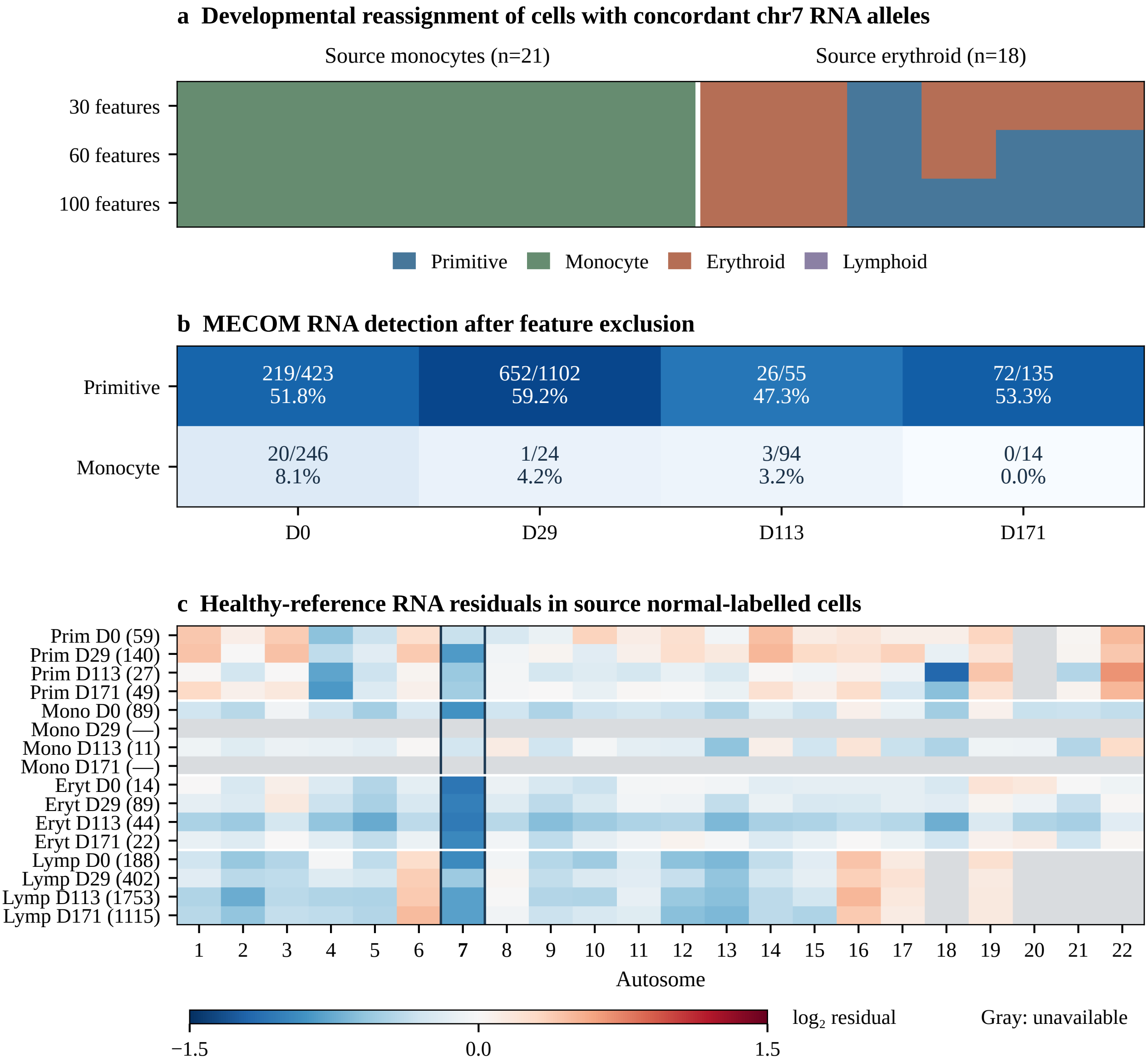


Supplementary Fig. 4. Independent developmental reassignment and chromosome-7-associated RNA observations. a, One column per informative source normal-labelled monocyte or erythroid cell with exclusively concordant non-ACTB allele observations; each row gives the assigned lineage using 30, 60 or 100 selected features per lineage before union. The ordering is by source group, stability, middle assignment and barcode. b, Actual detected/total MECOM counts within the stable source malignant-labelled broad primitive and monocyte groups at each day. c, Median gene-level log2 expression residual by autosome within stable source normal-labelled groups relative to donor-balanced matched healthy pseudobulks. Row labels give cell counts; gray denotes unavailable chromosome/subset; scale clipped symmetrically. Abbreviations: Prim, primitive; Mono, monocyte; Eryt, erythroid; Lymp, lymphoid. These are RNA comparisons, not DNA copy number.

motif does not establish a second functionally occupied site. Our molecular modelling addressed a narrower question: does a predicted interaction recover the experimentally implicated recognition surface consistently when the same motif is presented with different lengths of its native flanking sequence? We compared predicted and experimental protein–peptide interfaces, then superimposed predicted EVI1 peptides on the experimental CTBP2 receptor (Supplementary Fig. 5). The native-analogue benchmark is a decisive negative control: at a 4 Å contact definition, the original pipeline recovered 83.3% of contacts for 1HL3 and 80.6–81.5% for 6BW3, but none for the three 8ATI copies (interface backbone RMSD 7.82–7.95 Å). Thus the 8ATI contact geometry is a reference for comparing predictions, not evidence that this workflow accurately reconstructs the native CTBP2 interface.

The 15-residue wild-type peptide recovered 13 of 14 reference receptor contact residues in all three seeds, with motif-local confidence of 94.8–95.1 on the 0–100 prediction scale. In contrast, the 35-residue wild-type inputs recovered zero and one of 14 residues in two matched seeds, with confidence of 40.9 and 35.0. The corresponding mutant PLASS sequences also failed to give a reproducible recognition geometry. The wild-type motif positions differed by 13.7 Å between the two longer-context predictions after alignment of the receptor. These values describe the prediction system, not measured binding affinity.

The distinction between the motif and the whole peptide was consequential. The nearest atom of the short wild-type peptide to the experimentally implicated CTBP2 residue V72 was within the motif (3.48–3.57 Å). Every longer peptide still approached V72 within 3.42–3.74 Å, but its closest atom belonged to a flanking residue. The intended motif was 8.08–18.84 Å away. A whole-peptide contact criterion would thus conceal the loss of motif-specific geometry. The longer-context predictions fail to retain the short-fragment geometry. Given the negative 8ATI calibration, this is a prediction-system boundary effect; distinguishing a biological sequence-context effect from a predictor-specific failure requires native-analogue recovery and independent models.

The sequence-boundary failure is consistent with the distinction drawn by the empirical analyses. A positive RNA response cannot select one molecular complex from several plausible regulatory configurations. Conversely, a failed model prediction does not overturn the experimental evidence for EVI1–CTBP binding. The structural result identifies what cannot yet be inferred from the available representation.

The presence of two candidate binding sequences also raises a distinct physical question: could one EVI1 molecule reach two sites on a CTBP2 dimer? The two motifs, PFDLT (residues 553–557) and PLDLS (584–588), have 26 intervening amino acids. We projected the corresponding backbone positions using experimentally determined CTBP2 dimers and analogue peptide templates. The projected anchors were separated by 73.05–73.72 Å across 72 directed template placements, approximately 72% of a nominal fully extended 102.6 Å contour (peptide geometry analysis). Only 36 placements avoided the specified receptor–motif backbone clash criterion; all avoided motif–motif backbone clashes. The observations do not establish the path of the intervening sequence or energetically feasible simultaneous occupancy. Rather, the distances provide a necessary geometric constraint and a reason to test alternative-site binding separately from simultaneous binding.

The curated reference EVI1 product Q03112-1 is 1,051 amino acids; Q03112-3 MDS1–EVI1 is 1,239 amino acids. Accession-specific expression of NM_001105077 is not evidence of an intact PR-domain protein (the canonical full MDS1–EVI1 transcript is NM_004991). The SF3B1-associated +18 event inserts FLLHTG after EVI1 residue 819; RP−9 removes residues 672–680. Sequence reconstructions are hypotheses about products, not measured proteins. GSE187356 mutant K562 event counts 7/1 and 4/1 fail the ten-read threshold (wild-type 28/0 and 28/0). In GSE85712, an independent 21-control-intron by nine-sample coordinate calibration supports the unshifted event convention (189/189 control rows, 82 nonzero, 184 reads; zero matches under eight shifted alternatives). Two K700E samples carry alternative reads (8/2 and 0/1), only the first quantitatively eligible at ten reads. The event is published prior art, not a newly discovered splice mechanism; RNA-junction evidence does not establish protein abundance or *MECOM* rearrangement in these samples.

These results constrain what can be inferred from short-fragment predictions and binary RNA classes. Neither structural modelling nor the splice-junction counts establish native protein abundance, binding affinity or altered dependency in a patient. Detailed model and splice controls are in Supplementary Information.

#### 4.17 | Historical structural interval evaluation

The earlier 120-kb interval is evaluated as a historical positional hypothesis, not as an established formation hotspot.

The reference chromosome and diagnostic probe geometry are shown in Figures 1A and 2B of the main article. The positional uncertainty analysis is reported above.

### 5 | Mathematical foundations and measurement design

#### 5.1 | Biological problem and mathematical framework

Biological evolution is not merely movement through a landscape of possibilities; it is a process through which each successful transition may reshape the landscape of subsequent possibilities. A chromosome rearrangement may alter the effect of a later chromosome loss. A regulatory intervention may allow a cell to mature, but the same intervention may prevent its lineage from surviving long enough to mature. In both examples, an observed endpoint is only the last visible step of a much longer process.

We seek to identify two objects. The first is the relation between a recurrent chromosome configuration and the processes that generate, retain and reveal it. The second is the distribution of outcomes attainable by a founder cell after a specified intervention. Neither object is determined by the abundance of the final population. A large clone might derive from a rare successful event; many small clones might derive from frequent events with little expansion. Ten differentiated cells could descend from one founder or from ten. These situations have the same final cell count but different biological implications.

Pachinko is an inference framework, not a proposed replacement for Markov processes, branching processes, optimal transport or causal inference. Its organizing principle is that each assay supplies information about a particular stage of an evolving system. We ask which biological quantity is determined by those measurements, construct the set of alternatives when it is not, and specify a measurement that reduces the ambiguity. This is complementary to Waddington-OT, which uses population snapshots and a model of transport to infer developmental trajectories [46]. Here the target is not one preferred trajectory between snapshots, but the founder-outcome law or the range of biologically compatible histories. Classical generating functions, thinning, transport duality and weighted-automaton theory provide the mathematical machinery. The distinctive combination is a pair of reference-calibrated decompounding identities, their integration with structural compatibility and a finite-cell verification design. We distinguish new derivations, standard results and open extensions throughout.

##### *State space, interventions and observations*

Specify a viable state space $\mathcal{X}$, an absorbing loss symbol $\dagger$, architecture space $\mathcal{A}$, context space $\mathcal{C}$, horizon $T$ and measurement design $D$. Let $\bar{\mathcal{X}} = \mathcal{X} \cup \{\dagger\}$. An architecture may record DNA adjacencies, stable chromatin features or other explicitly defined state variables. Context includes the perturbation and environment. The pair $(x, A)$ is a state of an augmented process; a

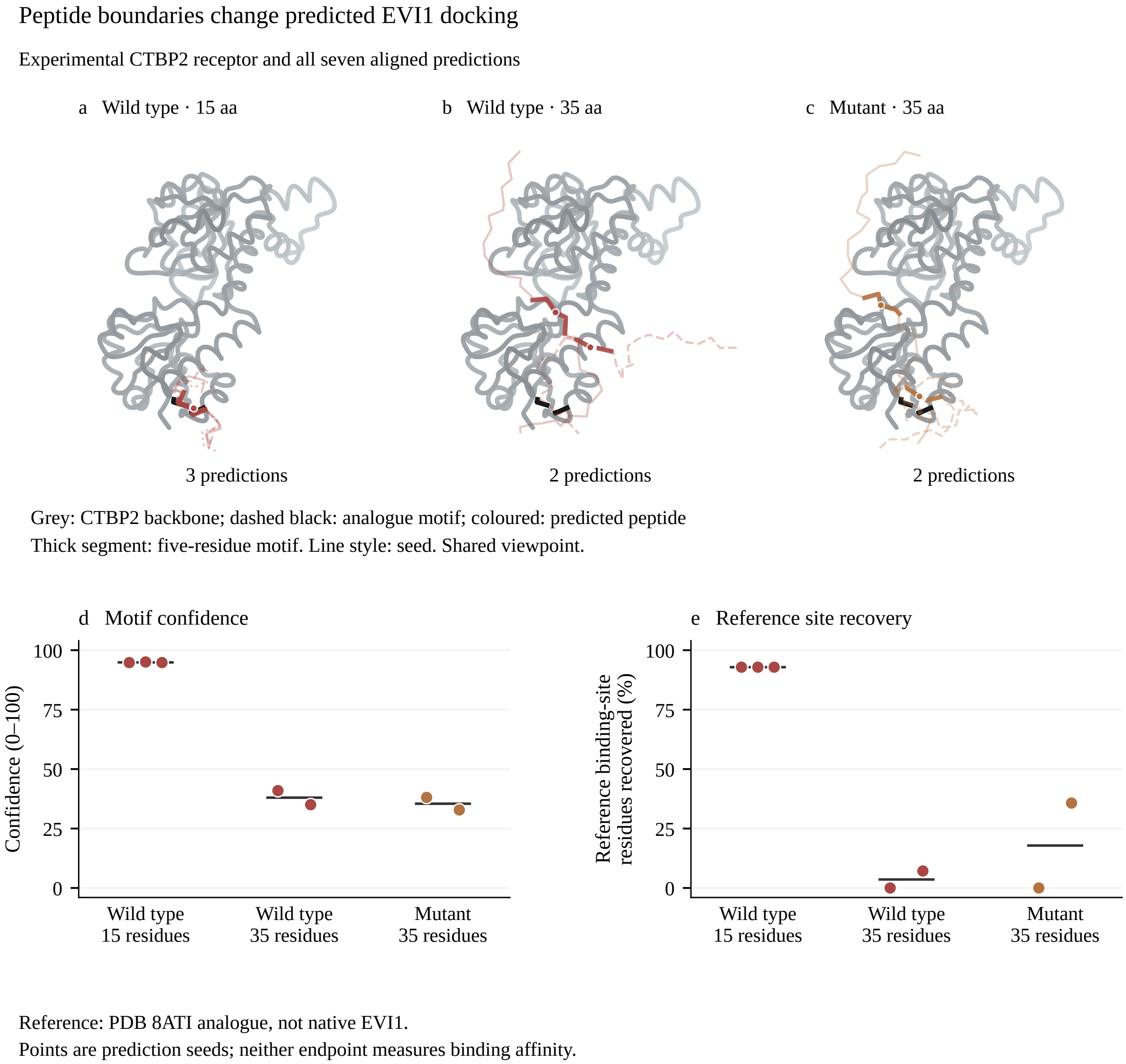


Supplementary Fig. 5. Predicted CTBP2 recognition depends on peptide sequence context. a–c, Coordinate-derived renderings of experimental CTBP2 (PDB 8ATI) and all seven selected predicted peptides, fitted to a common receptor and displayed from the same viewpoint. d, Model-reported motif confidence; e, recovery of the 14 reference analogue contact residues. Each point is a computational seed, not a biological replicate. The experimental reference peptide is an analogue, not native EVI1. Confidence and contact recovery are not binding-affinity measurements. The reference EVI1 domain map is retained in Supplementary Fig. 3.

history-dependent transition model can be made Markov by storing sufficient history. Thus a changing architecture is a biological hypothesis, not a claim of mathematical representational novelty.

A founder is a member of a population defined before intervention assignment. Define its complete realized history under arm $e$ as $W_e = (M_e, \mathcal{T}_e, \mathbf{V}_e^*)$, where $M_e$ records structural history, $\mathcal{T}_e$ the branching and state history, and $\mathbf{V}_e^*$ the true biological outcome counts at the declared horizon. For an ever-attained endpoint the relevant component of $\mathbf{V}^*$ is defined on the full tree rather than only the final generation. Write $\mathbf{V}_e^{\mathrm{obs}}$ for the measured outcome vector. A separate measurement channel $R_\eta(d\mathbf{v}^{\mathrm{obs}} \mid W_e)$ maps the true realization to the detected counts. It may depend on clone size, state and assay. In the simple mark models below this channel is assumed to produce independent marks across founders conditional on the seeding variables. Perfect detection is a special case, not a default assumption.

A culture is not a founder. A culture realization includes exposure $H$, initial founder number $F$, all $F$ founder histories and a reference measurement $Z$. Denote the individual founder law by $\mu_e$ and the culture law by $\Gamma_e$. The observed culture counts are sums over founders, not draws from $\mu_e$ itself. A culture-level identification argument must explicitly relate $\Gamma_e$ to $\mu_e$. Confusing those spaces would make it possible to assign to a founder a count that was produced by the whole culture.

#### 5.2 | From chromosome history to the observation law

##### *Six stages of the observation model*

Let $\mathcal{M}$ be a declared countable space of histories. It may consist of ordered rearrangement operations on signed genomic segments, structural classes, or full trajectories in augmented state space; these are different choices. Define a probability law $Q_g$ on proposed histories, an admissibility channel $A_\alpha(dc \mid m)$, a branching law $B_\beta(dz \mid m, c)$ and an observation channel $K_\psi^D(dy \mid m, c, z)$. Then

$$P_\theta^D(dy) = \int Q_g(dm) A_\alpha(dc \mid m) B_\beta(dz \mid m, c) K_\psi^D(dy \mid m, c, z), \qquad \theta = (g, \alpha, \beta, \psi).$$

This expression is normalized because successive integrals of probability kernels equal one. The six stages are generation, admissibility, branching, persistence/size representation, observation, and the composite law. Persistence and size are functions of the branching realization and must not be counted as independent filters unless that factorization is justified. The static expression holds when the histories index full branching paths or when proposals and founding occur in sequence. For interleaved secondary events along living cells, a marked multitype branching process on path space is required; a product of endpoint probabilities is not a general substitute.

At the step level, let $G_{A,c}(x, x')$ be a row-stochastic proposal kernel and $\alpha_{A,c}(x, x'; y)$ a probability channel into $\bar{\mathcal{X}}$. The realized kernel is

$$K_{A,c}(x, y) = \sum_{x' \in \mathcal{X}} G_{A,c}(x, x') \alpha_{A,c}(x, x'; y), \qquad K(\dagger, \dagger) = 1.$$

Every row sums to one. Failed passage can be routed back to the starting state (repair), to another viable state (deflection), or to the absorbing loss state (culling). We do not renormalize away death. An additional architecture-update kernel on $\mathcal{A}$ defines whether the constraints themselves change; a fixed architecture is entirely compatible with changing transition probabilities under different contexts.

Proposition 1 (generation bounds). Suppose a proposal either passes to its proposed viable destination or is culled. For a fixed source state $x$, let $K_y = G_y a_y$ with $0 \leq a_y \leq 1$, $\sum_y G_y = 1$, and $\sum_y K_y \leq 1$. Then the exact identified set for the proposal row is

$$\mathcal{G}(K) = \{G : G_y \geq K_y, \ \sum_y G_y = 1\}.$$

In particular, $K_y \leq G_y \leq 1 - \sum_{z \neq y} K_z$. Both endpoints are attainable when another destination exists. For a single destination, $G_y = 1$.

*Proof.* Every realization satisfies $K_y \leq G_y$. Conversely, for any feasible $G$, choose $a_y = K_y / G_y$ if $G_y > 0$ and choose any $a_y$ if $G_y = 0$. The leftover proposal mass is routed to loss. The coordinate bounds follow by allocating the slack $1 - \sum_y K_y$ entirely to the selected coordinate or entirely elsewhere. Repair or deflection invalidates this simple product form. $\square$

##### *Four forms of altered transition dynamics*

A change in transition probability alters successful passage per opportunity. A deflection changes the destination among viable alternatives. A trap slows exit from a viable state. Poising means different responses to a particular later challenge despite indistinguishable measurements under the baseline design. These functions are experimental targets; they need not be mutually exclusive or exhausted by a single mechanism. Abundance alone cannot identify any of them.

For a finite transient set $\Omega$, write the baseline submatrix within the set as $Q$ and exit block as $R$. A trap that replaces each step inside $\Omega$ by a self-loop with probability $1 - a$ gives $Q' = (1 - a)I + aQ$, $R' = aR$ for $a \in (0, 1]$. The fundamental matrix $N = (I - Q)^{-1}$ becomes $N' = N/a$. Hence mean time to exit scales by $1/a$, but exit probabilities $N'R' = NR$ are unchanged. This provides a clean way to distinguish time in a state from destination. The result is conditional on the same embedded exit process. If the intervention changes exit probabilities, this is no longer a pure trap. Two sequential channels need not commute: culling all proposals to $u$ before deflecting $u$ to $v$ eliminates a route that deflection before culling preserves.

##### *Structural fibers, parameter fibers and posterior laws*

For a deterministic representation $r = f(m)$, define $\mathcal{F}_r = f^{-1}(r)$. In cytogenomics, several sequences of chromosome breaks and joins may give the same final derivative. Even a nucleotide-resolved derivative does not necessarily distinguish the order of earlier events. For a fixed finite segmentation, the number of shortest double-cut-and-join (DCJ) scenarios measures combinatorial ambiguity, not their probability of occurrence. Changing segmentation can change the set of allowed operations and path counts. The reported exhaustive checks of earlier DCJ code are bounded-domain results; the proposed general component-factorization and breakpoint-free refinement invariance are not adopted as theorems.

Let $M \sim p$ on a fixed discrete history space. For $p(R = r) > 0$,

$$p(m \mid r) = \frac{p(m) \mathbf{1}_{\{f(m) = r\}}}{p(R = r)}.$$

Thus within-fiber prior odds do not change upon observing $r$. The KL divergence from prior to posterior in the direction $D_{\mathrm{KL}}(p(\cdot \mid r)\|p)$ equals $-\log p(R = r)$. A uniform prior on a finite history space yields conditional entropy $\log|\mathcal{F}_r|$; no such equality holds in general. With stochastic observation $Q(r \mid m)$, the posterior odds are additionally multiplied by the likelihood ratio. If $R_1 = h(R_2)$, the chain rule gives $H(M \mid R_2) = H(M \mid R_1) - I(M; R_2 \mid R_1)$ for finite entropies. Average ambiguity cannot increase under refinement, but pointwise conditional entropy can increase. For example, a mass 0.9 on one history and 0.1 spread uniformly over 1,000 others gives the latter fiber $\log_2 1000$ bits of conditional entropy, larger than the unrefined entropy.

For a statistical model $\theta \in \Theta$, the parameter equivalence fiber under design $D$ is $\mathcal{E}_D(\theta) = \{\theta' : P_{\theta'}^D = P_{\theta}^D\}$. A target $\tau$ is identified if it is constant on that fiber. More generally, for a latent-law model class $\mathfrak{M} \subseteq \mathcal{P}(\mathcal{W})$ and a fixed observation kernel $K^D$, define the pushforward $\Phi_D\mu = \int K^D(w, \cdot)\mu(dw)$ and the feasible-law fiber

$$\mathfrak{F}_D(P) = \{\mu \in \mathfrak{M} : \Phi_D\mu = P\}, \qquad \mathcal{I}_D(\tau; P) = \{\tau(\mu) : \mu \in \mathfrak{F}_D(P)\}.$$

These are four different objects: structural representation fibers, latent-law fibers, parameter-equivalence fibers and posterior probabilities within a particular model. Additional compatible observations intersect feasible sets. This simple fact does not imply that every new observation resolves every ambiguity. A stage assay may identify a product of rates without identifying individual histories; finer sequencing may resolve a structural class without separating generation and retention.

#### 5.3 | Recurrence, establishment and sampling

##### *Establishment and expansion are different random quantities*

For a single-type Galton–Watson process [47] with offspring PGF $g(z)$, extinction probability is the smallest fixed point $q = g(q)$, obtained as $\lim_{n\to\infty} g^{\circ n}(0)$. For a Galton–Watson process with $P(\text{one offspring}) < 1$, indefinite survival has positive probability if and only if the mean exceeds one. The expected number of cells at generation $n$ is $g'(1)^n$ for one founder. Equal means do not imply equal extinction probabilities. Poisson offspring with mean 1.5 give survival about 0.583; offspring zero with probability 0.7 and five with probability 0.3 give survival about 0.204, despite the same mean growth. At equal cell abundance, the number of successfully established lineages can differ substantially.

For a linear birth–death process started with one cell, let birth and death rates be $b, \delta \geq 0$ and $r = b - \delta$. For $r \neq 0$,

$$s_T = P(N_T > 0) = \frac{re^{rT}}{be^{rT} - \delta}, \quad \beta_T = \frac{b(e^{rT} - 1)}{be^{rT} - \delta}.$$

Conditional on survival, $P(N_T = n \mid N_T > 0) = (1 - \beta_T)\beta_T^{n-1}$ for $n \geq 1$. At criticality, $s_T = (1 + bT)^{-1}$ and $\beta_T = bT/(1 + bT)$. These formulas follow by solving the backward equation $\partial_t f_t = bf_t^2 - (b + \delta)f_t + \delta$, $f_0(z) = z$, and expanding the resulting fractional linear PGF. For pure death, $\beta_T = 0$ and surviving clones have one cell. For a supercritical process, infinite-horizon establishment is $r/b$ when $b > 0$. It is not $s_T$. In particular, one conditional size distribution at one known time identifies only $\beta_T$, not both $b$ and $\delta$; an independently measured survival probability or additional times are needed. This repairs an overly strong sentence in the post-preprint specification.

If a type-1 lineage emits type-2 founders at instantaneous rate $\lambda X_1(t)$ without removing the parent, the expected number of secondary founders by $T$ is $\lambda \int_0^T E[X_1(t)]\,dt$. If emission removes a parent, its mean net growth rate includes this loss. The distribution, not only the expectation, depends on the branching process and subsequent survival. A cross-sectional co-occurrence count does not measure the integrated opportunity.

##### *Single-hit thinning*

Proposition 2. Assume independent Poisson proposals for each class $k = 1, \ldots, K$ with deterministic known exposure $\Lambda > 0$ and rate $\Lambda g_k$. A proposal is retained independently with probability $t_k$, its clone survives to the declared horizon with probability $s_k$, and the surviving clone is detected with probability $d_k$. Suppose these are independent marking probabilities conditional on their preceding stage and class, with no dependence between clones. Then the observed clone counts are independent Poisson variables

$$O_k \sim \mathrm{Pois}(\Lambda g_k t_k s_k d_k).$$

*Proof.* Independently marking and thinning a Poisson process multiplies its intensity by the product of the sequential retention probabilities. The PGF for class $k$ is $\exp\{\Lambda g_k t_k s_k d_k(z - 1)\}$. □

For positive interior parameters, the log observation map has one row $(1, 1, 1, 1)$ per class, hence rank $K$ and a $3K$-dimensional equivalence fiber in log coordinates. For unknown $\Lambda$, the law identifies the absolute composite intensity $\Lambda g_k t_k s_k d_k$ and relative products, not the absolute $g_k t_k s_k d_k$ alone. This is a restricted model for the *law of clone counts*, not an inference from observed odds ratios. If detection is based on independent cell sampling with probability $\eta$, a clone of size $N$ is detected with probability $1 - (1 - \eta)^N$. Its expectation is at most $1 - (1 - \eta)^{E[N]}$ by concavity. An effective class-level detection probability can be defined by averaging over the surviving size distribution; it does not generally identify the underlying size law or an independent biological factor.

##### *Two-hit models and complete-law identification*

Consider class $j$ followed by class $k$. Put $\lambda_j = \Lambda g_j t_j$, $r_j = s_j d_j$ and $\eta_{jk} = g_k t_{k|j} s_k d_k$. These formulas require shared generation, survival and detection factors for class $k$ in its primary and secondary roles. Model A treats primary counts $O_j$ and pair counts $O_{jk}$ as independent Poisson streams with means $\mu_j = \lambda_j r_j$ and $\nu_{jk} = \lambda_j \eta_{jk}$. It is a deliberately restricted proxy. With all $K^2$ directed channels, the $K + K^2$ log-mean equations are independent (one unique conditional-tolerance pivot per pair and one independent primary row per class). The $4K + K^2$ parameter coordinates therefore leave a $3K$-dimensional fiber. A scaling that preserves the means is, for positive $a_i, b_i, c_i$ remaining within the parameter domain,

$$g'_i = c_i g_i, \quad t'_i = \frac{b_i}{c_i} t_i, \quad s'_i = \frac{a_i}{b_i} s_i, \quad d'_i = d_i / a_i,$$

$$t'_{k|j} = \frac{b_k}{b_j c_k} t_{k|j}.$$

The transformations preserve $\mu_j$ and $\nu_{jk}$ by substitution. Conversely, the equal-product equations give this chart on the interior. No claim about actual acquisition order follows from the independently counted streams.

Model B retains a founder link. Given Poisson retained founders with intensity $\lambda_j$, one founder emits a Bernoulli primary mark with probability $r_j$ and independent Poisson secondary marks of rates $\eta_{jk}$. All marks within this restricted block are conditionally independent. For observed outgoing edges $\mathcal{P}$ its PGF is

$$G_j(x, \mathbf{y}) = \exp\left\{ \lambda_j \left[ (1 + r_j(x - 1)) \exp\left( \sum_{k:(j,k)\in\mathcal{P}} \eta_{jk}(y_k - 1) \right) - 1 \right] \right\}.$$

Proposition 3 (complete-law fiber). In the strict interior, for each observed edge $j \to k$,

$$\mu_j = \lambda_j r_j, \quad \nu_{jk} = \lambda_j \eta_{jk}, \quad c_{jk} = \mathrm{Cov}(O_j, O_{jk}) = \lambda_j r_j \eta_{jk}.$$

Thus $\eta_{jk} = c_{jk}/\mu_j$, $r_j = c_{jk}/\nu_{jk}$ and $\lambda_j = \mu_j \nu_{jk}/c_{jk}$. For a vertex with no observed outgoing edges only its primary product $\mu_j$ is identified. The rank of the log observation map is $2K - z_0 + |\mathcal{P}|$, where $z_0$ is the number of such vertices. The complete-law fiber in the full parameter space has dimension $2K + z_0 + K^2 - |\mathcal{P}|$.

*Proof.* Differentiate the log PGF at the all-ones vector; the cross derivative gives $c_{jk}$. The recovered quantities determine every block PGF, so equality of them is sufficient as well as necessary for equality of complete laws. In log coordinates each edge supplies a row with a unique $\log t_{k|j}$ entry. Each nonsink has two independent primary-product rows, each sink one. The rows are independent; subtract rank from dimension. The log fiber is an affine slice of the open negative orthant. It is not a linear subspace in the original probabilities. Boundary cases require separate analysis; when $r_j = 0$ or $1$, positive secondary mean and factorial variance can still recover $\lambda_j$ and $\eta_{jk}$ from $\mathrm{Var}(O_{jk}) - \nu_{jk} = \lambda_j \eta_{jk}^2$. $\square$

Under the shared-factor restriction the ratio $\Lambda \eta_{jk}/\mu_k = t_{k|j}/t_k$ identifies relative tolerance. Without that restriction it identifies a compound ratio, not tolerance. A source-dependent opportunity or survival term changes the interpretation. This distinction is crucial for MECOM and chromosome 7: the clinical co-occurrence odds ratio is not the covariance ratio of replicated founder-linked Model B cultures.

##### *Measurement design and exact nonidentifiability*

In log coordinates for a class, each directly calibrated measurement adds a row: pre-filter arrivals $(1, 0, 0, 0)$; a survival measurement $(0, 0, 1, 0)$; a known-positive detection control $(0, 0, 0, 1)$; an engineered fixed-cohort retention assay $(0, 1, 0, 0)$. Measuring both generated and retained counts in a natural split adds generation and retention information; retained-only counts add $(1, 1, 0, 0)$. A mean offspring estimate measures survival only under an independently specified offspring family that makes the map one-to-one. For any log-linear target $c^\top \log \theta$ in the interior product model, point identification is equivalent to $c$ belonging to the row space of the observation matrix. If it belongs, the target is a linear combination of identified products. Otherwise a null-space displacement changes the target while remaining in the open domain. Fisher rank and practical precision are different: even an identified contrast can require many experimental units.

For continuous-time models in which rejection leaves the parent, all future hazards and observations unchanged, reciprocal scaling of proposal intensity and acceptance probability preserves the generator of visible transitions. This applies to complete branching histories, not merely the endpoint. If rejection kills the cell or changes its state, that argument fails; other unknown hazards may still compensate. Full interleaved two-hit identification under consequential rejection remains open.

##### *Exposure and occupation can invert an association*

In Model B let a common random exposure $H$ multiply $\lambda_j$, with $E[H] = 1$ and variance $v$. The law of total covariance yields $\mathrm{Cov}(O_j, O_{jk}) = \lambda_j r_j \eta_{jk}(1 + v\lambda_j)$. With $\lambda_j = 5$, $v = 1/4$ and true conditional tolerance ratio $2/3$, the naive ratio is $3/2$: true inhibition would appear as enrichment. This is not sampling error; it persists with infinitely many cultures.

There is also an independent bias from survivor-conditioned opportunity. The exact critical birth–death example (unit birth and death rates, $T = 1$) has unconditional mean living-cell time one, while $E[\int_0^1 X_1(t)dt \mid X_1(1) > 0] = 19/12$. To see this, the backward PGF is $f_u(z) = 1 - (1 - z)/(1 + u(1 - z))$ and the survival probability from $n$ cells at remaining time $1 - u$ is $1 - q(1 - u)^n$ with $q(t) = t/(1 + t)$. Differentiate $f_u$ and condition on survival to obtain $E[X_1(u) \mid X_1(1) > 0] = 1 + u + u(1 - u)/2$; integrate. With matched unit opportunity and true tolerance $4/5$, the apparent survivor-conditioned ratio is $19/15$. A valid exposure reference removes shared-exposure distortion, not survivor-conditioned opportunity. Independent occupation measurements are essential if the target is tolerance rather than the outcome of an already established lineage.

#### 5.4 | The founder outcome law

An intervention and subsequent challenge are indexed by $e$ and $u$. For target event $E_B(T)$, define

$$C_T(z, e, u, B) = P(E_B(T) \mid z, \text{do}(e), \text{do}(u)), \quad \Delta_e C_T = C_T(z, e, u, B) - C_T(z, 0, u, B).$$

The event may be at least one viable target descendant at $T$, historical division, or another explicitly defined event. All originally assigned founders enter the denominator. Assignment is not acquisition; failed edits, death and failed establishment remain part of the assigned-arm outcome. If success requires establishment, $C_T = a_e q_e$ where $a_e$ is the establishment probability and $q_e$ the conditional target probability. An increase $q_1 > q_0 > 0$ lowers unconditional success exactly when $a_1/a_0 < q_0/q_1$. If success can precede loss, the failed-establishment term must be included. The identity does not require independent daughters.

Define $V$ as a nonnegative integer target count for one founder. Useful distinct endpoints are $C = P(V > 0)$, $G = E[V \mid V > 0]$ (when defined), $D = E[V] = CG$, $B_k = E[\min(V, k)]$ and $P_k = P(V \geq k)$. $B_k = \sum_{j=1}^{k} P_j$ by the tail-sum identity. The count $V$ can represent viable descendants or detected descendants; the estimand changes accordingly. Historical first division $A$ is not the same as endpoint persistence. A division can have occurred even when all descendants later die or leave observation.

##### *Calibrated aggregate recovery*

Let $F$ be the number of original founders in an independent experimental unit, $m = E[F] \in (0, \infty)$ and $V_1, \ldots, V_F$ conditionally iid given $F$ (and any exposure $H$), with common distribution not depending on $F, H$. Within a lineage the cells can have arbitrary dependence. Set $Y = \sum_{i=1}^{F} V_i$, $Z \geq 0$ a reference, $\phi(y) = E[y^V]$. We use $0^0 = 1$ and terms $Y s^{Y-1} = 0$ when $Y = 0$. For $0 < y \leq 1$ define

$$J(y) = \frac{E[Z]}{m} \int_y^1 \frac{E[Y s^{Y-1}]}{E[Z s^Y]} \, ds.$$

Theorem 4 (two distinct reference designs). (i) If $F \mid H \sim \text{Pois}(\lambda H)$, $0 < E[H] < \infty$, $E[Z \mid H, Y] = cH$ with $c > 0$, then $\phi(y) = 1 - J(y)$. (ii) If $F$ has arbitrary nonnegative integer distribution and $E[Z \mid F, Y] = cF$, then $\phi(y) = \exp[-J(y)]$. Both are population identities, extended to $y = 0$ by right limits. The calibration $m$ is external to the aggregate data. An observed mark, not necessarily the true biological mark, is recovered.

*Proof of (i).* The conditional PGF is $E[s^Y \mid H] = \exp\{\lambda H(\phi(s) - 1)\}$. For $s \in (0, 1)$ its derivative is $\lambda H \phi'(s)$ times that exponential. Conditional expectation gives $E[Z s^Y \mid H] = cH \exp\{\lambda H(\phi(s) - 1)\}$. The common expectation in the numerator and denominator cancels, giving $\lambda \phi'(s)/c$. Since $E[Z]/m = c/\lambda$, integration from $y$ to one gives $1 - \phi(y)$. Positivity and monotone limits justify the endpoint. No finite mean of $V$ is needed for the population identity. $\square$

*Proof of (ii).* Write $G_F(t) = E[t^F]$. The PGF of $Y$ is $G_F(\phi(s))$. Hence $E[Y s^{Y-1}] = G_F'(\phi(s))\phi'(s)$, whereas the reference restriction gives $E[Z s^Y] = c\phi(s)G_F'(\phi(s))$. The ratio is $\phi'(s)/(c\phi(s))$, which integrates to $-\log \phi(y)/c$. Because $E[Z] = cm$ the claimed expression follows. If $\phi(0) = 0$, $J(0) = \infty$ and the limit is zero. $\square$

A neutral signal from the same dilution process might serve as an intensity reference; an independent pretreatment signal proportional to actual founder number might serve as the second design. An endpoint housekeeping gene or treatment-responsive fluorescence is not automatically such a signal. Calibration at the level of mean counts does not test the conditional mean requirement. The same integral is linear in one design and exponential in the other. Applying the wrong transformation is a model error.

An optional primary marker $U \in \{0, 1\}$ defines a primary-detected founder. Let $X = \sum_i U_i$ with $E[U] > 0$ and arbitrary dependence of $U, V$ within each founder. Differentiating the joint PGF with respect to the primary channel gives

$$E[y^V \mid U = 1] = \frac{E[X y^Y]}{E[Z y^Y]} \frac{E[Z]}{E[X]}$$

for the intensity design, and the same ratio multiplied by $\phi(y)$ for the actual-founder design. These formulas hold for positive denominators, with endpoint limits otherwise. In the intensity case the derivative at one, when the relevant moments exist, is

$$E[V \mid U = 1] = \frac{\text{Cov}(X, Y)}{E[X]} - \frac{\text{Cov}(Y, Z)}{E[Z]}.$$

For the actual-founder design add $E[V]$. Substitution of an $X, Z$ covariance for the $Y, Z$ correction requires the stronger $E[Z \mid H, X, Y] = cH$ (and corresponding denominators), not just the restriction conditional on $H, Y$. Conditional yield is not a causal tolerance probability.

##### *Why the mean calibration matters, and when direct counts are better*

For arbitrary seeding, grouping $k$ independent elementary marks into a single founder mark while dividing founder number by $k$ (on the corresponding support) can preserve the aggregate and reference law after rescaling the reference constant. It changes the per-founder zero probability. Under conditional Poisson seeding a similar nonidentifiability witness replaces the rate $\lambda$ by $a\lambda$ ($a \geq 1$)

and uses a zero-inflated mark with PGF $1 + (\phi - 1)/a$. The aggregate count PGF and intensity reference can be unchanged. Joint primary and target marks can be zero-inflated together. Thus independent calibration of $m$ anchors the unconditional law in these model classes. It is not a statement that calibration is necessary for every possible experimental design.

If the number $F$ is actually observed and founders are iid at fixed seeding, $P(Y = 0 \mid F = f) = (1 - p)^f$ for $p = P(V > 0)$. With observed aggregate counts, fit the zero-class Bernoulli likelihood; with verified single founders, estimate their event probability directly. A reference should be used when it provides information not supplied more simply by observed founders. The 5,800 synthetic two-arm experiments explore finite-sample performance and calibration failures, not biological evidence. Practical precision depends on number of independent cultures, founder occupancy and reference noise. An estimator must not be justified by the fact that it uses a more elaborate identity.

For sensitivity, set $A_{\text{cal}}$ or $J_{\text{cal}}$ to the integral computed with calibrated nominal mean $m_{\text{cal}}$. Suppose $\ell \le m/m_{\text{cal}} \le u$ and $L \le E[Zs^Y]/(cE[Hs^Y]) \le U$ in an intensity design (replace $H$ by $F$ in the actual design), with the scale $c$ defined consistently by $E[Z]/E[H]$ or $E[Z]/m$. Then the true integral is between $LJ_{\text{cal}}/u$ and $UJ_{\text{cal}}/\ell$ by nonnegative integration. For the intensity design $p$ lies in this interval intersected with $[0, 1]$. For the actual-founder design apply $1 - e^{-x}$ to the endpoints. These are conservative sensitivity bounds conditional on the stated calibration envelope, not automatically valid confidence intervals. Multiple targets require a joint feasible probability law; intersecting separate scalar intervals may produce incompatible values.

##### *Dependence and incomplete observation*

If $f$ founders in a pool have arbitrary dependence and each contributes a nonnegative integer count, a measured aggregate $Y$ implies the sharp finite-pool bounds

$$\mathbf{1}_{\{Y>0\}} \le \sum_i \mathbf{1}_{\{V_i>0\}} \le \min(f, Y),$$

$$\min(Y, k) \le \sum_i \min(V_i, k) \le \min(Y, fk).$$

Concentrate all counts on one founder to attain the lower bound, distribute them across founders up to their caps to attain the upper bound. These bounds need no independence assumption. If the aggregate itself excludes unknown descendants, extend the feasible set to their possible counts; the bounds on observed outcomes do not become bounds on true viability without a censoring model.

For two founders with common marginal success $p$, indicators $I_1, I_2$, the union probability is $2p - p^2 - \text{Cov}(I_1, I_2)$. An independence-based zero estimator $1 - \sqrt{P(Y = 0)}$ underestimates $p$ when covariance is positive (for nonnegative counts with success $V > 0$). With a common latent ancestry, conditioning only on the culture exposure may not remove dependence. The most informative replication unit is the independent ancestral family or culture, not every descendant or every overlapping pair.

#### 5.5 | From measured founder patterns to constrained redirection

##### *Recover joint patterns, not just marginals*

Let $\mathbf{V}^{\text{obs}} \in \mathbb{N}_0^d$ be the mark in each founder and observe all aggregate channels in the same culture. For every nonempty subset $S$ of target indices $D_0 = \{1, \ldots, d\}$, apply Theorem 4 to $Y_S = \sum_{j \in S} Y_j$. This recovers $h(S) = P(V_j^{\text{obs}} = 0 \text{ for all } j \in S)$, with $h(\emptyset) = 1$. Every mutually exclusive positive pattern $A \subseteq D_0$ has probability

$$p(A) = \sum_{B \subseteq A} (-1)^{|B|} h(A^c \cup B).$$

The formula follows by expanding $\prod_{j \in A} (1 - \mathbf{1}_{V_j=0}) \prod_{k \notin A} \mathbf{1}_{V_k=0}$. Thus $p(\emptyset) = h(D_0)$. For two channels $p(A \cap B) = p(A) + p(B) - p(A \cup B)$ when $A, B$ denote success events. Marginal frequencies can stay constant while joint repertoire changes. Reconstructing joint binary patterns is less demanding than recovering a full multivariate count law; recovery on all subset-sum zero events is sufficient for the former. For many channels inclusion–exclusion becomes statistically unstable; inference should enforce nonnegative pattern masses summing to one.

Detection tiers. Complete detection permits inference about the true pattern. A calibrated imperfect channel permits inversion or partial identification only if the observation operator and model class suffice; channel calibration by itself does not guarantee invertibility. With uncalibrated detection, infer only the detected pattern. In particular, an empty target pattern is not evidence of extinction. In a target-only design (Regime A), let $\mathcal{K} = 2^{D_0} \setminus \{\emptyset\}$ and $N_0$ denote the zero-target pool. In a viability-resolved design (Regime B), include a further viable-descendant channel, and classify a zero-target but viable founder as an additional member of $\mathcal{K}$. All biologically positive target channels are defined to require a viable target at the horizon, so a true positive target entails a positive viability channel. Historical attainment may instead need separate categories. In Regime B $N_0 = \dagger$ only under validated viability ascertainment. These restrictions are part of the estimand.

##### *Redirection is a coupling problem*

Let $a, b$ be arm marginal laws over finite categories $\mathcal{O} = \mathcal{K} \cup \{N_0\}$. A coupling $\pi$ is a nonnegative matrix with row sums $a$, column sums $b$. The ordinary minimum probability of any category change is $\text{TV}(a, b) = \frac{1}{2} \sum_o |a_o - b_o|$: keep $\min(a_o, b_o)$ on each diagonal and transport residual mass. We are often interested specifically in switching between members of $\mathcal{K}$, excluding recruitment from and attrition into $N_0$. In the unrestricted case put $I = \sum_{v \in \mathcal{K}} (b_v - a_v)_+$. At least $(I - a_{N_0})_+$ of founders must switch within $\mathcal{K}$. Deficits in $\mathcal{K}$ can be supplied by at most $a_{N_0}$ non-$\mathcal{K}$ mass; the remainder comes from other classified categories. This lower bound is attainable by allocating rescue to deficits first, keeping as much diagonal mass as possible and filling remaining demand with surplus sources. If rescue is ruled out, feasibility requires $a_{N_0} \leq b_{N_0}$ and minimum switching is $I$. A positive marginal shift among survivors alone does not imply any such minimum, because the original-founder denominator has been lost.

##### *A constrained quotient theorem*

The following theorem makes the connection between structural histories and founder-pattern marginals precise. Let $\mathcal{W}_e$ be the allowed full founder realization space in arm $e$, and $f_e : \mathcal{W}_e \to \mathcal{O}$ the category map. Let $\mathcal{G} \subseteq \mathcal{W}_0 \times \mathcal{W}_1$ be a declared compatibility relation; a pair belongs to it only if a specified biological constraint permits the two potential outcomes of a common starting founder. It need not be determined by the observed data. Let $c(w_0, w_1) \geq 0$ be a cost, zero for pairs involving $N_0$ when measuring within-$\mathcal{K}$ switching. Two separate costs are of interest: pattern switching $\mathbf{1}_{f_0(w_0) \neq f_1(w_1)}$ when both categories lie in $\mathcal{K}$, and structural-history switching $\mathbf{1}_{M_0 \neq M_1}$ on the same domain. They are not equivalent; a single chromosome history can yield different stochastic descendant patterns. Costs for actual chromosomal operations could instead be defined on derivative graphs with a declared resolution.

Define the endpoint support $E$ and cost $\bar{c}$ by

$$\bar{c}(u, v) = \inf\{c(w_0, w_1) : (w_0, w_1) \in \mathcal{G},\ f_0(w_0) = u,\ f_1(w_1) = v\},$$

with $\inf \emptyset = +\infty$, $E = \{(u, v) : \bar{c}(u, v) < \infty\}$. For the binary costs considered here any nonempty category pair has an attained infimum. Let $\Pi_E(a, b)$ be couplings restricted to $E$.

Theorem 5 (decompounded quotient redirection). Assume category marginals are identified in both arms (for example by Theorem 4 with joint pattern recovery, or by direct founder-resolved measurement). If the target is biological rather than a detected pattern, require complete detection or separately identified true category marginals. Suppose the only constraints on the unknown full founder marginal laws are their allowed spaces and their observed category masses, and the only cross-arm constraint is membership in $\mathcal{G}$. Then:

1. A compatible joint law exists if and only if $b(S) \leq a(E^{-1}(S))$ for every subset $S \subseteq \mathcal{O}$.
2. The sharp infimum of the latent expected cost equals $\min_{\pi \in \Pi_E(a,b)} \sum_{(u,v) \in E} \bar{c}(u, v) \pi_{uv}$. For binary costs it is attained.
3. If $\mathcal{K} \times \mathcal{K} \subseteq E$, all $\mathcal{K} \to N_0$ and $N_0 \to N_0$ are permitted at zero cost, and zero-cost recruitment $N_0 \to v$ is permitted exactly for $v \in \mathcal{K}_{\text{resc}}$, assume each within-$\mathcal{K}$ off-diagonal cost is one. Let $\mathcal{K}_{\text{pers}} = \{v : \bar{c}(v, v) = 0\}$, with diagonal cost one otherwise. Define $d_v = (b_v - a_v)_+$ for $v \in \mathcal{K}_{\text{pers}}$ and $d_v = b_v$ otherwise. Put $I_R = \sum_{v \in \mathcal{K}_{\text{resc}}} d_v$ and $I_U = \sum_{v \notin \mathcal{K}_{\text{resc}},\ v \in \mathcal{K}} d_v$. Feasibility is $b(\mathcal{K} \setminus \mathcal{K}_{\text{resc}}) \leq a(\mathcal{K})$ and the minimum cost is

$$W_E(a, b) = I_U + (I_R - a_{N_0})_+.$$

*Proof.* The first statement is the finite bipartite flow feasibility theorem [49]. Connect a source to row $u$ with capacity $a_u$, allowed row–column edges with capacity one, and column $v$ to sink with capacity $b_v$. A cut obstructs unit flow exactly when a set of target columns requires more mass than its compatible rows contain. Thus the stated inequalities are necessary and sufficient by max-flow/min-cut.

For the second statement, any admissible latent joint law pushes forward to a category coupling. Its integral of $c$ is at least that coupling’s quotient cost. Conversely choose one minimizing compatible latent pair for each positive category-pair mass in a feasible transport matrix and place that mass on the chosen pair. The resulting latent laws have the required observed marginals and satisfy $\mathcal{G}$. For nonattained finite infima choose pairs within $\epsilon$ and let $\epsilon$ decrease. No extra constraints on latent marginal weights may be imposed silently: if a particular latent mass is independently known, the lifted problem must retain that constraint rather than discard it. The reduction is exact for the stated model class.

For the third statement, the necessary and sufficient feasibility condition follows because the outside row can reach only the outside column and the rescuable columns, whereas every classified row can reach every column. In each classified column reserve as much zero-cost diagonal mass as possible. The residual classified demand is $d_v$. At least $I_U$ of that demand is unrescuable; at most $a_{N_0}$ of $I_R$ can be supplied by the outside row. This proves the lower bound.

For attainment, choose outside-to-classified mass $r$ in the feasible interval $[(a_{N_0} - b_{N_0})_+, \min(a_{N_0}, b(\mathcal{K}_{\text{resc}}))]$, with $r \geq \min(a_{N_0}, I_R)$; such a choice exists since $I_R \leq b(\mathcal{K}_{\text{resc}})$ and feasibility holds. Allocate the first $\min(a_{N_0}, I_R)$ units to rescuable deficits. Any remaining required recruitment goes to rescuable columns by replacing reserved zero-cost diagonals; the remaining outside supply goes to the outside column. The resulting classified row residuals and column residuals have equal mass. They can be coupled freely on the complete classified block and to the outside column. Their only paid demand is $I_U + (I_R - a_{N_0})_+$: no remaining demand at a classified column with reserved diagonal mass can be met by its own residual row at zero cost, because that row or column was exhausted by the diagonal and recruitment allocation. This attains the bound. $\square$

For structural-history costs, the off-diagonal-one assumption needs independent justification. Distinct phenotype labels alone do not establish distinct structural histories. Without this assumption the general quotient optimization in statement 2 still applies.

###### *Recruitment and attrition must be reported separately*

For any compatible coupling put $R(\pi) = \sum_{v\in\mathcal{K}} \pi_{N_0 v}$, $A(\pi) = \sum_{u\in\mathcal{K}} \pi_{uN_0}$. Then $A - R = b_{N_0} - a_{N_0}$. Under the complete-block structured-rescue assumptions of Theorem 5,

$$R \in [(a_{N_0} - b_{N_0})_+, \min(a_{N_0}, b(\mathcal{K}_{\text{resc}}))],$$

$$A \in [(b_{N_0} - a_{N_0})_+, \min(b_{N_0}, a(\mathcal{K}) - b(\mathcal{K} \setminus \mathcal{K}_{\text{resc}}))].$$

Indeed $\pi_{N_0N_0} = a_{N_0} - R \in [0, b_{N_0}]$ and recruitment cannot exceed rescuable demand. Every admissible $R$ can be distributed over those columns, and the classified rows can satisfy all remaining demands. Adding the net difference gives the second interval. Report within-class switching, recruitment and attrition, not one scalar called redirection. In Regime A recruitment from the zero-target pool is not biological rescue from death.

###### *Counterexamples that delimit the theorem*

If $a = b = (1/2, 1/2)$ and the only zero-cost allowed edge is $1 \to 2$, while $1 \to 1$ and $2 \to 2$ cost one and $2 \to 1$ is forbidden, the unique feasible coupling has cost one. A single-subset deficiency calculated using zero-cost edges is only $1/2$. Hence a sparse compatibility graph requires the full min-cost flow, not a universal scalar Hall deficiency formula. If two latent histories $m_1, m_2$ have the same category and both are allowed in each arm, equal observed category mass can be explained with zero switching or complete latent replacement. If the two admissible sets are disjoint, equal category mass can force complete replacement. That stronger conclusion requires the admissibility sets to be independently established. Finally, different positive outcome patterns can arise from the same structural history; a phenotype switch does not prove a chromosome-history switch.

The theorem concerns a population-level coupling bound. To interpret it causally requires a common eligible founder population, well-defined interventions with consistency, exchangeability from randomization or a justified alternative, a specified policy and no interference at the assumed replication level. Two arms in different cell lines do not meet this criterion for an operation-specific counterfactual. A coupling does not reconstruct individual pairings, nor does pairwise compatibility guarantee consistency across three or more interventions. Population identification does not ensure finite-sample regularity; a confidence region for marginal laws should be projected through the constrained optimization, rather than applying a Wald interval at a kink or a feasibility boundary.

##### 5.6 | Latent competence and challenge design

Suppose a finite-state Markov architecture with row-stochastic $K$ emits $y$ through a deterministic map $\varphi$. Put $M_y = KI_{\varphi^{-1}(y)}$, where $I$ is a diagonal projector. A baseline observation word has probability $e_{x_0}^{\top} M_{y_1} \cdots M_{y_t} \mathbf{1}$. Two such systems of sizes $n_1, n_2$ agree for every finite word if they agree for all words of length at most $n_1 + n_2 - 1$. For the proof form block-diagonal word operators and a signed initial row. The span of products of length at most $k$ applied to the common terminal vector starts at dimension at most one and stabilizes by $n_1 + n_2 - 1$; if it stops increasing it is invariant under all operators. A signed initial row annihilating the spanning vectors then annihilates every product. This is the standard finite-dimensional automata-equivalence argument [50]; no smaller general bound is claimed here.

A simple four-state example makes the biological implication exact. Label states 2 and 3 with the same observable symbol, state 1 with another, and loss with its own symbol. Let

$$K = \begin{pmatrix} 0 & 1 & 0 & 0 \\ 1/4 & 1/4 & 1/4 & 1/4 \\ 0 & 1/2 & 1/2 & 0 \\ 0 & 0 & 0 & 1 \end{pmatrix}, \quad S_p = \begin{pmatrix} 1 & 0 & 0 & 0 \\ 0 & 1-p & p & 0 \\ 0 & 0 & 1 & 0 \\ 0 & 0 & 0 & 1 \end{pmatrix}.$$

For $0 \le p \le 1/2$, $K_p = S_p^{-1} K S_p$ is nonnegative and row-stochastic (direct multiplication). Since $S_p$ commutes with the emission projectors, fixes the all-ones vector, and leaves the initial row for state 1 invariant, every baseline word law is identical. Yet $K_p(1, 3) = p$. A challenge applied after the first step, with a calibrated response exclusive to state 3, has probability ranging from zero to one-half. The challenge distinguishes latent architectures that cannot be distinguished by even unlimited baseline observations. This is a mathematical witness, not a demonstration that MECOM cells instantiate these matrices.

For a finite-horizon probe $T$ and injective baseline readout, invariant edges with known positive transition probabilities give a lower reachable set; removing invariant known-zero edges from a structural envelope gives an upper set. Under pass-or-cull with freely assignable positive slack, compatible kernels can attain the two sets if the fixed rows leave sufficient slack for every optional edge needed by the upper set. Without that row-feasibility condition the naive upper envelope may be unattainable. Absence of an observed edge in a finite sample is not a structural zero. If an exclusive probe has success probability $p_2 > 0$ under one model and zero under another, $N = \lceil \log(\beta) / \log(1 - p_2) \rceil$ independent founder lineages suffice for type II error at most $\beta$ with zero type I error under the exact model. With noisy readout or nonexclusive probe the appropriate likelihood-ratio test or Chernoff bound replaces this calculation. Full adaptive cost-optimal probe design is not resolved by this one-probe calculation.

##### 5.7 | A direct finite-cell bridge to cytogenomics

The preceding theorems concern statistical laws and compatible histories. A different observation problem occurs when an indexed expression dataset has no direct genotype for most cells. We require no branching model or iid assumption for the following finite-census result.

Proposition 6 (sharp targeted verification bounds). For a fixed state group with $n_+$ detected cells and $n_-$ undetected cells, let $v_+, v_-$ be numbers already verified as carriers in each stratum, and $w_+, w_-$ verified noncarriers. The unverified carrier counts can vary independently within their finite integer ranges. Conditional on at least one carrier, the detected fraction $q$ among all carriers is bounded by

$$q_{\min} = \frac{v_+}{v_+ + n_- - w_-}, \qquad q_{\max} = \frac{n_+ - w_+}{n_+ - w_+ + v_-},$$

when the displayed denominators are positive. Degenerate cases with zero denominators are evaluated directly on the feasible nonempty carrier counts. The bounds are attained by assigning the largest possible number of carriers to the unfavorable stratum, and no additional carriers to the favorable one. In the lower bound take all non-excluded negatives as carriers; in the upper take all non-excluded positives. Monotonicity of $x/(x + y)$ in $x$ and $y$ proves sharpness. Across independently constrained state groups the difference bounds are obtained by subtraction of opposing extremes. The attainable set can be discrete; the endpoint interval is its sharp hull, not a statement that every real number in it occurs.

If only minimum carrier fraction $L$ is known, then for observed detected proportion $p$ the continuous relaxation is

$$\max(0, (p + L - 1)/L) \leq q \leq \min(1, p/L).$$

Integer enumeration yields the exact finite-census bounds. For HSC-like detection $p_H$ and monocyte-like detection $p_M$, common minimum purity $L > 1 - p_H + p_M$ is sufficient for a strict positive relaxed gap. These are conditional identification bounds, not statistical intervals or measured carrier fractions.

The proposition also yields a verification design. To maximize the guaranteed positive gap, prioritize positive-detection primitive cells and negative-detection mature cells for positive junction confirmation. If $a$ and $b$ denote successful confirmed carriers in these two targeted strata, $n_{H,-} = u$ and $n_{M,+} = v$, then $q_H - q_M \geq a/(a + u) - v/(v + b)$, and a strict positive gap requires $ab > uv$. For a margin $\gamma$, enumerate the smallest $a + b$ satisfying the strict inequality for the desired gap. For false-positive budgets $e_H, e_M$ replace $a, b$ by $(a - e_H)_+, (b - e_M)_+$; these are worst-case guarantees only if the budgets are externally established. Successful positive confirmations are not the number of assays attempted. Supplementary section 22 separates error-budget guarantees from scenario-based attempt probabilities. A linked proxy such as chromosome-7 allelic loss is admissible only with a verified carrier-linkage error model. This proposition is a direct extension of the identification principle to a practical cytogenomic measurement question.

#### 5.8 | Empirical stress tests of the mathematical assumptions

We analyzed deposited lineage records in three distinct biological systems as an empirical stress test of the framework defined in Sections 12–18. They do not measure MECOM or validate the clinical mechanism. They test when the mathematical assumptions fail in actual lineage datasets.

##### *Observability depends on the endpoint*

Reconstruction of 868 indexed mouse B- and CD8 T-cell founders in six processed Cyton2 datasets [51] gave 16 experimental strata and 18 within-experiment pair contrasts. By 96 h, 617 founders had recorded division attainment, 250 recorded death before division and one unresolved first-event classification. Yet endpoint persistence was much less completely observed. Across 18 contrasts, the signs of the identified intervals for current persistence were determined in 18, 13, 9, 8 and 5 comparisons at 36, 48, 60, 72 and 96 h, respectively. For capped descendant yield $B_8$, the corresponding counts were 18, 11, 8, 7 and 1. These are finite-record identification statements, not confidence intervals. The appearance of further records does not guarantee identification of the *new later endpoint*.

A particularly revealing example occurs when a 36-h outcome is recomputed after imposing completeness at 60 h. The 3-U IL-2 arm retained 42 of 48 records and changed mean observed descendants from 1.083 to 1.024; the 10-U arm retained 29 of 61 and changed from 1.213 to 0.931. The ordering reverses under the future completeness filter (December 2013 experiment; reproduced from the original indexed temporal-selection table supplied with the analysis archive, not from the condensed Pachinko II supplement). The unrestricted early endpoint remains the same; the selected sample has changed. More expanded families also had more opportunities to experience tracking loss. This is not an estimate of a per-cell loss hazard.

In 922 deposited human healthy marrow founder records (Donada et al., 2026 [52]), 906 had reported 96-h colony sizes. Across the eight experiments, several within-experiment population contrasts showed opposing persistence and capped-yield directions under the recorded missingness bounds. Requiring all four third-generation times to be available by 96 h retained 405 of the 922 records, and shifted the mean sizes and division times toward rapidly proliferating lineages. Such an inclusion rule is valid for some generation-specific questions but not an outcome-neutral restriction for estimating unconditional founder behavior.

Founder-level reproductive attainment, persistence and descendant production are distinct outcomes measured in the source lineage data.

Lineage stress-test interpretation. Observation rules and incomplete lineage histories. Contrast reversals under an imposed selection rule concern the same early outcome, not a reconstructed later biological effect. Identified sets reflect compatible completions.

##### *Ancestry changes aggregate inference*

In the HCT116 cisplatin experiment of Chakrabarti et al. [53], cells were indexed at the last prechallenge frame (frame 97); 280 challenge founders were represented, of which 234 mapped to 49 original observed ancestors for pretreatment modeling. Frame 98 was a sensitivity boundary (284 founders). At the frame-98 boundary 126 disjoint sister pairs had zero-positive-pair count 62, mixed 32, and both-positive 32. Direct marginal persistence was 96/252=0.3810, whereas the independent zero-class estimate was $1 - \sqrt{62/126} = 0.2985$, a deficit of 8.24 percentage points. The comparison concerns represented lineage outcomes. Missing daughter records allowed a range of completions; the direction of the sister pooling error remained negative under those completions. Within 49 ancestral groups containing 238 mapped frame-98 founders, direct represented persistence was 39.50% versus 23.28% for the known-founder independence likelihood. These groups are not independent newly randomized cultures. The diagnostic isolates an assumption failure, not a clinical estimate. The source work already established sister-fate dependence; our added result is its quantitative implication for aggregate inference.

Pair and cluster pooling in the HCT116 lineage dataset evaluates the consequences of shared ancestry for aggregate inference.

##### *A state-sensitive reporter need not be a valid reference*

Using pretreatment measurements from the HCT116 archive with leave-original-root-out validation, a history-plus-p53 model predicted subsequent recorded division with AUROC 0.830, but recorded endpoint persistence with AUROC 0.510. The prediction result is descriptive within one experiment. It does not establish general predictability or lack of predictability of these outcomes. Common-held-out-fold analysis also showed positive residual joint-zero association among related cells relative to unrelated roots. Model misspecification and shared environments remain possible explanations.

An actual measured p53-Venus scalar provides a useful counterexample to treating a cellular reporter as a neutral founder reference. In the 234 mapped frame-97 cells with $F = 1$, the direct division probability was 0.5128 while applying the actual-founder reference integral using the p53 reporter yielded 0.4705. The reporter was higher among founders without recorded division. Marginal scaling of the signal to mean founder number cannot remove this outcome dependence. This analysis does not calibrate a physical bulk reference assay; it demonstrates why the conditional mean restriction must be tested. In the deliberately matched complete-observation pseudopool comparison, known-founder likelihood and reference estimator had essentially equivalent errors when both used the same design information. We therefore do not assert universal estimator superiority.

Lineage stress-test interpretation. Pretreatment prediction and measured-reporter diagnostic in HCT116. Original-root grouping is respected; the reporter is an example of reference mismatch, not an independently calibrated bulk measurement.

##### *A worked empirical transport bound: persistence and division after IL-2 exposure*

The two independent Cyton2 IL-2 filming experiments [51] provide measured joint founder outcomes. At 36 h from filming onset, persistence and recorded division attainment are resolved for the indexed records. Let $U$ mean persistent without recorded division, $D$ persistent with recorded division, and $N_0$ nonpersistent. We evaluate the unrestricted category-switch cost of Theorem 5 with zero-cost persistence, recruitment and attrition. No structural history switch is implied. Theorem 5 requires identified marginal laws; the empirical frequency laws of the indexed cohorts provide a direct finite-record application, without decompounding.

**Supplementary Table 17:** Founder persistence and division

| Experiment | IL-2 (U/mL) | U | D | Nonpersistent | Total |
|---|---:|---:|---:|---:|---:|
| December 2013 | 1 | 22 | 4 | 10 | 36 |
| | 3 | 36 | 8 | 4 | 48 |
| | 10 | 42 | 16 | 3 | 61 |
| January 2014 | 1 | 48 | 11 | 14 | 73 |
| | 3 | 34 | 8 | 0 | 42 |
| | 10 | 87 | 11 | 4 | 102 |

For a lower-dose frequency vector $a$ and higher-dose vector $b$, the exact minimum cost is $[(b_U - a_U)_+ + (b_D - a_D)_+ - a_{N_0}]_+$. We evaluate all three pairwise dose contrasts in both experiments and independently solve each transportation linear program.

**Supplementary Table 18:** Bounds on redirection of founder outcomes

| Dose comparison (U/mL) | December 2013 minimum | January 2014 minimum |
|---|---:|---:|
| 1 to 3 | 0% | 0% |
| 1 to 10 | 0% | 0.363% |
| 3 to 10 | 1.230% | 4.342% |

For December 2013, the 3-to-10 comparison requires at least $3/244$ of mass to move between persistent categories, even allowing the entire $4/48$ nonpersistent mass to supply the increased divided-category demand. In January 2014, the corresponding lower bound is $31/714$; the divided fraction decreases rather than increases. The six linear-programming solutions agree with the closed form. These bounds identify a feature of the empirical distributions, not the sign or magnitude of a population causal effect. Supplementary section 22 adds a conditional iid confidence-region projection; this does not establish a positive population lower bound.

A crucial design detail is that IL-2 was administered during 24 h of culture before the cells were prepared for filming (Cheon et al., Methods 5.3–5.4 [51]). The indexed population is therefore post-exposure, and potentially selected by the treatment itself. We cannot interpret a coupling of these frequencies as a counterfactual joint law of a common pretreatment founder population. This is a worked application of the transport optimization, not a causal demonstration of individual fate redirection. A prospective MECOM experiment would index founders before assignment, record both differentiation attainment and persistence, and use the same detection channel across arms. This would permit a biologically interpretable minimum switching bound, rather than comparisons of selectively observed surviving descendants.

#### 5.9 | What the mathematics establishes, and what remains open

The practical contribution is a sequence of decisions. Define the biological unit, endpoint and horizon. Determine whether structural history, founder probability or observed descendant abundance is the target. Choose a direct measurement if available; otherwise state the observation channel and identify the appropriate feasible set. Test independence and reference validity against lineage-resolved anchors. If joint founder categories are recovered, use the compatibility graph to bound, not assume, redirection. If the remaining uncertainty is structural genotype, target the cells that most efficiently resolve it.

Propositions 1–3 delimit generation and retention inference under explicit restricted models. Theorem 4 establishes a decompounding result with the two physically distinct references. Theorem 5 establishes the quotient reduction under its stated assumptions; the empirical application in section 19.4 illustrates the optimization without assuming causal exchangeability. Proposition 6 supplies the specific finite-cell verification bridge. The information-theory identities, branching and flow machinery are established mathematics; the application and synthesis are the contribution. We do not claim that the new theorem supersedes the independent structural, count-model and hidden-state modules. The proof of a general interleaved two-hit rank, general DCJ component factorization, refinement-invariant ambiguity summaries, sharper automata horizon bounds, feasibility-adjusted reachability for arbitrary row-coupled constraints, cross-tumor timing power and general adaptive probe optimality remain open. Full finite-sample confidence sets for noisy joint decompounding also remain an important extension. Classical neutral-trunk factorization depends on known mutation-clock assumptions and extinct sister clades; a common waiting-time law yields common observations under the stated post-founding model, but unrestricted equivalence of different pre-founding histories is not claimed.

Numerical checks of finite transport, feasibility and targeted verification complement the derivations; the empirical validity of assay conditions is a separate question.

#### 5.10 | Task-dependent genomic measurement

A panel that is informative for one genomic target need not identify a different target. This follows directly from the observation-fiber criterion below. The MECOM application concerns discrimination of structural alternatives, not a transfer of a calibrated chromatin-distance estimator.

Let a structural history be $m$, its realized derivative $g = f(m)$, its regulatory phenotype $z$ under context $c$, and its founder outcome $w$ under intervention $e$. A diagnostic design $D$ gives the observation kernel $K_D(y \mid g, c)$; its deterministic special case defines the structural observation fiber $\{g : K_D(g) = y\}$. The biological channel is $L(z, w \mid g, c, e)$ and need not be constant on that fiber. Conversely, a shared observed RNA phenotype may contain more than one diagnostic fiber. We do not equate these maps or assume independence of assays conditional on genotype. When the modalities are jointly observed on the same cell or clone, a joint kernel defines the compatible latent laws; unlinked marginals constrain separate populations.

For a target $\tau$, define $\mathcal{I}_D(\tau; P)$ as in Section 13.3. GIO asks whether a design distinguishes the clinically relevant alternatives: $\tau$ must be constant on every admissible observation fiber for exact identification. Under a prior on $g$, $I(\tau; Y_D)$ measures expected target information, but a prior-average criterion cannot guarantee worst-case discrimination. A design can instead minimize the largest residual target ambiguity at a fixed budget. Pachinko uses the same feasible-law principle for a different latent object, the founder history and outcome distribution. Finer structural observation alone does not identify the branching law; calibrated founder observations alone do not determine the derivative.

Proposition G1 (marker-partition projection). Let $L = \{B, G, R\}$ and let $P$ range over its five set partitions. Observation on $S \subseteq L$ is the restriction $P|_S = \{C \cap S : C \in P, C \cap S \neq \emptyset\}$. For each two-marker subset, the intact partition and the partition isolating the omitted marker have identical restrictions; the remaining three partitions give a split. Thus every two-marker panel has exactly two observation classes and misses one of the three isolated-marker abnormalities. Observation of all three markers distinguishes all five partitions. The pair-graph statement below was independently exhaustively checked for all 1,098 graphs on two through five markers (1, 4, 38 and 728 connected graphs respectively; only the complete graph identifies every partition for each marker count). Under a uniform illustrative prior on the five partitions, the information is $h_2(2/5) = 0.971$ bits for any two-marker panel and $\log_2 5 = 2.322$ bits for the full panel. These are exact idealized quantities, not optical or clinical accuracy.

More generally, suppose that pairwise same-block relations are observed jointly on a single configuration of $n$ identifiable markers, and let the chosen pairs form a graph $E$. Detecting any departure from the intact partition is possible for all nontrivial partitions if and only if $E$ is connected. If connected, every nontrivial partition has an edge crossing two blocks; if disconnected, a partition of connected components is indistinguishable from the intact state. Recovering the entire arbitrary partition requires every pair: for any omitted pair, the all-singleton partition and the partition joining just that pair agree on every retained comparison.

This establishes different design requirements for disease detection and structural discrimination. Joint comparisons are essential; comparisons from independent cells cannot generally be combined into a single-cell partition.

The clinical analysis is descriptive and separately ascertained. A realistic extension requires verified oriented derivative graphs, actual probe footprints and jointly calibrated optical observations, including copy number, allele assignment, dropout and spatial noise. It cannot be inferred from the ideal graph theorem. The full mathematical result is preserved without overstating its optical applicability.

#### 5.11 | Error-aware finite-census verification and practical feasibility

For the diagnostic AML328 source partition, there are 73 detected and 70 undetected HSC-like cells, and 16 detected and 198 undetected monocyte-like cells. With $a$ confirmed carriers from the detected HSC-like stratum and $b$ from the undetected monocyte-like stratum, the sharp lower gap is $a/(a + 70) - 16/(16 + b)$. The previously proposed 45/39 certificate is 0.100395 (10.040 percentage points). One false positive in either stratum lowers the certificate to 9.506 or 9.501 points, respectively. This is a near-boundary design, not a robust practical target.

Exhaustive integer enumeration gives minimum combined true confirmations of 67, 75 and 84 for strict gaps above 0, 5 and 10 points. For a strict 10-point target, 44/40 is one minimal allocation; 45/39 is another. With externally justified budgets of at most one, two or five false-positive calls in each stratum, minimal total positive calls increase to 86, 88 and 94 respectively (one corresponding allocation is 45/41, 46/42 or 49/45). A probabilistic false-positive estimate is not a deterministic error budget. If an error bound cannot be validated, the claimed deterministic guarantee does not follow.

The chance of reaching a particular certificate is a separate design calculation. For illustration only, suppose each attempted cell in the two strata independently yields a true positive confirmation with probabilities $p_H, p_M$; these combine actual carrier frequency, assay success and linkage validity, and are not assay sensitivity alone. For attempt counts $N_H, N_M$, the chance of achieving the 45/39 true-confirmation target is $\Pr[\mathrm{Bin}(N_H, p_H) \geq 45] \Pr[\mathrm{Bin}(N_M, p_M) \geq 39]$. Under equal probabilities 0.8, exhaustive search over the available strata yields 62 HSC-like and 55 monocyte-like attempts for at least 90% joint success (90.81%); under 0.9, 53 and 48 suffice (90.43%). At 0.6, even attempting all 73 and 198 yields only 43.67% joint success. These are explicit scenario calculations under independent Bernoulli sampling, not measured feasibility or power to detect a population effect. Fixed finite-population carrier counts would require a hypergeometric or assay-specific sampling model. If both unfavorable stratum counts increase by one under alternative labels while confirmation counts remain fixed, the 45/39 lower bound drops to 8.44 points; this is a deterministic count perturbation, not an executed MECOM-excluded classifier. Any new state partition must be re-enumerated.

The IL-2 transport results are exact for empirical frequency laws. To distinguish population uncertainty from this identification result, we projected a conservative simultaneous 95% confidence region (six Bonferroni-adjusted Clopper–Pearson marginal intervals, arm simplex constraints) through the cost function using linear programming. Under the illustrative assumption of independent multinomial founders within each arm, the 3-to-10 dose comparison has projected intervals of 0–32.65% (December) and 0–32.49% (January), containing zero. Thus the positive point costs 1.23% and 4.34% do not establish positive population lower bounds. The iid assumption is not independently established for the recorded lineages, and neither result identifies a pretreatment causal effect. The sharp bound and its finite-sample uncertainty are separate concepts.

Verification and transport interpretation. Prospective genotype confirmation and uncertainty in founder-outcome transport. (a) Sharp lower bound on the within-carrier detection gap under the original AML328 diagnostic partition: 73 detected and 70 undetected HSC-like cells, 16 detected and 198 undetected monocyte-like cells. Contours show boundaries of 0, 5 and 10 percentage points; the circle marks the hypothetical 45/39 allocation. (b) Chance of reaching the 45/39 target if all eligible cells are attempted under independent, equal per-cell true-confirmation probabilities; scenario, not measured assay power. (c) Exact empirical costs and conservative conditional iid confidence-region projections for the 3-to-10 U/mL IL-2 comparison in December 2013 (48 versus 61 indexed founders) and January 2014 (42 versus 102). Both projections contain zero. These lineage experiments are not MECOM experiments.

##### *Reference validity and compatibility specification*

A valid conditional mean reference is not tested by a constant ratio $E[Zs^Y]/E[s^Y]$ when exposure varies; even under a correct reference this equals a tilted mean of exposure times calibration. If exposure $H$ or actual founder count $F$ is recorded independently, use the residual $Z - cH$ or $Z - cF$ and test moments against prespecified functions of exposure/count and observed outcome, including outcome-stratified residual summaries and held-out culture/root-level uncertainty. Do not treat a nonsignificant test as validation. If the reference variable is latent, these data alone cannot verify the conditional restriction: use known-exposure/known-founder calibration or external controls. Reference failure in the measured HCT116 reporter remains the empirical negative control; no new reference dataset is claimed.

Compatibility edges and costs in the transport analysis must be specified from independent biological constraints. A sparse edge specification is a hypothesis, not an inference from marginal frequencies; deleting edges can make a coupling infeasible or increase its minimum cost. Confidence regions for the marginals should be projected through the optimization, and multiple defensible edge/cost specifications compared separately. The present IL-2 example uses the complete category-level support and declared switching cost; a MECOM-specific graph requires direct genotype-linked fate measurements. No empirical MECOM switching cost is claimed.

#### 5.12 | Sensitivity of inference to response, state partition and verification

##### *Directional response versus amplitude*

The original 101-gene common-universe, four-model equal-weight raw means are +0.581 (54 released) and −0.136 (47 maintained), $T = +0.717$ [0.48, 0.97] under gene-resampling and conditional label permutation $P < 5 \times 10^{-6}$. T is invariant to a common additive shift. $D = +0.445$ is the sum of raw means and is sensitive to a common shift; its expectation with arbitrary labels is +0.494. The original older aligned contrast differs numerically because of normalization and eligibility. The per-model T values are +0.487, +0.859, +0.758 and +0.764. These are four fixed model contexts, not a random population of patients. The robust claim is directional transfer, not amplitude superiority. The 29/101 historical cross-normalization subset, 35-gene simple sign-rule subset and 21-gene stricter candidate core are not interchangeable.

##### *Relabeling without MECOM or M173*

Tenfold cross-validation of kNN(k=15) and nearest-centroid on 30 components after feature exclusion recovered 1,648/2,152 and 1,467/2,152 labels overall. HSC-like recall was 342/600 and 448/600; monocyte-like recall 323/326 and 296/326. At diagnosis the deposited 73/70 primitive-positive/negative and 16/198 mature-positive/negative strata become 65/70 and 20/228 (kNN) or 104/114 and 16/206 (centroid). Corresponding raw gaps 43.6, 40.1 and 40.5 points; min verifications for >0/>5/>10 points 67/75/84, 75/84/94 and 86/97/110. The 45/39 allocation certificates are 10.04, 5.23 and −0.79 points. Among 2,000 classifier-vote-sampled labelings the 2.5%, median and 97.5% gaps are 34.9/40.8/46.5; min ten-point confirmations 78/88/98; fixed allocation certificates 3.24/8.15/13.51, with only 27% above ten. The classifier reproduces source labels, not genotype.

##### *Positive-only verification*

The exact sharp lower bound uses verified positives only and is unaffected by false negatives that remain unresolved. False positives require an explicit externally validated error budget. Success probability scenarios under independent Bernoulli attempts are not assay validation. New candidate SNP coverage is not accepted as genotype confirmation; the full seven-locus reference pattern is absent from the population reference. The appropriate follow-up is independent patient-specific junction/phase linkage with a fixed state classifier and a separate error budget.

##### *Current measurement and genotype results*

The original count matrices, recovered pileup, phase reference, healthy pseudobulk inputs, MutaSeq and CloneTracer returned tables and fixed signed M173 list are stored as canonical data, not old manuscript packages. Every analysis keeps its own observation unit and exact denominator. The reanalysis is designed to recompute mutation and chromosome analyses, external rarefaction, verification-selection decomposition and regulatory projection. AML328 and regulatory results were replayed from flattened inputs; external cohort results retain the prior successful replays, because the latest full replay exceeded its execution window. The current AML328 healthy-reference score has 27,899 features; the two arms contain 71/97 or 61/84 after chromosome filtering. The donor medians do not estimate within-donor cell variance. The maintained arm near-zero matched difference is not an equivalence test and cannot establish memory.

**a Partner-locus inventory in Wei et al. (2026)**

330 cases • 101 OGM • 229 karyotype/FISH only

| Chr / arm | Reported band / candidate | | All / OGM |
| --- | --- | --- | --- |
| **1** | p22 | — | 1 / 0 |
| | q42.3 | IRF2BP2 | 1 / 1 |
| **2** | p16.1 | BCL11A | 1 / 1 |
| | p21 | THADA | 12 / 4 |
| | q21 | — | 1 / 0 |
| | q22.3 | ARHGAP15 | 1 / 1 |
| **3** | p13 | — | 2 / 0 |
| | p23-p25 | — | 15 / 0 |
| | p24.3 | SATB1 | 5 / 5 |
| | p26.1 | GRM7 | 2 / 2 |
| | q12 | — | 1 / 0 |
| | q21.3 | GATA2 | 156 / 37 |
| | q24 | CPB1 | 2 / 1 |
| | q25.1 | MBNL1 | 3 / 3 |
| | q25.2 | P2RY1 | 1 / 1 |
| | q25.33 | IL12A-AS1 | 2 / 2 |
| | q26.31 | FNDC3B | 1 / 1 |
| | q26.33 | FXR1 | 1 / 1 |
| | q27.2 | TRA2B | 2 / 1 |
| | q29 | TMEM207 | 1 / 1 |
| **4** | p14 | — | 1 / 0 |
| | q21.22 | HNRNPD | 2 / 1 |
| | q32.1 | RAPGEF2 | 1 / 1 |

| Chr / arm | Reported band / candidate | | All / OGM |
| --- | --- | --- | --- |
| **5** | q13.1 | PIK3R1 | 1 / 1 |
| | q13.3 | F2R | 1 / 1 |
| | q33 | G3BP1 | 1 / 0 |
| **6** | p25.2 | TUBB2A | 1 / 1 |
| | q23.2 | MYB | 2 / 2 |
| | q25.3 | ARID1B | 6 / 3 |
| **7** | q21.2 | CDK6 | 5 / 5 |
| **8** | q23.1 | ANGPT1 | 2 / 2 |
| | q24.2 | MYC | 15 / 5 |
| **10** | q22 | — | 1 / 0 |
| **11** | q23 | — | 2 / 0 |
| **12** | p13 | ETV6 | 21 / 5 |
| | q21 | — | 1 / 0 |
| | q22 | — | 1 / 0 |
| **13** | q12 | — | 1 / 0 |
| | q14.13 | GTF2F2 | 1 / 1 |
| | q31.3 | LINC0037 | 1 / 1 |
| **17** | q22 | MSI2 | 6 / 1 |
| | q25 | — | 1 / 0 |
| **21** | q11.2 | NRIP1 | 3 / 3 |
| | q22 | RUNX1 | 32 / 6 |

10 additional cases had no assigned partner. Bands are categorical; glyphs are not scaled ideograms.

Candidate gene names reflect reported breakpoint proximity, not demonstrated functional fusion.

Source: Wei et al., Haematologica 2026, Table 1 (doi:10.3324/haematol.2026.301338).

Supplementary Fig. 6. Contemporary clinical partner-locus inventory. Published aggregate counts for the 330-case clinicopathologic study and its 101-case optical-mapping subset [10]. Gene and band labels reflect the source assignments, not experimentally established regulatory activity. The two columns are nested, not independent cohorts.

### References


1. Gröschel S, Sanders MA, Hoogenboezem R, et al. A single oncogenic enhancer rearrangement causes concomitant EVI1 and GATA2 deregulation in leukemia. Cell 2014;157:369-81. doi:10.1016/j.cell.2014.02.019.
2. Yamazaki H, Suzuki M, Otsuki A, et al. A remote GATA2 hematopoietic enhancer drives leukemogenesis in inv(3)(q21;q26) by activating EVI1 expression. Cancer Cell. 2014;25:415–427. doi:10.1016/j.ccr.2014.02.008.
3. Khoury JD, Solary E, Abla O, et al. The 5th edition of the World Health Organization Classification of Haematolymphoid Tumours: myeloid and histiocytic/dendritic neoplasms. Leukemia 2022;36:1703-19. doi:10.1038/s41375-022-01613-1.
4. Arber DA, Orazi A, Hasserjian RP, et al. International Consensus Classification of myeloid neoplasms and acute leukemias. Blood 2022;140:1200-28. doi:10.1182/blood.2022015850.
5. Döhner H, Wei AH, Appelbaum FR, et al. Diagnosis and management of AML in adults: 2022 recommendations from an international expert panel on behalf of the ELN. Blood. 2022;140:1345–1377. doi:10.1182/blood.2022016867.
6. Bruford EA, et al. HUGO Gene Nomenclature Committee (HGNC) recommendations for the designation of gene fusions. Leukemia. 2021;35:3040–3043. doi:10.1038/s41375-021-01436-6.
7. ISCN 2024: Summary of revisions and new nomenclature. Cytogenet Genome Res. 2025;165:1–8. PMID:40159394. https://pubmed.ncbi.nlm.nih.gov/40159394/.
8. Wang JC, Oo E, Enriquez E, Livingston N. Structural complexity and mechanistic diversity of MECOM rearrangements in myeloid neoplasms. Pathology. 2026;58:697–706. doi:10.1016/j.pathol.2026.06.004.
9. Salcedo-Porras N, AlBulushi F, Parlow JNC, et al. Optical genome mapping refines diagnosis of high-grade myeloid neoplasms through detection of MECOM rearrangements cryptic to conventional karyotype. Am J Clin Pathol 2026;166:aqag087. doi:10.1093/ajcp/aqag087.
10. Wei Q, Jen WY, Medeiros LJ, et al. Highly diverse MECOM rearrangements uncovered by optical genome mapping and the clinicopathologic features of MECOM-rearranged myeloid neoplasms. Haematologica. Published online 24 September 2026. doi:10.3324/haematol.2026.301338.
11. Ottema S, Mulet-Lazaro R, Beverloo HB, et al. Atypical 3q26/MECOM rearrangements genocopy inv(3)/t(3;3) in acute myeloid leukemia. Blood 2020;136:224-34. doi:10.1182/blood.2019003701.
12. Ottema S, Mulet-Lazaro R, Erpelinck-Verschueren C, et al. The leukemic oncogene EVI1 hijacks a MYC super-enhancer by CTCF-facilitated loops. Nat Commun. 2021;12:5679. doi:10.1038/s41467-021-25862-3.
13. Smeenk L, et al. Selective requirement of MYB for oncogenic hyperactivation of a translocated enhancer in leukemia. Cancer Discov. 2021;11:2868–2883. doi:10.1158/2159-8290.CD-20-1793.
14. Wang S. Pachinko: Inferring founder-level outcomes of biological interventions from aggregate counts. arXiv:2611.39213 (2026). https://arxiv.org/abs/2611.39213.
15. Tang Z, Tang G, Hu S, et al. Data on MECOM rearrangement-driven chromosomal aberrations in myeloid malignancies. Data Brief. 2019;24:104025. doi:10.1016/j.dib.2019.104025.
16. Subramanian S, et al. Genome-wide transcription factor–binding maps reveal cell-specific changes in the regulatory architecture of human HSPCs. Blood. 2023;142(17):1448–1462. doi:10.1182/blood.2023021120. GEO: GSE231485.
17. Gothe HJ, et al. Spatial chromosome folding and active transcription drive DNA fragility and formation of oncogenic MLL translocations. Mol Cell. 2019;75(2):267–283.e12. doi:10.1016/j.molcel.2019.05.015. GEO: GSE121740.
18. Mitelman Database of Chromosome Aberrations and Gene Fusions in Cancer. https://mitelmandatabase.isb-cgc.org/.
19. The MEASURE Genome Atlas: acute myeloid leukemia at diagnosis and complete remission. Blood 2025;146(Suppl 1):455. https://ashpublications.org/blood/article/146/Supplement%201/455/555657/The-MEASURE-Genome-Atlas-Acute-Myeloid-Leukemia-at.
20. Nakamura M, et al. Modelling and drug targeting of a myeloid neoplasm with atypical 3q26/MECOM rearrangement using patient-specific iPSCs. Br J Haematol. 2024;205:1430–1443. doi:10.1111/bjh.19720.
21. Peeters P, et al. Fusion of ETV6 to MDS1/EVI1 as a result of t(3;12)(q26;p13) in myeloproliferative disorders. Cancer Res. 1997. PMID:9044825.
22. Mitani K, Ogawa S, Tanaka T, et al. Generation of the AML1-EVI-1 fusion gene in the t(3;21)(q26;q22) causes blastic crisis in chronic myelocytic leukemia. EMBO J. 1994;13:504–510. doi:10.1002/j.1460-2075.1994.tb06288.x.
23. Yamamoto K, Yakushijin K, Ichikawa H, et al. Coexpression of ETV6/MDS1/EVI1 and ETV6/EVI1 fusion transcripts in acute myeloid leukemia with t(3;12)(q26.2;p13) and thrombocytosis. 2019. PMID:30526151.
24. Grasedieck S, Cabantog A, MacPhee L, et al. The retinoic acid receptor co-factor NRIP1 is uniquely upregulated and represents a therapeutic target in acute myeloid leukemia with chromosome 3q rearrangements. Haematologica. 2022;107:1758–1772. doi:10.3324/haematol.2020.276048.
25. Voss et al. Clinical experience of using integrated whole genome and transcriptome sequencing as a framework for pediatric and adolescent acute myeloid leukemia diagnosis and risk assessment. Leukemia. 2025. doi:10.1038/s41375-025-02774-5.
26. Sollier E, Riedel A, Toprak UH, et al. Enhancer hijacking discovery in acute myeloid leukemia by Pyjacker identifies MNX1 activation via deletion 7q. Blood Cancer Discov. 2025;6:343–363. doi:10.1158/2643-3230.BCD-24-0278.
27. Jin Y, Xu ZJ, Lv CR, et al. A rare cytogenetically cryptic MECOM rearrangement in a patient with myelodysplastic neoplasm and SF3B1 mutation identified by RNA sequencing: a case report. Front Oncol. 2026;16:1742267. doi:10.3389/fonc.2026.1742267.
28. Trubia M, et al. Characterization of a recurrent translocation t(2;3)(p15-22;q26) occurring in acute myeloid leukaemia. Leukemia. 2006. PMID:16619048.
29. De Weer A, et al. EVI1 overexpression in t(3;17) positive myeloid malignancies results from juxtaposition of EVI1 to the MSI2 locus at 17q22. Haematologica. 2008. PMID:18815193.
30. Yu K, Dillon LW, Tettero JM, et al. Genomics of acute myeloid leukemia at diagnosis and remission. Nat Commun. 2026;17:12237.

doi:10.1038/s41467-026-79144-x.

31. Tang Z, Tang G, Hu S, et al. Deciphering the complexities of MECOM rearrangement-driven chromosomal aberrations. Cancer Genet. 2019;233–234:21–31. doi:10.1016/j.cancergen.2019.03.002.
32. Gao J, Gurbuxani S, Zak T, et al. Comparison of myeloid neoplasms with nonclassic 3q26.2/MECOM versus classic inv(3)/t(3;3) rearrangements reveals diverse clinicopathologic features, genetic profiles, and molecular mechanisms of MECOM activation. Genes Chromosomes Cancer. 2022;61:71–80. doi:10.1002/gcc.23004.
33. Eckfeld C, Stengel A, Huber S, et al. Subclonal MECOM rearrangements in myeloid neoplasms: enriched for TP53 mutations and adverse outcome. Leukemia. 2026;40:2067–2070. doi:10.1038/s41375-026-03057-3.
34. National Center for Biotechnology Information. MECOM MDS1 and EVI1 complex locus (Homo sapiens). Gene ID 2122; GRCh38.p14, NC_000003.12. https://www.ncbi.nlm.nih.gov/gene/2122. Accessed 8 December 2026.
35. Pastoors D, Havermans M, Mulet-Lazaro R, et al. MECOM is a master repressor of myeloid differentiation through dose control of CEBPA in acute myeloid leukemia. Blood. 2025;146:3098–3105. doi:10.1182/blood.2025028914.
36. Fleming TJ, et al. CEBPA repression by MECOM blocks differentiation to drive aggressive leukemias. Blood. 2025;146:3019–3035. doi:10.1182/blood.2025028954.
37. Pastoors D, et al. Oncogene EVI1 drives acute myeloid leukemia via a targetable interaction with CTBP2. Sci Adv. 2024;10:eadk9076. doi:10.1126/sciadv.adk9076.
38. Tanaka A, et al. Aberrant EVI1 splicing contributes to EVI1-rearranged leukemia. Blood. 2022;140:875–888. doi:10.1182/blood.2021015325.
39. Westover T, Walsh MP, Abdelhamed S, et al. Genomic landscape and clonal architecture in pediatric myeloid neoplasms with chromosome 7 deletions. Blood Neoplasia 2025;2:100093.
40. Eisfeld AK, Kohlschmidt J, Schwind S, et al. Mutational landscape and gene-expression patterns in adult acute myeloid leukemias with monosomy 7 as a sole abnormality. Cancer Res 2017;77:207-18.
41. Jotte MRM, Stoddart A, Martinez TC, et al. Multiplex gene editing models of del(7q) reveal combined CUX1 and EZH2 loss drives clonal expansion and drug resistance. Blood Neoplasia. 2025;2(2):100083. doi:10.1016/j.bneo.2025.100083.
42. Eldfors S, Saad J, Ikonen N, et al. Monosomy 7/del(7q) cause sensitivity to inhibitors of nicotinamide phosphoribosyltransferase in acute myeloid leukemia. Blood Adv. 2024;8(7):1621–1633. doi:10.1182/bloodadvances.2023010435.
43. van Galen P, Hovestadt V, Wadsworth MH II, et al. Single-Cell RNA-Seq Reveals AML Hierarchies Relevant to Disease Progression and Immunity. Cell. 2019;176:1265–1281.e24. doi:10.1016/j.cell.2019.01.031.
44. Beneyto-Calabuig et al. Clonally resolved single-cell multi-omics identifies routes of cellular differentiation in acute myeloid leukemia. Cell Stem Cell (2023). doi:10.1016/j.stem.2023.04.001.
45. Velten et al. Identification of leukemic and pre-leukemic stem cells by clonal tracking from single-cell transcriptomics. Nature Communications (2021). doi:10.1038/s41467-021-21650-1.
46. Schiebinger G et al. Optimal-Transport Analysis of Single-Cell Gene Expression Identifies Developmental Trajectories in Reprogramming. Cell 176, 928–943 (2019). doi:10.1016/j.cell.2019.01.006.
47. Athreya KB, Ney PE. Branching Processes. Springer (1972).
48. Leppä A-M, Grimes K, Jeong H, et al. Single-cell multiomics analysis reveals dynamic clonal evolution and targetable phenotypes in acute myeloid leukemia with complex karyotype. Nature Genetics (2024). doi:10.1038/s41588-024-01999-x. PMID:39587361.
49. Strassen V. The existence of probability measures with given marginals. Ann Math Statist 36, 423–439 (1965).
50. Tzeng WG. A polynomial-time algorithm for the equivalence of probabilistic automata. SIAM J Comput 21, 216–227 (1992).
51. Cheon H et al. Cyton2 lineage data and model. Front Bioinform (2021). doi:10.3389/fbinf.2021.723337. Deposited code/data: hodgkinlab/cyton2-paper.
52. Donada A et al. Clonal memory of cell division in humans diverges between healthy haematopoiesis and acute myeloid leukaemia. Nat Commun (2026). doi:10.1038/s41467-026-75250-y; Zenodo 19706438.
53. Chakrabarti S et al. Hidden heterogeneity and circadian-controlled cell fate inferred from single cell lineages. Nat Commun (2018). doi:10.1038/s41467-018-07788-5.
54. Lugthart S, Gröschel S, Beverloo HB, et al. Clinical, molecular, and prognostic significance of WHO type inv(3)(q21q26.2)/t(3;3)(q21;q26.2) and various other 3q abnormalities in acute myeloid leukemia. J Clin Oncol 2010;28:3890-8. doi:10.1200/JCO.2010.29.2771.
55. Richard-Carpentier G, Rausch CR, Sasaki K, et al. Characteristics and clinical outcomes of patients with acute myeloid leukemia with inv(3)(q21q26.2) or t(3;3)(q21;q26.2). Haematologica. 2023;108:2331–2342. doi:10.3324/haematol.2022.282030.
56. Sinanidis I, Tsakiroglou P, Dubner B, et al. Serine auxotrophy is a targetable vulnerability driven by PSAT1 suppression in AML. Leukemia. Published online 23 October 2026. doi:10.1038/s41375-026-03176-x.
57. Kingman JFC. Poisson Processes. Oxford University Press (1993).
58. Obeng EA, Chappell RJ, Seiler M, et al. Physiologic expression of Sf3b1(K700E) causes impaired erythropoiesis, aberrant splicing, and sensitivity to therapeutic spliceosome modulation. Cancer Cell 2016;30:404–417. doi:10.1016/j.ccell.2016.08.006.
59. Cancer Genome Atlas Research Network. Genomic and epigenomic landscapes of adult de novo acute myeloid leukemia. N Engl J Med. 2013;368:2059–2074. doi:10.1056/NEJMoa1301689.
